# Pathogenic germline variants in 10,389 cancers: 2026 update

**DOI:** 10.64898/2026.12.18.26370888

**Authors:** Kuan-lin Huang

**Author notes:** Corresponding author: Kuan-lin Huang, Ph.D., Departments of Genetics and Genomic Sciences & Artificial Intelligence and Human Health, Icahn School of Medicine at Mount Sinai, New York, NY 10029, USA.

## Abstract

The 2018 TCGA PanCanAtlas study reported pathogenic or likely pathogenic (P/LP) germline variants in 8% of 10,389 adults with cancer. We reanalyzed the same variant calls with current ACMG/AMP guidelines using fastVEP, 89 dominant cancer-predisposition genes alongside 54 recessive genes, and gnomAD v4.1 as a population reference. Of its 853 P/LP calls, 77% remain P/LP, but only 56% are dominant predisposition alleles; most others are carrier states for recessive conditions. Conversely, 38% of today’s dominant ACMG P/LP carrier alleles were not in the 2018 table. Overall, 6.8% of patients carry a dominant P/LP allele against 4.2% expected in an ancestry-proportion-matched population, with the excess concentrated in 17 genes and 19 gene-cancer pairs, including *RAD51D* in ovarian cancer and *CDKN2A* in melanoma, which had no significant association in 2018. Tumor loss of heterozygosity (LOH) is enriched for P/LP alleles of dominant genes and, among recessive genes, only for the *NBN* founder allele c.657_661del. The pattern of LOH depends on tissue type: for *CHEK2* it is concentrated in breast cancer, in both TCGA and 17,152 MSK-IMPACT patients. *BRCA1/2*-pathway carrier tumors are homologous recombination deficient -by score and mutational signature -when LOH is present. Truncating variants lower tumor mRNA even without LOH unless they escape nonsense-mediated decay (NMD), as the two most frequent *BRCA1* alleles do. Predicted-damaging missense variants lower protein expression when the affected residue is buried in the 3D structure. To classify a variant of uncertain significance (VUS), tumor LOH alone is weak evidence (likelihood ratio 1.6) unless the locus is rarely lost by chance, the normal allele is the one lost, or the tumor shows the matching molecular phenotype. We release the reclassified variant catalog, a background-LOH atlas of 17,402 human genes, and all code to reproduce the study.

## Introduction

Inherited (germline) genetic testing now guides both cancer treatment and prevention. Poly(ADP-ribose) polymerase (PARP) inhibitors are approved for patients with inherited *BRCA1* or *BRCA2* variants who develop breast, ovarian, or pancreatic cancer^1,2,3^. Sequencing tumor and normal DNA together in unselected patients finds pathogenic germline variants that guideline-based testing misses^4^. One of the main references for inherited risk across adult cancers is still the 2018 TCGA PanCanAtlas germline study. Building on an earlier survey of 12 cancer types^5^, it examined 10,389 patients with 33 cancer types and reported 853 pathogenic or likely pathogenic (P/LP) germline variants in 8% of them^6^.

Three things have changed since 2018. First, the classification guidelines have become a quantitative, points-based framework with many newly added rules^7,8,9^, including explicit criteria for loss-of-function variants and calibrated thresholds for computational predictors^10,11^. Second, the supporting databases have grown: ClinVar and ClinGen now give expert-reviewed variant interpretations and gene-disease validity ratings for most hereditary cancer genes^12,13^, the Genome Aggregation Database (gnomAD) has grown from tens of thousands of people to about 730,000 exomes^14,15^, and the MANE Select project defines one reference transcript per gene^16^. Third, laboratories have shown how often classifications change: in one large clinical cohort, about one quarter of reported variants of uncertain significance (VUS) were later reclassified^17^.

The 2018 study left at least two open questions. The first is how much of its classified variant catalog holds under current rules and databases. The second is how to read the tumor. Under Knudson’s two-hit model, an inherited tumor-suppressor variant results in complete loss of the gene’s function only when the remaining normal copy of the gene is also lost in the tumor^18^. Later work in 17,152 prospectively sequenced patients showed that many tumors of germline carriers bear no molecular sign that the inherited variant drove the tumor^19,20^. Second hits have been used to nominate cancer predisposition genes^21^, and loss of heterozygosity (LOH), the loss of one parental copy at the gene, tracks homologous recombination deficiency in *BRCA1* and *BRCA2* carriers^22^. Yet when ClinGen reviewed tumor features as evidence for classifying germline variants, it endorsed somatic hotspots and specific tumor phenotypes but not LOH or second somatic mutations, because their strength had not been measured^23^.

Here we reanalyze the 2018 germline calls with 2026 classification rules, a gene set defined by rule, a population reference classified the same way as the cases, and the tumor of every carrier (Figure 1). We ask the following questions: What variants remain pathogenic, and are they dominant predisposition alleles? How many carriers exceed the population rate, and in which genes and cancers? And what does the tumor show in related molecular signatures, both about the biology of a known pathogenic variant and about the classification of an uncertain one? The updated answers change how this TCGA germline reference should be read and used in 2026.

**Figure 1.**
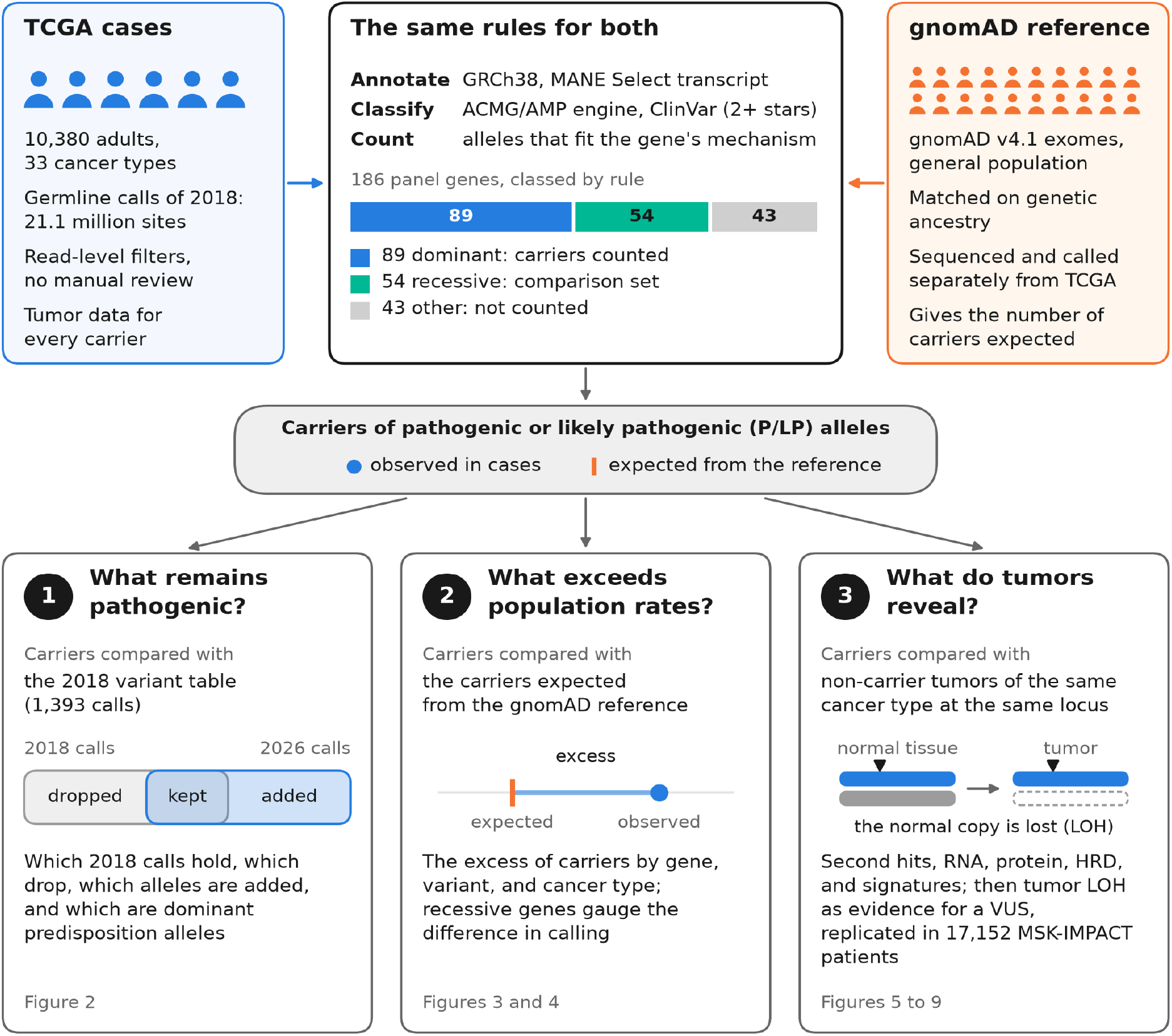
Study design. Top: cases and a population reference pass through the same rules. The cases (blue) are the patients and germline calls of the 2018 PanCanAtlas study of The Cancer Genome Atlas (TCGA). The reference (orange) is the exome collection of the Genome Aggregation Database (gnomAD v4.1), matched to each patient on genetic ancestry; it was sequenced and called separately from TCGA, so it is a population reference and not a control group. Variants on both sides are annotated on one transcript per gene (MANE Select) of the GRCh38 genome, classified by an automated engine for the ACMG/AMP guidelines together with ClinVar assertions of at least two review stars, and counted only if they fit the way the gene causes cancer. The bar shows how the 186 panel genes are classed by rule: the set of dominant genes, the recessive class that serves as a comparison set to gauge differences in variant calling, and other genes that are not counted. Middle: the rules give the carriers of pathogenic or likely pathogenic (P/LP) alleles, observed in cases and expected from the allele frequencies of the reference. Bottom: the three questions of the study, each a comparison of the carriers with something else: with the 2018 variant table, with the number of carriers expected from the reference, and, for the tumor of every carrier, with non-carrier tumors of the same cancer type at the same locus. The small diagrams in the bottom row are schematic and show no data. ACMG/AMP, American College of Medical Genetics and Genomics and Association for Molecular Pathology; VUS, variant of uncertain significance; LOH, loss of heterozygosity (the tumor has lost one of the two parental copies of the locus); HRD, homologous recombination deficiency; MSK-IMPACT, a clinical sequencing cohort of Memorial Sloan Kettering Cancer Center.

## Results

### TCGA and population reference reanalyzed with updated ACMG guidelines

To separate the effect of new classification rules from that of new data, we kept the patients and the germline calls of the 2018 study and updated every later step: filtering, annotation, classification, and statistics (Figure 1; Table 1). The call set holds 21.1 million variant sites in 10,389 patients. We removed nine cases whose entry in the released germline file carries a tumor barcode instead of a normal one (Methods), which left 10,380 adults with 33 cancer types; 78% of them were of European genetic ancestry. Sites were lifted from GRCh37 to GRCh38, annotated on the MANE Select transcript, and scored by an automated ACMG/AMP engine (fastVEP)^24,25^ that does not look up a variant’s own ClinVar entry. A variant is P/LP if the fastVEP engine calls it P/LP, or if ClinVar lists it as P/LP with at least two review stars and no conflict; a ClinVar benign or likely benign assertion with at least two stars overrides the engine. No step uses manual review, so the analysis can be rerun from the controlled-access call file with the code we provide. Of the 1,393 variants prioritized in 2018, we found 1,390 again in the same patient at the same position, 1,331 of them with the same allele (Methods).

**Table 1.** What changed between the 2018 PanCanAtlas study and this reanalysis.

| **Analysis step** | **2018 study** | **This reanalysis** |
|---|---|---|
| Variant classification | CharGer<sup>47</sup>, ClinVar 2016, ExAC | Automated ACMG/AMP engine (fastVEP)<sup>24,25</sup>, ClinVar 2026-11, gnomAD v4.1, calibrated REVEL<sup>48</sup>, SpliceAI<sup>49</sup>, ClinGen validity; as a benchmark, a second track with ClinGen VCEP rules, AlphaMissense, and MaveDB |
| Candidate selection | Pre-filtered variant list with manual read review | Automated selection and read-level quality control, rerun from the call file |
| Transcript | Most severe consequence across all transcripts | MANE Select (or MANE Plus Clinical) |
| Gene panel | 152 genes, dominant and recessive together | 186 genes; 89 dominant genes defined by rule, with a mechanism filter; 54 recessive-class genes as a comparison set for differences in variant calling |
| Comparison group | Other TCGA cancer types | gnomAD v4.1 of matching ancestry as a population reference, classified by identical rules; within-TCGA test stratified by sequencing center and ancestry |
| Second hits | Tumor read counts for prioritized variants | Locus-specific LOH for every carrier against non-carrier tumors, somatic mutations, and promoter methylation; replication in 17,152 MSK-IMPACT patients |
| Tumor phenotypes | Within-cancer RNA percentiles | Copy-number-adjusted RNA, protein by RPPA and mass spectrometry, protein structure, mutational signatures, HRD matched on locus LOH, subtype, age, and survival |
| Tumor evidence for classification | Not calibrated | Likelihood ratios for LOH after four adjustments, allele-specific LOH in MSK-IMPACT, a context-dependent point scheme, and an atlas of background LOH for 17,402 genes |

Two design choices shape the results. First, the gene set is defined by rule. A gene is in the dominant set if a ClinGen cancer expert panel rates an autosomal dominant or semidominant cancer-predisposition relationship as Definitive, Strong, or Moderate, or if it is a cancer gene on the ACMG secondary-findings list that is reported for heterozygotes^26,27^; two genes rated Definitive by other ClinGen panels are documented exceptions (Table S1). This gives 89 autosomal dominant cancer-predisposition genes, which we call the dominant genes. A variant counts as a predisposition allele only if it fits the way its gene causes cancer. Loss-of-function variants do not count in genes that act through gain of function (such as *RET*, *MET*, and *ALK*), and in *POLE* and *POLD1* only missense and in-frame variants in the exonuclease domain count^28^. The 54 genes whose only strong ClinGen cancer curation is recessive form a separate recessive class. We use this class as a comparison set: heterozygous carriers of these genes are not expected to be much more common among patients with cancer, so their number gauges technical differences between the call sets. It is not a true negative control, because one altered copy of some of these genes may carry a small risk. Second, we ran the same engine, tiers, and mechanism rules on every gnomAD v4.1 exome variant in the panel genes, and compared each patient with the gnomAD group that matches their genetic ancestry. gnomAD is a population reference and not a control group: its exomes were sequenced, called, and filtered separately from TCGA, so the two sides share the fastVEP classification but not the laboratory or the variant calling. We therefore speak of the number of carriers expected from this gnomAD reference, and not of a control group for TCGA.

### Most 2018 pathogenic variant classifications hold, but only about half are dominant predisposition alleles

We first asked how much of the 2018 catalog holds, by classifying each of its variants again using the up-to-date fastVEP tool. Of the 853 P/LP calls of 2018, 656 (77%) remain P/LP under the 2026 rules (460 of 586 unique variants; Figure 2A; Table S2). The other 197 lost that status for four reasons (Figure 2B). Ninety are now uncertain or conflicting in ClinVar, 28 are now benign or likely benign in ClinVar with at least two stars, and 36 lack the evidence the engine needs. The remaining 43 were loss-of-function variants only on a transcript other than MANE Select. For example, *PALB2* c.84C>T is a synonymous change (p.Y28=) on the MANE Select transcript but was called a stop-gain (p.Q23*) on a short alternative isoform in 2018 (it is counted among the ClinVar benign calls above, because that override is applied first). This kind of update arises because the 2018 implementation of the ACMG/AMP variant classification rules took the most severe consequence across all transcripts, whereas the current implementation uses the MANE Select transcript.

**Figure 2.**
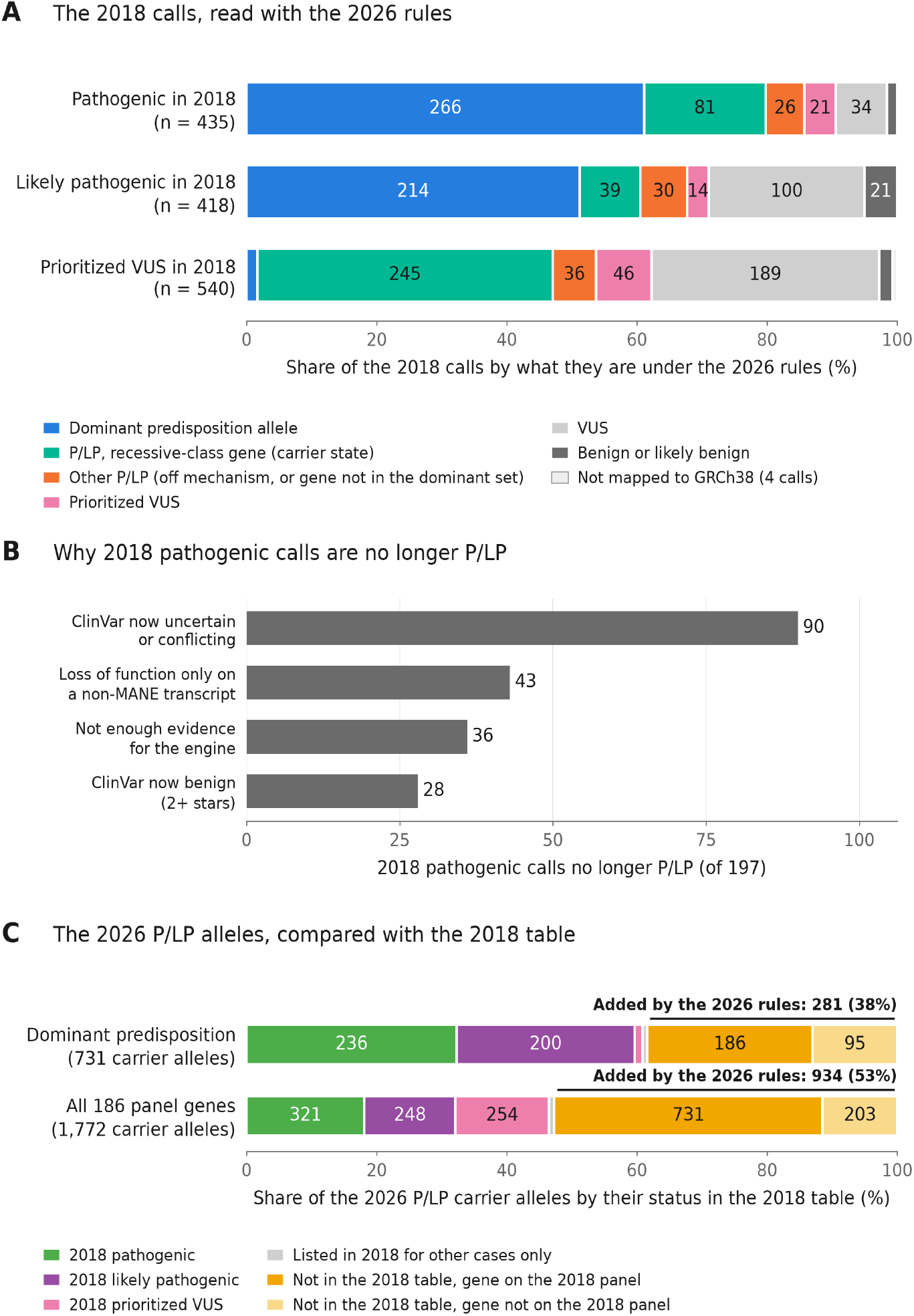
The 2018 variant catalog under 2026 rules, and carrier alleles added since. (A) The 1,393 variant calls of 2018 by their 2018 category (rows) and their 2026 classification (colors; counts are shown for segments of at least 3%). A dominant predisposition allele is a pathogenic or likely pathogenic (P/LP) allele in a dominant gene that fits the gene’s mechanism. A P/LP allele in a recessive-class gene is a carrier state: the gene causes disease only when both copies are affected. Other P/LP calls do not fit the mechanism (for example a loss-of-function variant in a gene that acts through gain of function) or lie in genes outside the dominant set. VUS, variant of uncertain significance; a prioritized VUS is a VUS with at least one pathogenic criterion of moderate or higher strength, or with a one-star ClinVar pathogenic assertion; four prioritized VUS of 2018 could not be mapped to the GRCh38 genome. (B) Reasons why 197 calls that were pathogenic or likely pathogenic in 2018 are no longer P/LP. MANE, the one reference transcript per gene used here; “the engine” is the automated classifier; “2+ stars” is a ClinVar review status of at least two stars. (C) All 2026 P/LP carrier alleles, in the dominant genes and in all panel genes, by their status in the 2018 table. One unit is one qualifying allele in one patient (passing read-level quality filters, rare, and fitting the mechanism; Methods). Green, purple, and pink: listed for the same patient in 2018 as pathogenic, likely pathogenic, or prioritized VUS; gray: listed in 2018 only for other patients; dark and pale gold: absent from the 2018 table, in genes that were or were not on the 2018 panel. Brackets give the share of carrier alleles added by the 2026 rules. See also Figure S1 and Tables S1 and S2.

Of the 656 calls that remain P/LP, 480 are alleles in a dominant cancer-predisposition gene that fit the gene’s mechanism, which is 56% of the original 853. The other 176 are heterozygous alleles in recessive-class genes (120, led by *COL7A1*, *GJB2*, *BLM*, and *FANCM*), alleles in genes outside the dominant set (38), or alleles that do not fit the gene’s mechanism (18, including 14 loss-of-function calls in *POLE*). The 2018 panel included recessive genes, and so the 8% headline of the 2018 paper combined carriers of both dominant and recessive genes. The same holds for the 540 prioritized VUS of 2018. Of these, 290 (54%) are now P/LP, but 245 of them are carrier alleles in recessive-class genes (led by *ERCC3*, *FANCA*, *BLM*, and *FANCI*) and only 9 are dominant predisposition alleles. The 2018 VUS list did not hide a large pool of missed dominant predisposition variants.

Current rules also find many P/LP carrier alleles that are not in the 2018 table (Figure 2C). In the 89 dominant cancer-predisposition genes, we count 731 P/LP carrier alleles (one allele in one patient) across 706 patients. Of these, 436 were listed in 2018 as pathogenic or likely pathogenic, 9 as prioritized VUS, and 5 only for other patients. The remaining 281 (38%) were absent from the 2018 table, and 266 of the 706 carriers (38%) had no allele listed at all. Most added alleles are loss-of-function variants (173; 81 are missense), most rest on a current ClinVar assertion (200; 81 rest on the fastVEP ACMG/AMP engine alone), and most lie in genes that were already on the 2018 panel (186; 95 lie in genes added since). The genes with the most added alleles are *LZTR1*, *MBD4*, *BRCA2*, *BRCA1* and *ATM*. Only 6 added alleles have a gnomAD frequency above the 0.05% threshold used in 2018. Because our updated pipeline has no manual review, we cannot tell which of these alleles the 2018 filters or read inspection removed on purpose. The same rules are applied to gnomAD, so every added allele is counted on both sides of the comparison below. The reclassified alleles are listed without patient identifiers in Data S1.

How good is the automated fastVEP engine by itself? Against ClinVar assertions with at least two stars, it almost never calls a benign variant P/LP (4 of 28,637), and it recovers 95% of pathogenic loss-of-function variants but only 12% of pathogenic missense variants (Figure S1B; Note S1). In this analysis, pathogenic missense variants therefore reach P/LP almost entirely through ClinVar. The mechanism rule matters as well: it removes 17% of the engine’s P/LP calls in gnomAD, mostly loss-of-function variants in *POLE*, *ALK*, and *POLD1*, which is why it must be applied to cases and reference populations alike. We return to newer data resources that may narrow the missense classification gap at the end of the Results.

### The carrier rate of patients with cancer is about 2.6% above the reference

A carrier rate has meaning only against the rate in the general population. For each patient we therefore computed, from gnomAD allele frequencies in the matching ancestry group, the probability of carrying a qualifying allele, and added these probabilities to obtain the expected number of carriers. Among the 10,380 cases, 706 (6.8%; 95% confidence interval 6.3% to 7.3%) carry at least one quality-controlled P/LP allele in a dominant gene (Figure 3A). A reference population with the same ancestry proportions, built from gnomAD under the same rules, predicts 4.2%, a raw excess of 2.6 carriers per 100 cases. About six in ten carriers (61%) are therefore expected from population rates alone.

**Figure 3.**
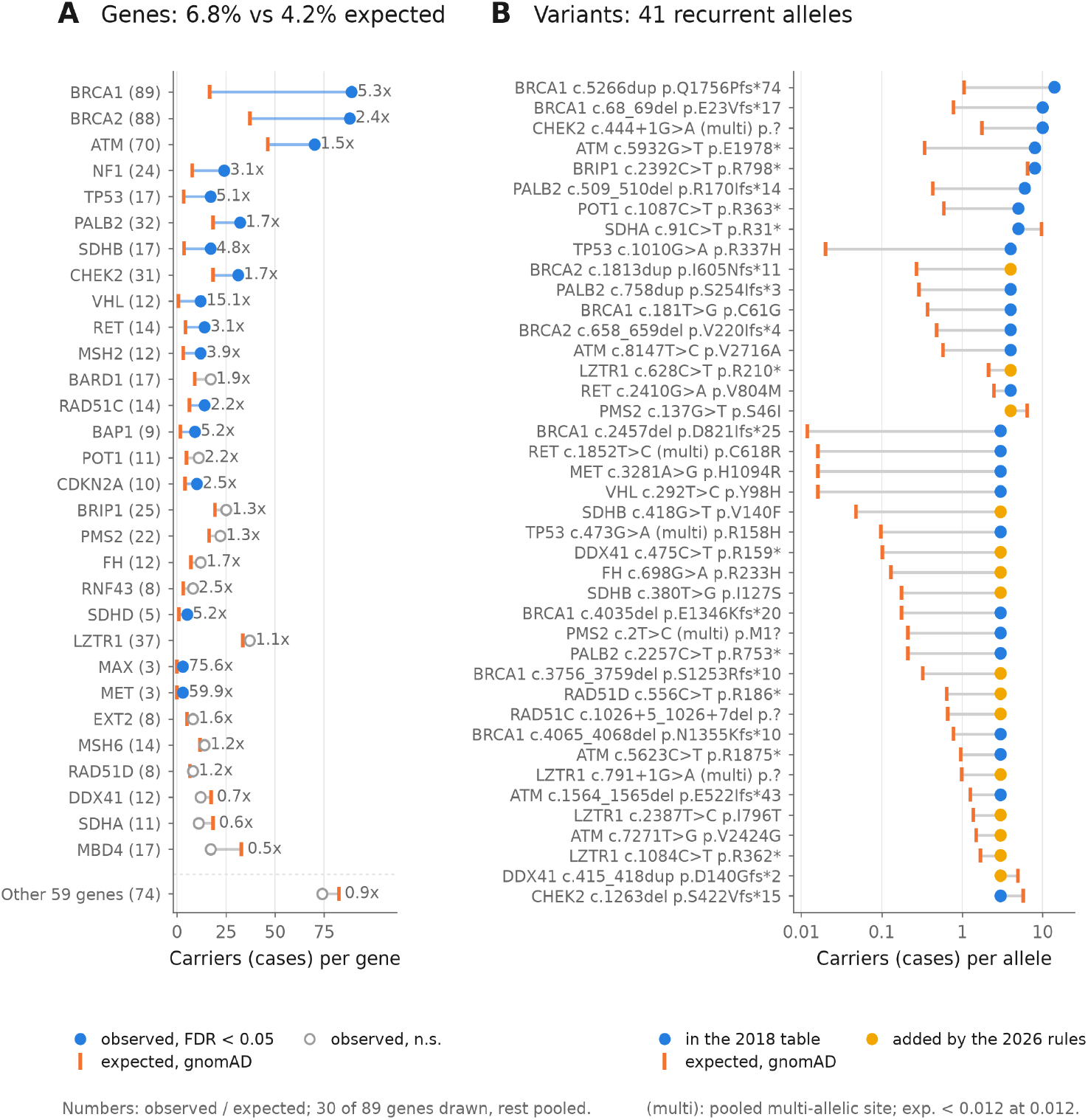
Carriers in excess of the population, by gene and by recurrent variant. In both panels, the observed number is the count of TCGA patients who carry a pathogenic or likely pathogenic (P/LP) allele, and the expected number is what the allele frequencies of gnomAD predict for patients of the same genetic ancestry, with variants classified by the same rules. gnomAD is a population reference that was sequenced and called separately from TCGA. (A) Observed and expected carriers per gene, all 33 cancer types together, for the 30 of 89 dominant genes with at least 8 carriers or a significant excess; the other dominant genes are pooled in the bottom row. Blue circles are observed carriers (filled at a false discovery rate [FDR] below 0.05; open, not significant [n.s.]), orange ticks are expected carriers, numbers in parentheses are observed carriers, and labels give observed over expected. Genes are ordered by excess carriers (observed minus expected). The panel title gives the overall percentage of patients who carry an allele and its expectation. (B) The 41 P/LP variants and pooled multi-allelic sites of the dominant genes that are carried by three or more patients, on a log scale. Labels give gene, coding change, and protein change; “(multi)” marks a pooled multi-allelic site and “p.?” a splice variant without an annotated protein effect. Circles are observed carriers (blue if the allele is in the 2018 table, gold if added by the 2026 rules) and orange ticks are gnomAD expectations (expectations below 0.012 are drawn at 0.012). The 507 qualifying alleles seen in one or two cases are not shown. Because the variants are selected for recurrence, their counts exceed those of typical alleles; the panel shows which recurrent alleles population frequency alone explains. See also Figure S2 and Table S3.

TCGA exomes and gnomAD were not sequenced or called in the same way, so we used the recessive-class genes to gauge the difference in sensitivity of identifying carriers. Heterozygous carriers of these genes should be barely enriched in cancer, and TCGA finds 0.94 times the number that gnomAD predicts. Scaling the dominant-gene expectation by this factor gives a calibrated excess of 2.9 per 100 cases (95% confidence interval 2.3 to 3.5). If some recessive-class alleles do raise risk in heterozygotes, the factor is too high and the calibrated excess is conservative. Note S2 separates this factor into alleles that gnomAD holds and alleles that it does not.

The excess is concentrated in a few cancer types. It is 23.2 per 100 in pheochromocytoma and paraganglioma (27.4% carriers) and 17.7 per 100 in ovarian cancer (21.8%), between 3.2 and 6.0 per 100 in sarcoma, stomach, pancreatic, and breast cancer, mesothelioma, and papillary renal cell carcinoma, and below 3 per 100 in every other type (Figure S2A). In 10 cancer types the carrier rate is slightly below expectation, by up to 2.0 per 100. The excess also decreases with age at diagnosis, from 6.0 per 100 before age 45 to -0.1 per 100 at 75 and older (Table S3).

The estimate is stable to how variant pathogenicity and the gene panel are defined (Figure S2B). Across six alternative definitions, the calibrated excess stays between 2.3 and 2.9 per 100 (Note S2). Adding recessive or lower-risk genes raises the observed and the expected rate together, so the excess is nearly unchanged while the ratio of observed to expected carriers falls, from 1.6 for the dominant genes to 1.2 when the 46 recessive-class and X-linked cancer genes are also counted.

The higher burden in TCGA is also stable to the choice of reference subset and to sample quality (Note S2; Table S3). Excluding UK Biobank participants from the European reference in gnomAD moves the raw excess among European-ancestry cases from 2.88 to 2.76 per 100. Modeling admixture as continuous, with Ashkenazi Jewish and Finnish sub-ancestry, gives a calibrated excess of 2.84 to 2.86, and excluding 15 outlier samples gives 2.8. Clonal hematopoiesis in blood-derived normal DNA does not inflate the counts either. Variants at allele fractions of 0.10 to 0.30 in the common clonal-hematopoiesis genes are enriched in blood normals and in older patients. Among variants that pass the germline filter (allele fraction of at least 0.30), the hereditary cancer genes most prone to clonal hematopoiesis (*TP53*, *ATM*, and *CHEK2*) show no excess in blood normals (Figure S3A; Note S2).

However, the estimate is sensitive to a handful of recurrent artifact sites. Our updated read filter requires a heterozygous allele fraction of at least 0.30 and excludes alleles that recur in five or more samples with a skewed median allele fraction, which removes these sites (Methods). With only the 2018 read filter in its place (allele fraction of at least 0.20), carriers rise to 973 (9.4%), the excess doubles to 5.2 per 100, and the ratio for recessive-class genes rises above 1 (1.11). Of the 338 extra P/LP calls, 263 sit at six sites with a median allele fraction of 0.24. Clonal hematopoiesis or tumor contamination would not pile up at the same low-fraction sites in dozens of patients, so these are likely sequencing artifacts, which visual review may have removed in 2018. Removing recurrent low-fraction sites alone brings the calibrated excess back to 3.0 per 100, close to the 2.9 of the primary analysis. Once those sites are gone, the estimate does not depend on the exact allele-fraction threshold.

### Seventeen dominant predisposition genes account for higher P/LP burden

We next asked which genes, alleles, and cancer types carry the higher burden of P/LP variants, with the same comparison of observed TCGA carriers and the gnomAD reference expectation. Across all 33 cancer types, 17 dominant genes have significantly more carriers than gnomAD predicts (false discovery rate [FDR] < 0.05; Figure 3A; Table S3). *BRCA1* (89 observed, 16.7 expected) and *BRCA2* (88, 37.3) account for 45% of the whole excess. *ATM*, *PALB2*, and *CHEK2* are enriched 1.5-, 1.7-, and 1.7-fold; the others are *VHL*, *SDHB*, *SDHD*, *MAX*, *RET*, *NF1*, *TP53*, *MSH2*, *RAD51C*, *BAP1*, *CDKN2A*, and *MET*. Four of these genes (*CHEK2*, *RAD51C*, *MSH2*, and *CDKN2A*) had no gene-cancer association at FDR < 0.05 in the 2018 study, which compared each cancer type with the other cancer types of TCGA. Together these genes have 450 carriers against 173 expected, so 62% of their carriers are in excess of the reference population, from 34% for *ATM* to 99% for *MAX*. The other 66 dominant genes with any carrier or expectation have 276 carriers against 268 expected. Several familiar genes with 14 or more carriers (*BRIP1*, *PMS2*, *MSH6*, and *LZTR1*) are within 1.3-fold of expectation pan-cancer. Three genes with 11 or more carriers fall below expectation (*MBD4*, *SDHA*, and *DDX41*); for *MBD4* this traces to two frameshift alleles at one homopolymer that gnomAD calls and the TCGA call set does not (Note S3).

Recurrent alleles explain a minority of the excess (Figure 3B). In total, 41 P/LP variants or pooled multi-allelic sites are carried by three or more patients (174 carriers). Among the 7,238 P/LP alleles of dominant genes that gnomAD holds, 21 would be expected to reach three carriers (107 carriers), against 39 alleles and 168 carriers observed. Recurrent alleles thus contribute about 67 excess carriers, 25% of the total of 273; most of the excess comes from alleles seen in one or two patients. The clearest are *BRCA1* c.5266dup (p.Q1756Pfs*74), with 14 carriers against 1.1 expected; c.68_69del (p.E23Vfs*17) in the same gene, with 10 against 0.8; *ATM* c.5932G>T (p.E1978*), with 8 against 0.3; and *PALB2* c.509_510del (p.R170Ifs*14), with 6 against 0.4.

Carriers of dominant genes occur in all 33 cancer types, but 242 of the 362 gene-cancer combinations with a carrier have only one (Figure 4). *BRCA1*, *BRCA2*, and *ATM* carriers are found in 16, 20, and 21 cancer types, although in most cancer types, their carrier counts are close to the population expectation.

**Figure 4.**
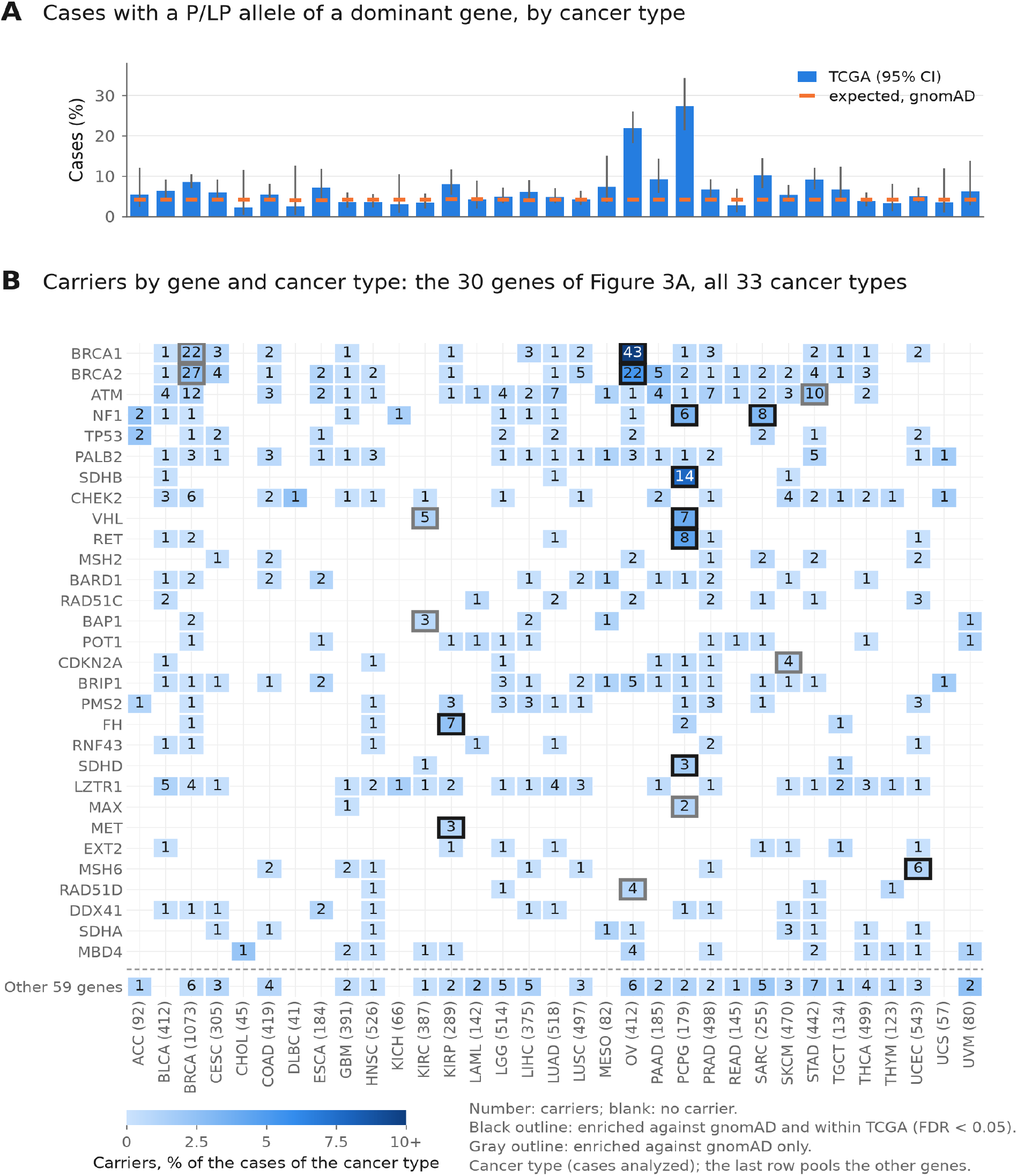
Carriers by gene and cancer type. (A) Percentage of cases with a pathogenic or likely pathogenic (P/LP) allele in a dominant gene in each of the 33 cancer types (blue bars, 95% Wilson confidence intervals) and the percentage expected from gnomAD allele frequencies for patients of the same genetic ancestry (orange ticks), aligned with the columns of panel B. (B) Carrier counts for the 30 genes of Figure 3A in all cancer types; the other dominant genes are pooled in the bottom row. Numbers are carriers, shading is the percentage of cases of that cancer type (capped at 10%), and blank cells have no carrier. Black borders mark gene-cancer pairs with more carriers than gnomAD predicts and also more than in the other TCGA cancer types, after stratifying by sequencing center and ancestry; gray borders mark pairs with more carriers than gnomAD predicts only (false discovery rate [FDR] < 0.05; all 19 significant pairs are in the genes shown). Case counts per cancer type are in parentheses. Cancer types: ACC, adrenocortical carcinoma; BLCA, bladder urothelial carcinoma; BRCA, breast invasive carcinoma; CESC, cervical squamous cell carcinoma and endocervical adenocarcinoma; CHOL, cholangiocarcinoma; COAD, colon adenocarcinoma; DLBC, diffuse large B-cell lymphoma; ESCA, esophageal carcinoma; GBM, glioblastoma; HNSC, head and neck squamous cell carcinoma; KICH, chromophobe renal cell carcinoma; KIRC, clear cell renal cell carcinoma; KIRP, papillary renal cell carcinoma; LAML, acute myeloid leukemia; LGG, lower-grade glioma; LIHC, hepatocellular carcinoma; LUAD, lung adenocarcinoma; LUSC, lung squamous cell carcinoma; MESO, mesothelioma; OV, ovarian serous cystadenocarcinoma; PAAD, pancreatic adenocarcinoma; PCPG, pheochromocytoma and paraganglioma; PRAD, prostate adenocarcinoma; READ, rectal adenocarcinoma; SARC, sarcoma; SKCM, skin cutaneous melanoma; STAD, stomach adenocarcinoma; TGCT, testicular germ cell tumors; THCA, thyroid carcinoma; THYM, thymoma; UCEC, uterine corpus endometrial carcinoma; UCS, uterine carcinosarcoma; UVM, uveal melanoma. See also Table S4.

Among the 120 gene-cancer pairs with at least two carriers, 19 exceed the gnomAD expectation at FDR < 0.05, and 11 of these are also enriched when the cancer type is compared with all other TCGA cancer types, with stratification by sequencing center and ancestry (Figure 4B; Table S4). The 11 pairs supported by both tests are *BRCA1* and *BRCA2* in ovarian cancer; *SDHB*, *VHL*, *RET*, *NF1*, and *SDHD* in pheochromocytoma and paraganglioma; *NF1* in sarcoma; *FH* and *MET* in papillary renal cell carcinoma; and *MSH6* in endometrial carcinoma. The other 8 are *BRCA1* and *BRCA2* in breast cancer, *VHL* and *BAP1* in clear cell renal carcinoma, *MAX* in pheochromocytoma and paraganglioma, *CDKN2A* in melanoma, *ATM* in stomach cancer, and *RAD51D* in ovarian cancer. Four established pairs are suggestive (FDR < 0.15): *TP53* in adrenocortical carcinoma (FDR 0.07; both carriers have the p.R337H founder allele), *RB1* in sarcoma (0.08), *BRCA2* in pancreatic cancer (0.09), and *PALB2* in stomach cancer (0.13). Two pairs at FDR < 0.05 were not in the 2018 association table: *RAD51D* in ovarian cancer and *CDKN2A* in melanoma. An exome-wide scan of loss-of-function-intolerant genes outside the panel found no convincing new predisposition gene (Figure S4; Table S5; Note S3).

In practical terms, 3.4% of patients carry a P/LP allele in a cancer gene on the ACMG secondary-findings list, 2.0% in *BRCA1*, *BRCA2*, or *PALB2*, and 0.5% in a mismatch repair gene (Figure S5A; Table S6). The rates for the ACMG secondary-findings genes and for *BRCA1*, *BRCA2*, or *PALB2* are 18.0% and 16.5% in ovarian cancer, 5.3% and 4.8% in breast cancer, and 3.8% and 3.2% in pancreatic cancer in the TCGA cohort.

### Second hits mark pathogenic alleles of dominant genes and depend on the cancer type

Under the two-hit model, an inherited tumor-suppressor variant results in complete loss of the gene’s function only when the remaining normal copy is also lost in the tumor. For every carrier we scored LOH at the position of the variant from allele-specific copy number, and somatic mutations in the same gene, and compared each carrier tumor with non-carrier tumors of the same cancer type at the same position. Every comparison is therefore made within a cancer type. For a pan-cancer result we add the observed and the expected numbers over the 33 cancer types, so a cancer type in which the locus is often lost does not create an enrichment; a result for a gene in one cancer type uses that cancer type alone. Among carriers of P/LP variants in dominant loss-of-function genes, 46.4% of tumors have LOH against 29.6% expected (314 observed, 200 expected; 1.57-fold; Figure 5A). The enrichment is specific to this group. As in 2018, we set apart prioritized VUS, here defined as variants that the fastVEP ACMG engine calls VUS with at least one pathogenic criterion of moderate or higher strength, or those that have a one-star ClinVar P/LP assertion (Methods). The ratio of observed to expected is 1.03 for the other VUS in the same genes (n = 7,707), 1.10 for prioritized VUS (n = 913), 1.02 for benign variants (n = 3,481), and 0.95 for P/LP alleles in recessive-class genes (n = 598). The enrichment of P/LP alleles in dominant genes is not a side effect of whole-genome doubling (1.56-fold when the baseline is also stratified by doubling), and it holds for LOH by deletion, copy-neutral LOH, and LOH with gain of the retained copy (Figure S6A–B; Note S4). Somatic mutations in the same gene are 1.38-fold more common than expected (41 observed, 30 expected), though less clearly after matching on tumor mutation burden (1.27-fold; p = 0.04). We did not determine the phase of these mutations, so some of them may lie on the same copy as the germline variant. Counting either event, 51.6% of tumors have a second hit, compared with 31.4% expected (1.64-fold).

**Figure 5.**
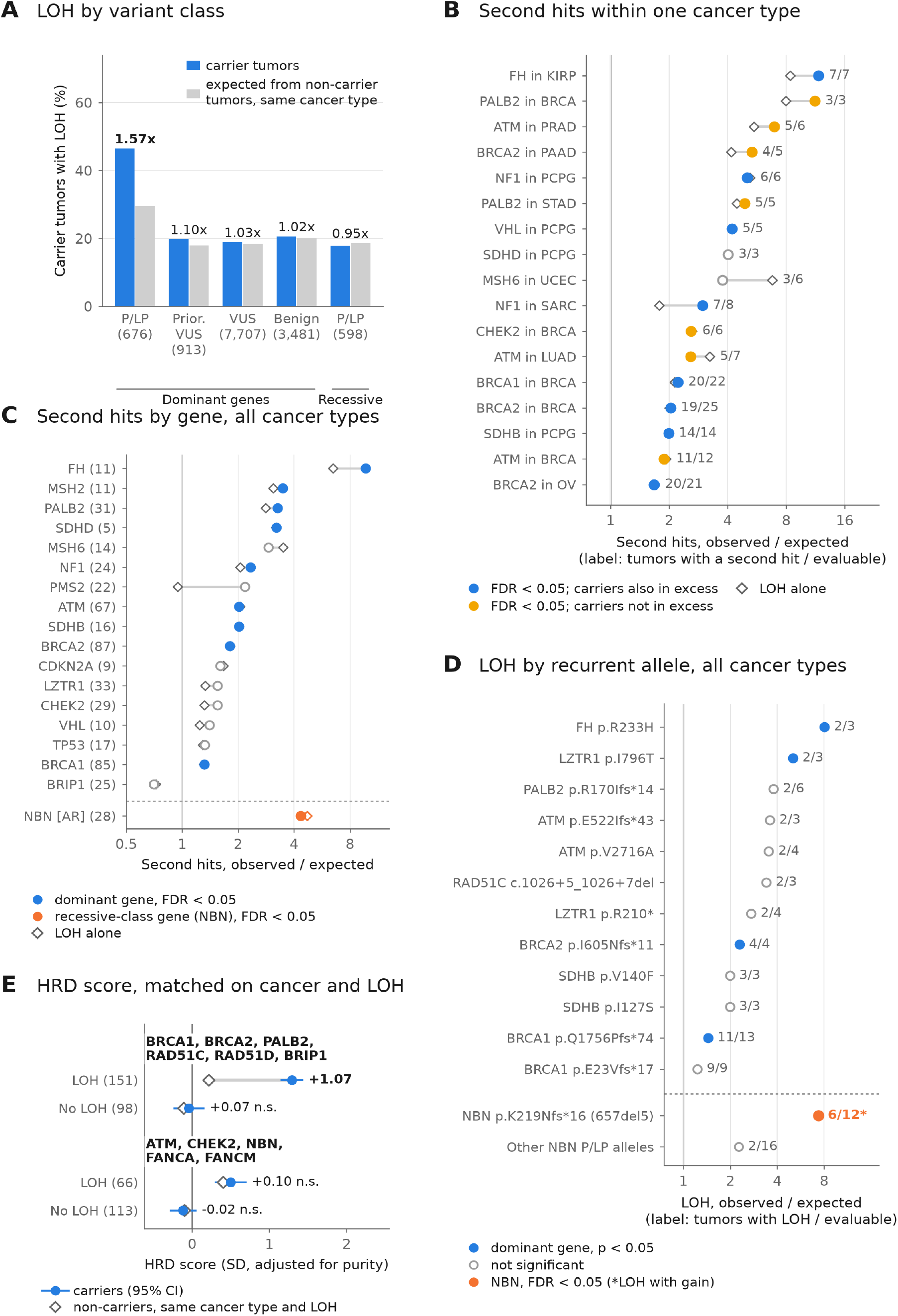
Second hits in carrier tumors by variant class, gene, cancer type, and variant, and their link to homologous recombination deficiency. A second hit is the loss of the remaining normal copy of the gene in the tumor, by loss of heterozygosity (LOH; the tumor has lost one of the two parental copies of the locus) or by a somatic mutation in the same gene. Every comparison is made within a cancer type: the expected number is the sum, over carrier tumors, of the rate of LOH (or of a second hit) among non-carrier tumors of the same cancer type at the same genomic position. Panels A, C, and D add observed and expected numbers over all 33 cancer types; each row of panel B is one cancer type. (A) Percentage of carrier tumors with LOH at the variant position (blue) and the percentage expected (gray), for variants in dominant loss-of-function genes by classification and for pathogenic or likely pathogenic (P/LP) alleles in recessive-class genes. Numbers above the bars are observed over expected, and numbers in parentheses are evaluable tumors; for P/LP alleles of dominant genes the ratio is 1.56 when the expectation is also stratified by whole-genome doubling of the tumor. VUS, variant of uncertain significance; Prior. VUS, prioritized VUS (a VUS with at least one pathogenic criterion of moderate or higher strength, or with a one-star ClinVar pathogenic assertion); Benign, ClinVar benign or likely benign with at least two review stars. (B) Observed over expected second hits (log scale) for pairs of a dominant loss-of-function gene and a cancer type. Circles count LOH or a somatic mutation in the gene, and open diamonds count LOH alone. Filled circles are significant (false discovery rate [FDR] < 0.05): blue if the pair also has more carriers than gnomAD predicts (Figure 4B), gold if it does not. Labels give tumors with a second hit over tumors with copy-number and somatic mutation data. (C) The same by gene, all cancer types together (evaluable carriers in parentheses). Filled blue circles are dominant genes at FDR < 0.05; *NBN* (orange; AR, recessive class) is the only recessive-class gene with significant LOH enrichment. (D) Observed over expected LOH (log scale), all cancer types together, for recurrent P/LP alleles of dominant genes (filled blue at p < 0.05) and for *NBN* c.657_661del (p.K219Nfs*16, also known as 657del5; orange; FDR = 0.0016; the asterisk marks LOH with gain of the retained copy) against all other *NBN* P/LP alleles. Labels give tumors with LOH over evaluable tumors. (E) Homologous recombination deficiency (HRD) score of carrier tumors with and without LOH at the gene (blue circles, 95% confidence intervals) and of non-carrier tumors of the same cancer type with the same LOH status (open diamonds), for the six core homologous recombination genes (top) and for five other repair genes (bottom). The score is in standard deviations (SD) within cancer type and adjusted for tumor purity; labels give the difference between carriers and their matched non-carriers (n.s., not significant), and numbers in parentheses are carrier tumors. Cancer types: BRCA, breast invasive carcinoma; KIRP, papillary renal cell carcinoma; LUAD, lung adenocarcinoma; OV, ovarian serous cystadenocarcinoma; PAAD, pancreatic adenocarcinoma; PCPG, pheochromocytoma and paraganglioma; PRAD, prostate adenocarcinoma; SARC, sarcoma; STAD, stomach adenocarcinoma; UCEC, uterine corpus endometrial carcinoma. See also Figures S5 and S6 and Tables S6 and S7.

Of the 38 dominant loss-of-function genes with at least three evaluable carriers, eight have significant LOH enrichment pan-cancer (FDR < 0.05: *BRCA2*, *BRCA1*, *ATM*, *SDHB*, *FH*, *NF1*, *PALB2*, and *SDHD*), and *MSH2* joins them when somatic mutations are counted (5 of 10 tumors with a second hit; Figure 5C; Table S7B). *BRIP1* shows no enrichment (6 of 25 tumors with LOH, 8.3 expected), in line with its carriers occurring at the population rate.

Looking within cancer types shows selection that pan-cancer averages hide (Figure 5B; Table S7C). Of 52 gene-cancer pairs with at least three carriers, 14 have a significant excess of second hits, and 6 of these did not reach significance in the carrier-frequency test above. The clearest case is *CHEK2*. LOH is present in 6/6 breast cancers of *CHEK2* carriers (2.62-fold; FDR = 0.018) but in only 3/23 of their other tumors (13.0%; p = 1.8e-4 for the difference), which explains why *CHEK2* shows no LOH enrichment pan-cancer. For *VHL*, LOH is present in 5/5 pheochromocytomas and paragangliomas of carriers, a signal that is hidden pan-cancer by the near-universal loss of 3p in clear cell renal carcinoma. *NF1* in sarcoma is missed by LOH alone (4/8) but clear once somatic mutations are counted (7/8), and a second hit is present in 7/7 papillary renal cell carcinomas of *FH* carriers. Second hits also support established pairs that were underpowered in the frequency test: *ATM* in breast cancer (11/12 with LOH), prostate cancer (5/6 with a second hit), and lung adenocarcinoma (5/7 with LOH); *PALB2* in stomach (5/5) and breast cancer (3/3); and *BRCA2* in pancreatic cancer (4/5).

At the level of single variants, the strongest LOH signal is in a recessive-class gene (Figure 5D; Table S7D). *NBN* is the only recessive-class gene with significant LOH enrichment (8/28 tumors; FDR = 0.0047), and the signal comes from one allele, the Slavic founder variant c.657_661del (p.K219Nfs*16). LOH is present in 6/12 tumors of its carriers against 0.82 expected (FDR = 0.0016), while the other *NBN* P/LP alleles show no enrichment (2/16). In 5 of these 6 tumors the retained copy of 8q21 is gained (total copy number 3 to 5), and *NBN* mRNA is low in all 5 with RNA data (mean -1.75 SD; Figure S6C). Low expression of a gained gene indicates that the gained copy is the one with the truncating variant. Its carriers come from 12 different collection sites, which argues against a batch effect, but the numbers are small and the observation needs replication.

Two further observations are consistent with the two-hit model. None of 61 tumors of germline *BRCA1* carriers has *BRCA1* promoter methylation, against 3.17 expected (p = 0.036; Table S7M), as expected if an inherited variant and methylation are alternative first hits. And in 17,152 patients sequenced with MSK-IMPACT^20^, the recessive-class genes again show no LOH enrichment (0.95-fold), the MSK cohort’s LOH enrichment by gene correlates with ours across 20 shared dominant genes (Spearman rho = 0.54; p = 0.013), and *CHEK2* again differs by tissue: the normal allele is lost in 30/49 breast cancers and 66/207 other cancers of *CHEK2* carriers (p = 2.5e-4; Figure S7A; Tables S8M–N).

### Tumor RNA and protein show how variants act

RNA and protein show whether a variant changes the product of its own gene. As for LOH, each carrier tumor is compared with other tumors of the same cancer type. Tumor RNA separates loss-of-function from activating variants. In dominant loss-of-function genes, expression is in the lowest quarter for the cancer type in 57% of 506 carriers of truncating variants, as expected from nonsense-mediated decay (NMD), and in 52% of 27 carriers of splice or in-frame variants (p = 0.002). For carriers of missense variants the share is 29% of 112, not significantly different from the 25% expected by chance (p = 0.16). For activating alleles, expression is in the highest quarter in 13 of 17 tumors.

To examine effects within single genes and variants, we calculated the RNA of each gene in standard deviations (SD) within its cancer type, estimated the difference between carriers and non-carriers with adjustment for cancer type, for the copy number of the gene, and for tumor purity, and separated tumors with and without LOH (Methods; Figure 6; Tables S7F–K). Two patterns appear (Figure 6A). In some genes mRNA is already reduced without LOH, which is the effect of NMD on one of two copies; examples are *MSH2*, *LZTR1*, *DDX41*, *EXT2*, *SDHA*, and *PMS2*, and also the recessive-class genes. In others the reduction is larger when LOH is present (*FH*, *MSH6*, *ATM*, *CHEK2*, *SDHB*, *BRCA2*, and *BRIP1*). Low mRNA by itself therefore says little about selection in the tumor, because it is also seen in recessive-class carriers whose tumors show no LOH enrichment. Within cancer types, the RNA results follow the second-hit map (16 of 52 gene-cancer pairs at FDR < 0.05; Figure 6B; Table S7G). Expression is reduced for *FH* in papillary renal cell carcinoma, *CHEK2* and *ATM* in breast cancer, *MSH6* in endometrial carcinoma, and *ATM* in lung adenocarcinoma, and *RET* is overexpressed in pheochromocytoma and paraganglioma.

**Figure 6.**
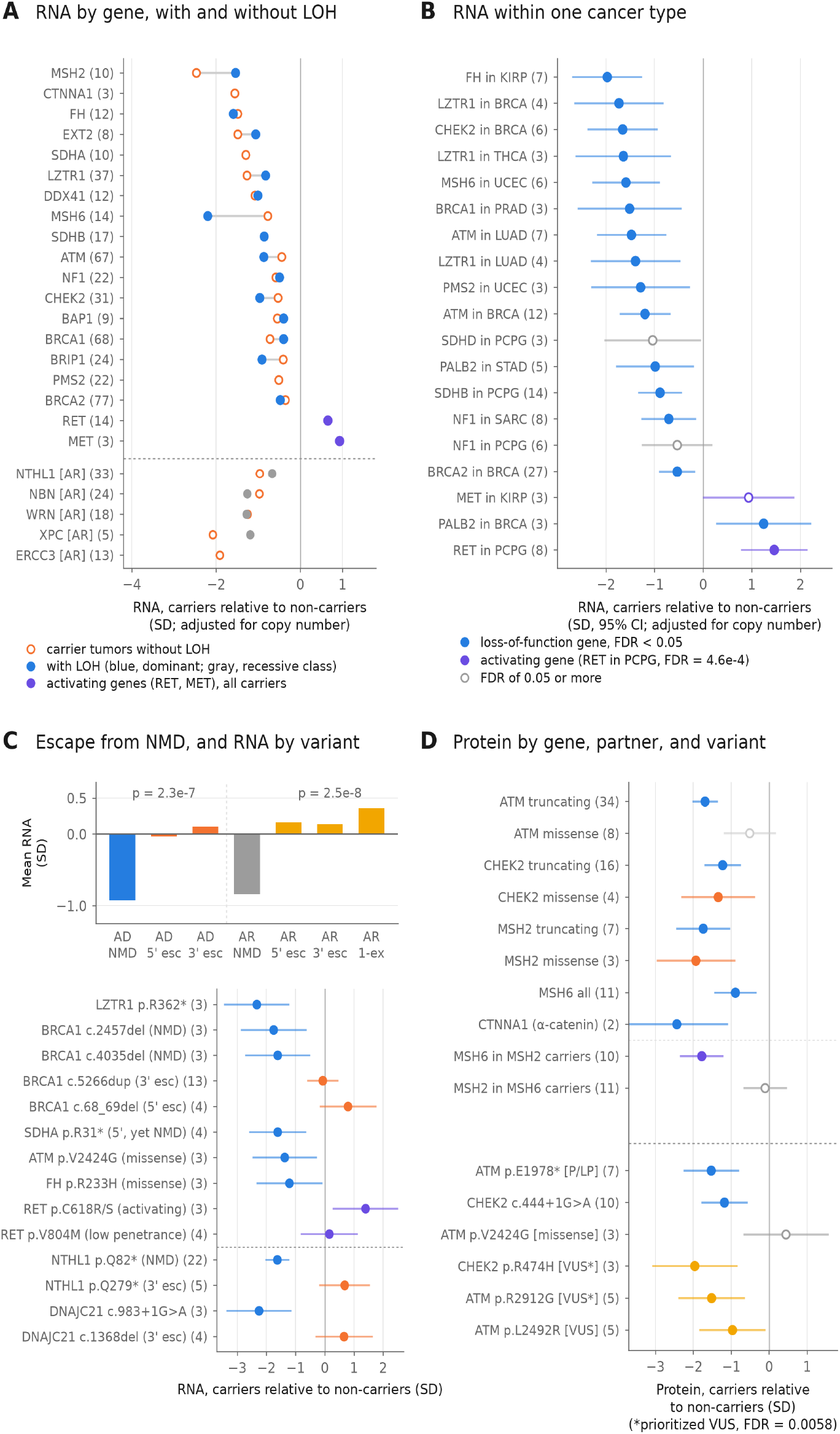
Tumor RNA and protein in carriers: the effect of LOH, escape from nonsense-mediated decay, and protein arrays. Each value is the difference in the tumor RNA (panels A to C) or protein (panel D) of a gene between carriers of a variant in that gene and non-carriers, in standard deviations (SD). RNA and protein levels of each gene were first ranked within each cancer type and converted to a normal scale, so that 0 is the average tumor of that cancer type and −1 is one SD below it. The differences come from linear models that adjust for cancer type and tumor purity, so carriers are always compared with tumors of the same cancer type, and estimates pool all cancer types unless one is named. In panels A and B and in the top of panel C the models also adjust for the copy number of the gene in the tumor, so that a lost or gained copy does not explain the difference. (A) RNA by gene for carriers of pathogenic or likely pathogenic (P/LP) variants, in tumors without loss of heterozygosity at the gene (LOH; open orange circles) and with LOH (filled circles: blue for dominant loss-of-function genes, gray for recessive-class genes, marked AR), and in all carriers of the activating genes *RET* and *MET* (purple). Lower RNA without LOH is the effect of nonsense-mediated decay (NMD), which removes the transcript of the variant copy. Numbers in parentheses are carriers. (B) RNA within one cancer type, for the 19 pairs of a dominant gene and a cancer type that reach a false discovery rate (FDR) below 0.05 without or with the adjustment for copy number, together with *MET* in KIRP; each estimate is the one adjusted for copy number (95% confidence intervals). Filled circles mark an FDR below 0.05 of the adjusted model (16 pairs; blue, loss-of-function genes; purple, activating genes), and open circles mark an FDR of 0.05 or more (3 pairs, 2 of which reach an FDR below 0.05 only without the adjustment; the open purple circle is *MET* in KIRP at p = 0.053). *SDHA* in SKCM (3 carriers) has no estimate adjusted for copy number and is not drawn. (C) Top: mean RNA of carriers of truncating alleles that are subject to NMD and of alleles predicted to escape it (5’ esc, stop codon close to the start codon; 3’ esc, stop codon in the last exon or in the last 50 nt before it; 1-ex, single-exon gene), in dominant (AD) and recessive-class (AR) genes, with Welch p values for NMD against escape. Bottom: RNA of single variants (95% confidence intervals; carriers in parentheses), contrasting alleles subject to NMD (blue) with escape alleles (orange) within *BRCA1*, *NTHL1*, and *DNAJC21*, and showing the exception *SDHA* p.R31* (close to the start codon, yet reduced), the missense variants *ATM* p.V2424G and *FH* p.R233H, and the activating *RET* hotspot p.C618R/S against the low-penetrance allele p.V804M (purple). (D) Protein on reverse-phase protein arrays (RPPA; 95% confidence intervals; carriers in parentheses; open circles, not significant). Top: the protein encoded by the gene, by variant class (blue, truncating or all P/LP variants; orange, missense variants with significantly reduced protein); *CTNNA1* is measured as alpha-catenin. Middle: the partner protein in the MSH2-MSH6 dimer. Bottom: single variants (blue, P/LP; gold, variants of uncertain significance [VUS]; VUS* marks prioritized VUS at FDR = 0.0058). Cancer types: BRCA, breast invasive carcinoma; KIRP, papillary renal cell carcinoma; LUAD, lung adenocarcinoma; PCPG, pheochromocytoma and paraganglioma; PRAD, prostate adenocarcinoma; SARC, sarcoma; SKCM, skin cutaneous melanoma; STAD, stomach adenocarcinoma; THCA, thyroid carcinoma; UCEC, uterine corpus endometrial carcinoma. See also Figures S6 and S8 and Table S7.

Where a truncating variant is located in the gene matters (Figure 6C; Tables S7H–I). Variants predicted to escape NMD, because they lie close to the start codon or at the 3’ end of the transcript^29,10^, leave more mRNA than variants subject to NMD, in dominant genes (+0.98 SD; p = 2.3e-7) and in recessive-class genes (+1.02 SD; p = 2.5e-8). The two most frequent *BRCA1* alleles in the cohort, the founder variants c.5266dup and c.68_69del, are both predicted to escape and do not lower *BRCA1* mRNA (−0.07 and +0.80 SD), although 88% of tumors with an escaping *BRCA1* allele have LOH.

Protein measurements add what RNA misses (Figure 6D; Tables S7J–K). On reverse-phase protein arrays (RPPA)^30^, P/LP carriers have less of the encoded protein for *ATM*, *CHEK2*, *MSH2*, and *MSH6* (4 of 10 genes tested; FDR < 0.05). Pathogenic missense variants, which leave mRNA largely unchanged, reduce protein in *MSH2* (−1.93 SD) and *CHEK2* (−1.35 SD). The known dependence of MSH6 on its partner MSH2 is visible as well: germline *MSH2* variants reduce MSH6 protein (−1.78 SD; n = 10), whereas *MSH6* variants leave MSH2 unchanged (−0.11 SD; n = 11). Among 17 recurrent prioritized VUS, two reduce protein at FDR < 0.05, *CHEK2* p.R474H and *ATM* p.R2912G. They are candidates for functional follow-up, not reclassifications.

Protein structure explains part of the missense effect (Figure 7A; Tables S7O–P). Across 30 proteins with an AlphaFold or experimental structure^31,32^, missense variants with a high AlphaMissense score lower protein abundance when they lie in the buried core (−0.65 SD; 67 variants) but not at the surface (+0.09 SD) or in disordered regions (+0.35 SD). The difference holds after adjusting for copy number, purity, and gene (−0.84 SD; p = 0.0078). Mass-spectrometry data for 225 breast, ovarian, and colorectal tumors from CPTAC^33,34,35^ provide further evidence. Protein abundance was standardized within each of the three cancer types before they were pooled, so every carrier is compared with tumors of the same cancer type. Carriers of P/LP variants in dominant genes have less of the encoded protein (−0.74 SD; n = 9; Figure 7B; Table S7Q), and so do the *NBN* carriers with data (n = 3), all of whom have a gained 8q21. These protein data cover few carriers and are supporting, not conclusive. The main tumor results are similar when the largest sequencing center is compared with all others (Figure S8; Note S5).

**Figure 7.**
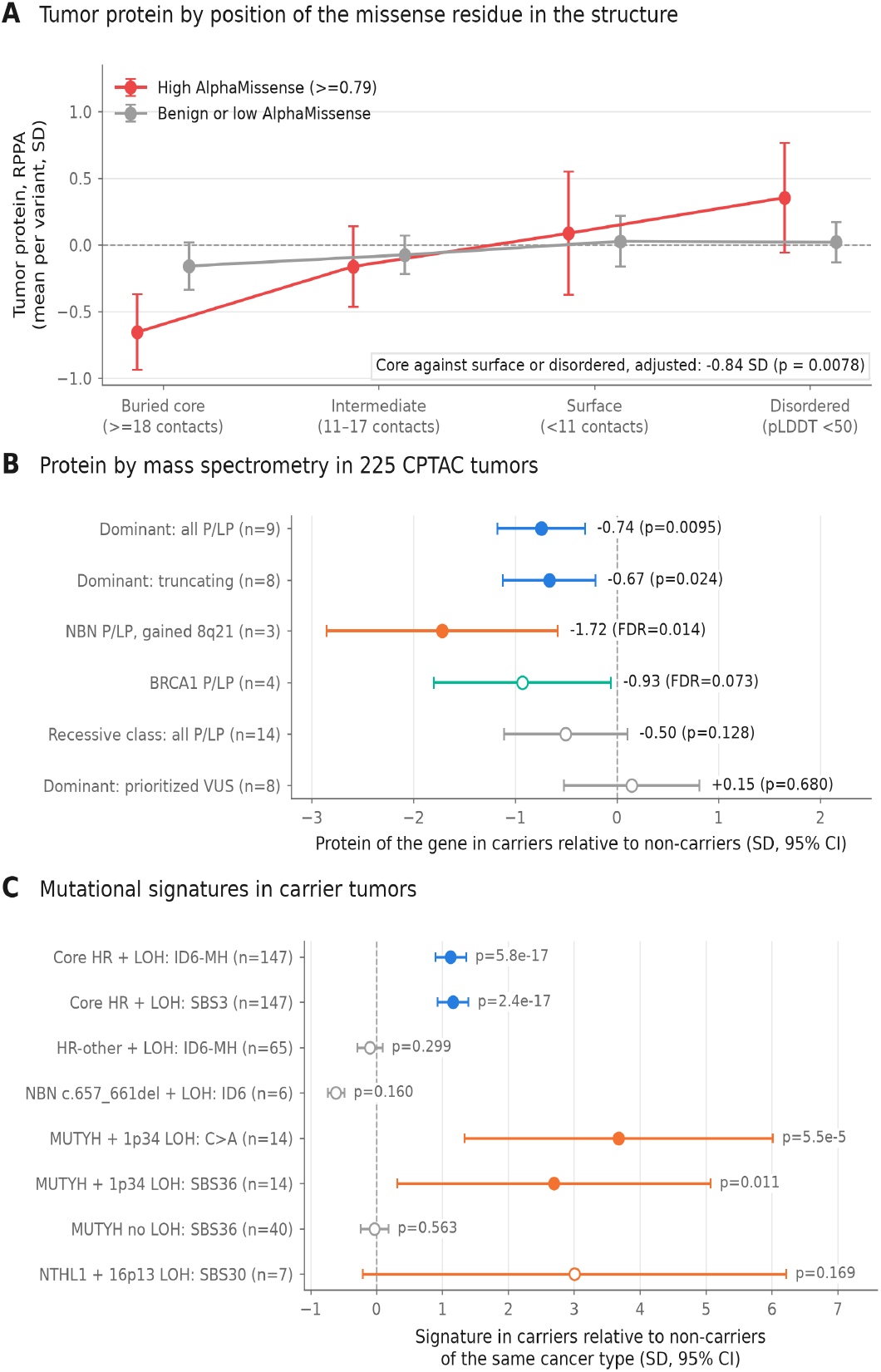
Protein structure, mass-spectrometry proteomics, and mutational signatures. Protein levels and signatures are in standard deviations (SD) within cancer type, and carriers are compared with non-carrier tumors of the same cancer type. (A) Protein on reverse-phase protein arrays (RPPA; mean per variant, 95% confidence intervals) for carriers of missense variants with a high AlphaMissense pathogenicity score (at least 0.792; red) and of benign or low-scoring missense variants (gray), by the position of the changed residue in the protein structure, across 30 proteins. Buried core, intermediate, and surface are defined by the number of neighboring residues within 10 Å (contacts); disordered residues have an AlphaFold confidence (pLDDT) below 50. The contrast between core and surface or disordered residues, adjusted for copy number, purity, and gene with standard errors clustered by variant, is -0.84 SD (p = 0.0078). (B) Mass-spectrometry abundance of the encoded protein in carriers relative to non-carriers, in 225 breast, ovarian, and colorectal tumors of TCGA patients with data from the Clinical Proteomic Tumor Analysis Consortium (CPTAC; 157 proteins; 95% confidence intervals; filled circles at p < 0.05 for a class or at a false discovery rate [FDR] below 0.05 for a gene). Rows are carriers of pathogenic or likely pathogenic (P/LP) variants or of prioritized variants of uncertain significance (VUS) in dominant or recessive-class genes; n is the number of carriers and is small. The 3 *NBN* carriers all have a gained 8q21, the chromosome band of *NBN* (total copy number 3 to 5). (C) Mutational signatures in carrier tumors relative to non-carrier tumors of the same cancer type (95% confidence intervals; filled circles at p < 0.05; n, carrier tumors). In the first three rows, each carrier tumor with loss of heterozygosity at the gene (LOH) is compared with non-carrier tumors of the same cancer type that also have LOH at that locus, and the differences are pooled over cancer types. The other rows are differences between carriers and non-carriers of the cancer types in which carriers occur, adjusted for cancer type and purity, with p values from exact Mann-Whitney tests. Core HR, *BRCA1*, *BRCA2*, *PALB2*, *RAD51C*, *RAD51D*, and *BRIP1*; HR-other, *ATM*, *CHEK2*, *NBN*, *FANCA*, and *FANCM*; ID6-MH, microhomology deletions (the pattern of indel signature ID6); SBS3, the substitution signature of homologous recombination deficiency; C>A, the share of C-to-A substitutions; SBS36 and SBS30, the substitution signatures of *MUTYH* and *NTHL1* deficiency; 1p34 and 16p13, the chromosome bands of *MUTYH* and *NTHL1*. See also Figure S3 and Tables S6 and S7.

### Homologous recombination deficiency requires a second hit, and other repair pathways differ

We then asked whether carrier tumors show the phenotype expected of the affected repair pathway, and whether that depends on the second hit. Tumors of carriers of six core homologous recombination (HR) genes (*BRCA1*, *BRCA2*, *PALB2*, *RAD51C*, *RAD51D*, and *BRIP1*) have HR deficiency (HRD) scores^36,37^ that are 0.82 SD higher than other tumors of the same type (n = 249). Whether this depends on a second hit cannot be read off directly, because the HRD score itself counts LOH segments: any tumor with LOH at *BRCA1* or *BRCA2* scores higher, carrier or not. We therefore compared each carrier tumor with non-carrier tumors of the same type that have the same LOH status at the same locus (Figure 5E). LOH is called from the allele-specific copy number of the tumor and not from the germline variant, so it is defined in every tumor: a non-carrier tumor has LOH at a locus when one of its two parental copies is absent there, whether through deletion, copy-neutral loss, or loss with gain of the retained copy. Carrier tumors with LOH have an HRD score 1.07 SD above that of matched non-carrier tumors with LOH (standard error 0.07; n = 151). Carrier tumors without LOH do not differ from their matched non-carrier tumors (0.07 SD; p = 0.52; n = 98). They make up 39% of evaluable carriers, so a germline variant in a core HR gene does not by itself mean an HR-deficient tumor. For five other repair genes that are often grouped with HR (*ATM*, *CHEK2*, *NBN*, *FANCA*, and *FANCM*), the matched difference in HRD score with LOH is 0.10 SD (p = 0.35; n = 66). An unmatched analysis would have given these genes an HRD phenotype that belongs to background LOH.

Mutational signatures, which do not depend on copy number, show the same trends (Figure 7C; Tables S6F–G). They are analyzed like the HRD score: each signature is standardized within cancer type, each carrier tumor is compared with non-carrier tumors of the same cancer type and the same LOH status, and the differences are pooled over cancer types. Core HR carriers with LOH have more microhomology deletions (signature ID6; +1.13 SD) and more of the HR-deficiency substitution signature SBS3 (+1.16 SD)^38^, and carriers of the five other genes with LOH do not (−0.10 SD; p = 0.299). Core HR carriers without detected LOH keep a smaller ID6 excess (+0.46 SD; p = 0.0016), and it is possible that some of them have a second hit that copy-number segments miss.

Signatures also show second hits in base-excision repair genes; here carriers are compared with non-carriers of the cancer types in which carriers occur, with adjustment for cancer type. Heterozygous *MUTYH* carriers without LOH have no excess of the *MUTYH* signature SBS36 (p = 0.563). In the 14 carriers whose tumor lost the other copy, C>A substitutions make up 27.6% of mutations against a background of 7.4% (p = 5.5e-5). *MBD4* carriers with LOH show the corresponding excess of CpG>T substitutions (n = 3; p = 0.015), and for *NTHL1* the evidence is inconclusive (Note S6). A heterozygous carrier of a recessive gene can thus develop a repair-deficient tumor through somatic loss of the other copy, as reported before for *MUTYH*^39,40^, even though such carriers are no more frequent among patients with cancer than in the population reference.

Mismatch repair (MMR) carriers reach the second hit by a different route. Their tumors have a higher mutation burden (0.56 SD above other tumors of the same type; n = 48), and this pattern holds for the 40 tumors without LOH (0.60 SD above matched non-carrier tumors; p = 0.019); only 8 have LOH. Among carriers of the four MMR genes (*MLH1*, *MSH2*, *MSH6*, and *PMS2*) without LOH, 7 tumors have a somatic mutation in the germline gene and 2 have *MLH1* promoter methylation, and all 9 are microsatellite unstable (Table S6G). *MLH1* methylation is a second hit only when the germline variant is in *MLH1*; in carriers of the other genes it is a separate somatic cause of MMR deficiency. MSK-IMPACT shows the same dependence: 80.0% of MMR carriers with a second hit are microsatellite unstable (64/80), against 3.1% of those without (1/32; p = 9.4e-15; Table S8O).

For clinical associations, carriers of six genes (*BRCA1*, *NF1*, *VHL*, *RET*, *FH*, and *BRCA2*) are diagnosed younger than non-carriers with the same cancer, by 4.1 years for *BRCA2* up to 17.0 years for *VHL* (FDR < 0.05 among 32 genes tested; Figure S5C; Table S6C). Survival and immune signatures do not differ after correction for multiple testing, and associations with molecular subtype and with somatic driver mutations are described in Note S6 (Figures S3B and S5B; Tables S6D and S6H–K).

### Tumor LOH alone is weak evidence for classifying a variant

P/LP alleles as a group show LOH enrichment and VUS do not, so a second hit in the tumor looks like evidence that an uncertain variant is pathogenic. ClinGen did not endorse this in 2018 because the strength of the evidence had not been measured^23^. We measured it on the ACMG/AMP scale, on which a likelihood ratio (LR) of 2.08 is supporting and 4.33 is moderate evidence^8,41^.

We first scored four lines of evidence per variant: more carriers than gnomAD predicts, tumor LOH, altered expression, and a somatic mutation in the same gene. We compared pathogenic variants with a benign-like reference of rare missense VUS that REVEL predicts to be benign. Two or more lines are present for 30.5% of 554 pathogenic variants and 5.4% of 1,866 benign-like variants, translating to an LR of 5.7 (95% confidence interval 4.5 to 7.2), which would be moderate evidence. Four adjustments remove most of it (Figure 8A; Note S7). Comparing missense with missense gives 4.2 (2.6 to 6.2); this step is needed because 79% of the pathogenic variants are truncating and lower mRNA whether or not the tumor selects for them. Restricting to variants seen in a single carrier, the usual situation for a VUS, gives 1.7 (0.6 to 3.0). Comparing within genes gives 2.2 (1.2 to 3.5), and 1.4 (0.6 to 2.6) once the frequency line is left out, which is partly circular because rarity is already used in the classification. For a missense variant in a single carrier compared within its gene, the LR is 1.0 (0.3 to 2.0), which is no evidence.

**Figure 8.**
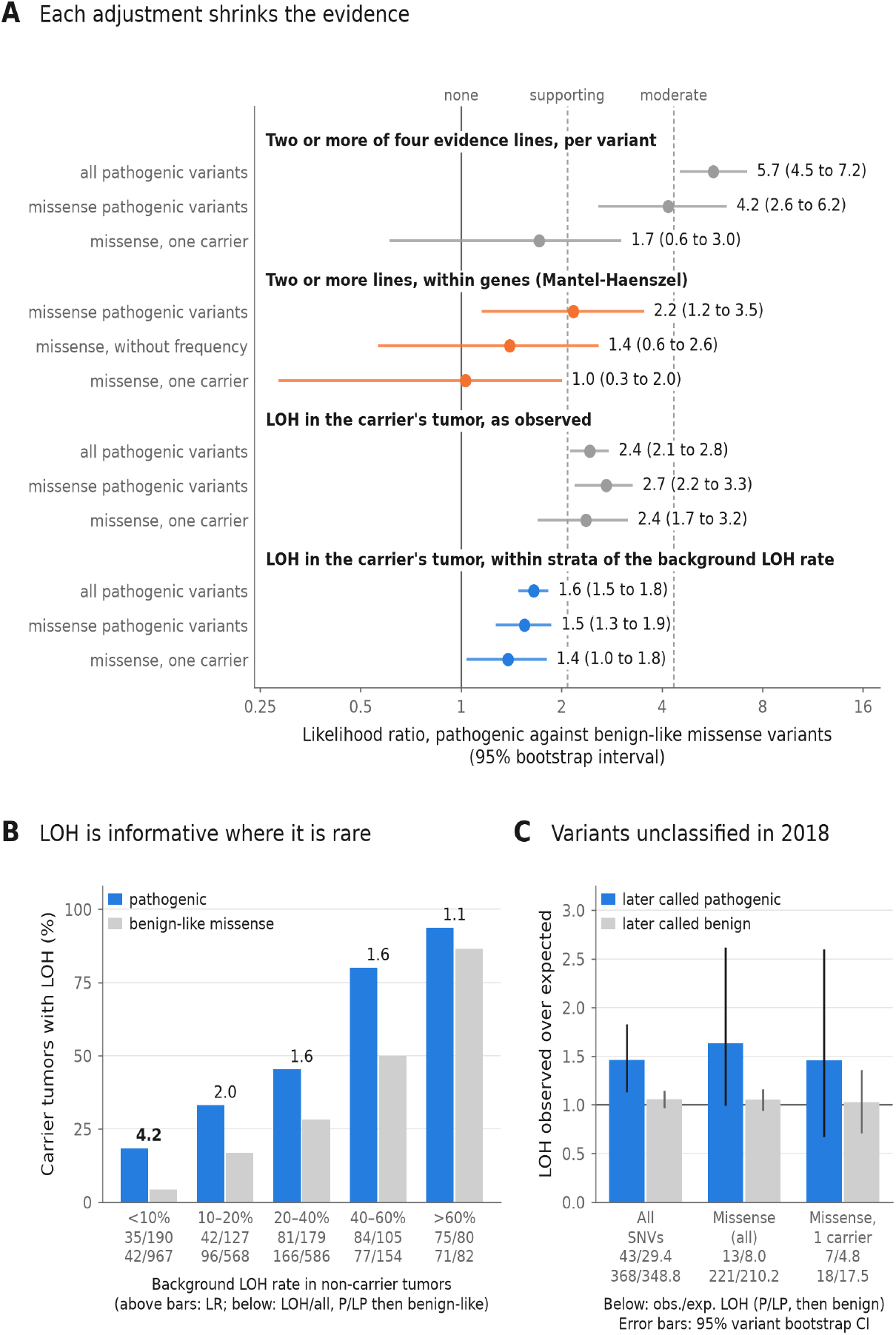
Tumor LOH as evidence for variant classification in TCGA. A likelihood ratio (LR) says how much more often a finding is seen with pathogenic than with benign-like variants; 1 means that the finding carries no information. Benign-like variants are rare missense variants of uncertain significance that the REVEL score predicts to be benign. LOH, loss of heterozygosity (the tumor has lost one of the two parental copies of the locus). (A) LRs after four successive adjustments: two or more of four evidence lines per variant (more carriers than gnomAD predicts, tumor LOH, altered expression, and a somatic mutation in the gene; top block), the same compared within genes by the Mantel-Haenszel method (second block), LOH in the carrier’s tumor as observed (third block), and LOH within five strata of the background LOH rate of the locus (bottom block). Rows marked “one carrier” use variants seen in a single patient, and the row “without frequency” leaves out the first evidence line. Dashed lines mark the ACMG/AMP thresholds for supporting (2.08) and moderate (4.33) pathogenic evidence. (B) Percentage of carrier tumors with LOH for pathogenic and benign-like missense variants, in five strata of the background LOH rate, which is the share of non-carrier tumors of the same cancer type with LOH at that locus. Numbers above the bars are the LR of the stratum; numbers below are tumors with LOH over all tumors, for pathogenic or likely pathogenic (P/LP) and then for benign-like variants. (C) Observed over expected tumor LOH (95% bootstrap intervals over variants) for variants that were unclassified in ClinVar in January 2018, by whether they were classified as pathogenic or benign by November 2026. The expectation is the LOH rate of non-carrier tumors of the same cancer type at the same locus; counts below the bars are observed over expected tumors with LOH (later pathogenic above, later benign below). SNVs, single-nucleotide variants. See also Figure S9 and Table S8.

The fourth adjustment, for genomic position and cancer type, matters most for LOH itself. Counting each carrier tumor once, LOH is present in 46.5% of 681 tumors with a pathogenic variant and 19.2% of 2,357 tumors with a benign-like variant (LR 2.4). But pathogenic variants cluster in genes such as *BRCA1* whose genomic locus is lost in most ovarian tumors whatever the germline status: the average background LOH rate is 29.5% for the pathogenic set and 18.1% for the benign-like set. Within five strata of background rate, the LR is 1.6 (1.5 to 1.8) for all pathogenic variants, 1.5 (1.3 to 1.9) for missense variants, and 1.4 (1.0 to 1.8) for missense variants in a single carrier, all below the supporting threshold. By stratum, the LR is 4.2 where fewer than 10% of non-carrier tumors have LOH, 2.0 at 10% to 20%, 1.6 at 20% to 40%, 1.6 at 40% to 60%, and 1.1 above 60% (Figure 8B). Tumor LOH is informative only where tumors rarely lose a copy of that gene by chance.

Two independent checks agree. The first uses variants that were unclassified in ClinVar in January 2018 and classified by November 2026 (96 pathogenic, 778 benign). Tumors with a later-pathogenic variant show 1.5-fold LOH enrichment and tumors with a later-benign variant 1.1-fold (Figure 8C), and within genes the four-line score does not predict the later label (odds ratio 1.51 per line, 0.92 to 2.49). The second uses experimental functional scores from MaveDB for 450 missense variants in nine genes^42,43^; the score shows no association with them (p = 0.29; Figures S9C–D; Table S8F). Of 6,234 VUS with carriers, 407 have two or more lines (Table S8G). Given this calibration, such flags are not grounds for reclassification.

### The lost allele and the tumor context strengthen classification

Two additions make the LOH evidence stronger in variant classification (Figure 9).

**Figure 9.**
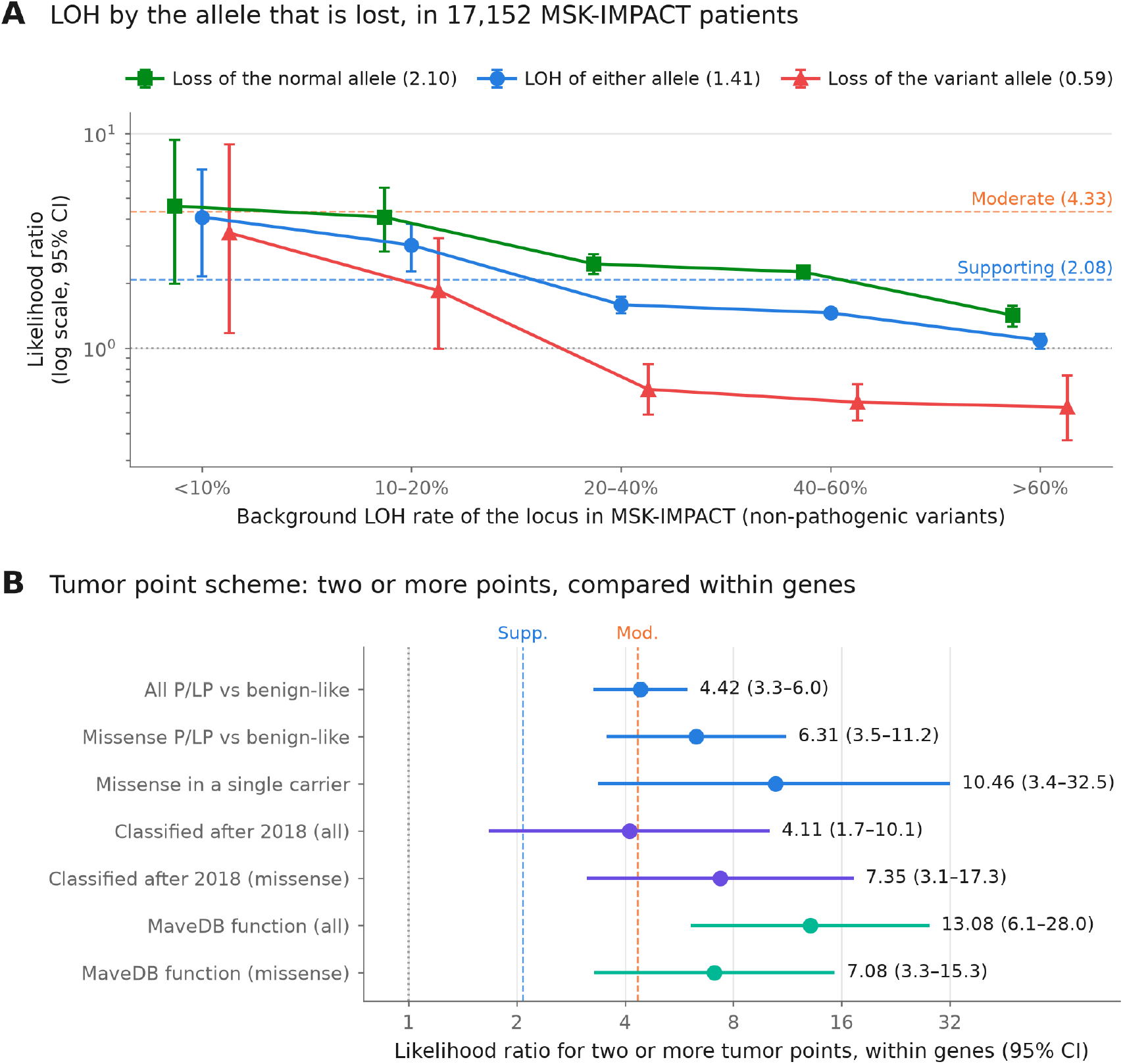
Allele-specific LOH in MSK-IMPACT and the tumor point scheme. A likelihood ratio (LR) says how much more often a finding is seen with pathogenic than with benign-like variants; dashed lines mark the ACMG/AMP thresholds for supporting (Supp., 2.08) and moderate (Mod., 4.33) evidence. LOH, loss of heterozygosity. (A) LRs in MSK-IMPACT, a clinical sequencing cohort of Memorial Sloan Kettering Cancer Center (497,003 germline variant observations in 17,152 patients; log scale, 95% confidence intervals), by the background LOH rate of the locus among tumors with non-pathogenic variants, for loss of the normal allele (green), LOH of either allele (blue), and loss of the variant allele (red). The figure key gives the pooled estimates (2.10, 1.41, and 0.59), which are Mantel-Haenszel LRs stratified by gene and cancer type, so that variants are compared within the same gene and cancer type. (B) LRs for two or more points of the tumor point scheme, which combines LOH, tumor phenotype, and protein level of a carrier tumor (Methods), pooled within genes (Mantel-Haenszel, 95% confidence intervals): pathogenic or likely pathogenic (P/LP) against benign-like variants in TCGA (blue), variants classified in ClinVar after 2018 (purple), and variants with abnormal against normal function in the functional assays of MaveDB (teal). See also Figure S7 and Table S8.

The first is knowing which allele was lost in LOH. In MSK-IMPACT (497,003 germline variant observations)^20^, LOH of either allele reproduces the weak TCGA result, with an LR of 1.41 (1.35 to 1.47) after stratifying by gene and cancer type (Figure 9A; Table S8L). Requiring loss of the normal allele raises the LR to 2.10 (1.99 to 2.23), which is at the supporting threshold, and loss of the variant allele itself points toward benign (0.59; 0.51 to 0.68). The gain is clearest where background LOH is between 20% and 60%: there, loss of the normal allele has LRs of 2.47 and 2.26 in the two strata, above the supporting threshold, whereas LOH of either allele does not reach it. Where background LOH is below 20%, loss of the normal allele has LRs of 4.59 and 4.07, but these two strata hold only 26 and 65 tumors with a pathogenic variant, and below 10% the three measures do not separate. Where background LOH exceeds 60%, even loss of the normal allele stays below the supporting threshold (1.42).

The second is reading LOH in its context. We turned the calibrated results into a point scheme on the ACMG/AMP points scale^9^ (Table S8I; Note S7). A tumor adds 2 points for a core HR gene with locus LOH and an HR-deficiency signature or a high HRD score (LR 6.85 with the signature) or for an MMR gene with microsatellite instability or an MMR signature (LR 5.47). It adds 1 point for LOH where background LOH is below 20% (LR 4.32 where it is below 10%) and 1 point for reduced protein with a missense variant (LR 3.30), and it subtracts 1 point for a core HR tumor with neither LOH nor an HR-deficiency phenotype. Promoter methylation of the same gene in the tumor cancels the points for LOH and pathway phenotype, because it explains them without the germline variant. Compared within genes, which is the comparison that removed the four-line score, two or more points give an LR of 6.31 (3.55 to 11.22) for pathogenic missense variants, 10.46 (3.37 to 32.50) for those in a single carrier, 7.35 (3.13 to 17.28) for missense variants classified after 2018, and 7.08 (3.28 to 15.30) for missense variants with abnormal function in MaveDB (Figure 9B; Table S8J). These point estimates are in the moderate range, but the intervals are wide, and the LR is lower when variants of all types that were classified after 2018 are used (4.11; 1.67 to 10.10). Few variants reach two points; the weights were derived in this cohort, and the scheme has not been tested prospectively, so we present it as a proposal for testing.

Newer resources also narrow the missense classification gap of the automated engine. A second classification track that adds gene-specific rules of ClinGen variant curation expert panels, calibrated AlphaMissense scores^44,45^, and functional scores from MaveDB assays^42,41,46^ raises the sensitivity for pathogenic missense variants from 12.2% to 50.9% and leaves the carrier excess and the tumor LOH enrichment nearly unchanged (Figure S7B–C; Note S1; Tables S2G–J). Its benchmark is not fully independent of ClinVar, however, and tumors with a VUS that it moves to likely pathogenic show no LOH enrichment, so we keep the primary classification for all results and release the track as Data S2.

To make background rates available, we computed LOH frequencies for 17,402 genes in 33 cancer types (551,804 gene-cancer pairs). Among panel genes, 69.2% of gene-cancer pairs have background LOH below 20%, where LOH of either allele carries some weight, and 4.3% exceed 60%, where even loss of the normal allele stays below supporting strength (Data S3). The atlas, the enriched variant catalog, and a research-use calculator for these points are available in a web portal (Data and code availability).

## Discussion

This reanalysis of the PanCanAtlas germline calls with current classification rules and a population reference updates the main estimates of the 2018 study. Among adults with cancer, 6.8% carry a pathogenic allele in a dominant predisposition gene, compared with 4.2% expected in a population with the same ancestry proportions, and the difference is concentrated in 17 genes. These findings have three implications.

First, variant classification is not static, and a pathogenic variant is not always a cancer-predisposition allele. Most of the 2018 catalog remains valid (77% of its pathogenic calls are still pathogenic), but 38% of the current P/LP carrier alleles in dominant genes were absent from the 2018 classification. More than half of the 2018 prioritized VUS are now P/LP, yet 84% of those are carrier alleles for recessive conditions, as are about a fifth of the pathogenic calls that were retained. A pathogenicity tier does not contain the mode of inheritance of a gene or its disease mechanism, so a heterozygous P/LP allele in a recessive-class gene should be counted as a carrier state and not as dominant predisposition.

Second, most of a carrier rate does not reflect deterministic cancer predisposition: about six in ten carriers are expected from population rates alone. Across gene lists and classification tracks, the raw carrier rate ranges from 5.5% to 12.4%, whereas the calibrated excess remains between 2.3 and 2.9 per 100. A carrier rate should therefore be reported against a population expectation computed with the same rules. The interpretation of a positive result also depends on the gene: in the 17 genes that account for the excess, 62% of carriers are in excess of the reference population, whereas *BRIP1*, *PMS2*, and *LZTR1* show no clear excess in this cohort. The excess is a lower bound on inherited risk, because penetrance is incomplete and the TCGA call set is slightly less sensitive than gnomAD.

Third, tumor data address two distinct questions with classification reliability and variant causality. The first is biological: whether a known pathogenic variant contributed to a given tumor. Here the tumor is informative, because second hits are specific to pathogenic alleles of dominant genes and depend on tissue. For the core HR genes, the second hit determines the phenotype: carrier tumors with locus LOH have an HRD score 1.07 SD above matched tumors, whereas the 39% without LOH do not differ from non-carrier tumors, which extends earlier findings^22,19^. Tumor zygosity and the HRD phenotype therefore indicate whether a carrier’s tumor is HR-deficient, which the germline result alone does not; whether this affects the response to PARP inhibitors^1,2,3^ cannot be determined from these data.

The second question is diagnostic: whether a tumor finding helps to classify a VUS. Here the tumor is much less informative than the group-level enrichment suggests, because classification compares a variant with a benign variant at the same locus, and LOH carries little information at loci that tumors frequently lose by chance. With successive adjustments, the LR of the four-line score decreased from 5.7 to 1.0 for a missense variant in a single carrier, and that of LOH alone fell below the supporting threshold (1.4). These results quantify the caution that ClinGen expressed in 2018^23^ and show what adds value: the background LOH rate of the gene in the cancer type, the identity of the lost allele, and a matching tumor phenotype. Tumor LOH alone should not be used as evidence of pathogenicity for a VUS unless the locus is rarely lost in that cancer type or other tumor evidence is concordant. The point scheme built from these elements reached LRs in the moderate range within genes, but it rests on few variants and needs prospective testing.

Joint variant calling of cases and unaffected individuals, as in biobanks linked to cancer registries, would replace the population reference with a direct comparison, and allele-specific copy number in every tumor would identify the lost copy.

### Limitations of the study

First, the call set is the 2018 TCGA germline release, which was aligned to GRCh37 and merged from several callers in a way that records only carriers, so carrier frequencies are lower bounds. Structural variants were not analyzed, variants were evaluated on MANE transcripts only, and the 3.7% of P/LP carrier calls at multi-allelic sites with alleles of different tiers were excluded because genotype allele indices were not reliably kept. Alleles above a population frequency of 0.5%, including the founder alleles *BRCA2* c.5946delT and *CHEK2* c.1100delC, are outside the primary count (Note S2; Table S3).

Second, TCGA and gnomAD were sequenced, called, and filtered separately, so gnomAD is a population reference and not a matched control group, and one calibration factor cannot remove every technical difference. The recessive class behind that factor is not a true negative control, because heterozygous carriers of some of its genes may be at a slightly raised risk. Residual differences vary by gene, sequencing center, preparation of the normal DNA, and ancestry, with no excess among East Asian cases (Notes S2 and S3). gnomAD v4.1 has no non-cancer subset. For the 29% of dominant-gene carriers whose allele is absent from gnomAD, calibration assumes that the recessive-class genes give the right background rate of novel alleles. Somatic mosaic variants at high allele fraction in blood normals cannot be excluded without a second normal tissue.

Third, the dominant gene set was refined after a first analysis (Note S8), and results under both sets are reported. The gene rule depends on ClinGen cancer panels and so leaves out established genes that those panels have not curated as dominant, such as *HOXB13*. Alleles added relative to 2018 were not reviewed on reads, and the automated engine uses no functional, segregation, or phenotype data, so it has low sensitivity for missense variants. The ClinVar track is not independent of TCGA, because some ClinVar submissions cite TCGA; with the engine alone the excess is 2.1 raw and 2.3 calibrated per 100.

Fourth, each tumor analysis uses one tumor sample per patient. LOH comes from copy-number segments, which do not say which allele was lost and can miss subclonal LOH; somatic mutations in the same gene were not phased with the germline variant; and baselines are not adjusted continuously for purity. RPPA covers 20 panel genes and mass spectrometry three cancer types, and several variant-level observations (*NBN* c.657_661del, *MBD4*, and the protein-reducing VUS) rest on few tumors. The benign-like reference is defined by a computational score and may contain a few pathogenic variants. The tumor point scheme was derived and tested in the same cohort, apart from the benchmarks on variants classified after 2018 and on functional assays, and both TCGA and MSK-IMPACT over-represent adults of European ancestry treated at large centers. None of the results reported here constitutes a clinical variant classification.

## Data and code availability

- The TCGA PanCanAtlas germline calls are controlled-access data (dbGaP accession phs000178), available to authorized researchers through the Genomic Data Commons. Authorized users can build the per-patient 2026 companion table (PCA_pathVar_2026_v2.tsv.gz) locally with scripts/build_gdc_case_catalog_2026.sh. All other datasets are public and are listed in the Data sources and software table in Methods.
- All analysis code, unit tests, the analysis plan written before carrier-level results were inspected, the full code-review record, and the web atlas with its research-use tumor-evidence calculator (portal/) are archived at Zenodo (https://doi.org/10.5281/zenodo.24972888) as well as GitHub (https://github.com/Huang-lab/PanCanAtlasGermline2026). The aggregate result tables behind every figure and statistic are deposited with the code and contain no patient identifiers. They include the de-identified catalog of 2,598 alleles (Data S1), the variant atlas with the annotations of the updated missense track (Data S2), the lookup table of background LOH for panel genes (Data S3), and the atlas of background LOH for 17,402 genes in 33 cancer types (results/catalog/tcga_exomewide_loh_background_atlas_2026.tsv.gz).

## Data Availability

The TCGA PanCanAtlas germline calls are controlled-access data (dbGaP accession phs000178), available to authorized researchers through the Genomic Data Commons. Authorized users can build the per-patient 2026 companion table (PCA_pathVar_2026_v2.tsv.gz) locally with scripts/build_gdc_case_catalog_2026.sh. All other datasets are public and are listed in the Data sources and software table in Methods.
All analysis code, unit tests, the analysis plan written before carrier-level results were inspected, the full code-review record, and the web atlas with its research-use tumor-evidence calculator (portal/) are archived at Zenodo (https://doi.org/10.5281/zenodo.24972888) as well as GitHub (https://github.com/Huang-lab/PanCanAtlasGermline2026). The aggregate result tables behind every figure and statistic are deposited with the code and contain no patient identifiers. They include the de-identified catalog of 2,598 alleles (Data S1), the variant atlas with the annotations of the updated missense track (Data S2), the lookup table of background LOH for panel genes (Data S3), and the atlas of background LOH for 17,402 genes in 33 cancer types (results/catalog/tcga_exomewide_loh_background_atlas_2026.tsv.gz).

https://doi.org/10.5281/zenodo.24972888

https://github.com/Huang-lab/PanCanAtlasGermline2026

## Acknowledgments

The author wishes to acknowledge The Cancer Genome Atlas (TCGA) Research Network and its participating patients and families, who generously contributed the data; the results published here are based upon data generated by the TCGA Research Network. The content is solely the responsibility of the author and does not necessarily represent the official views of the National Institutes of Health. This work was supported by NIH NIGMS 2R35GM138113, NIH NIA/NHGRI UG3AG105083, and ACS RSG-22-115-01-DMC to K.H.

## Author contributions

K.H. conceived and designed the study, conducted the analyses, and wrote the manuscript.

## Figure legends

In this version each main figure and its legend are printed in the text, after the paragraph that first cites the figure; the supplemental figures sit with their legends in the Supplemental information.

## Methods

### Data sources and software

| **Resource or tool** | **Source** | **Identifier or URL** |
|---|---|---|
| **Datasets** |  |  |
| PanCanAtlas germline calls, release 1.1 (controlled access) | Genomic Data Commons; Huang et al.<sup>6</sup> | dbGaP phs000178; GDC file 0fbc9ce6-aed8-4bc6-a24f-9cf8229654a1 |
| Prioritized variants from the 2018 study (controlled access) | Genomic Data Commons; Huang et al.<sup>6</sup> | GDC file 180e1bc6-22f0-424b-8a21-305c08af22a7 |
| TCGA Clinical Data Resource | Liu et al.<sup>50</sup> | GDC PanCanAtlas publication page |
| Genetic ancestry calls and exome principal components | Carrot-Zhang et al.<sup>51</sup> | GDC CCG-AIM-2020 |
| ABSOLUTE tumor purity, ploidy, and allele-specific copy-number segments | Carter et al.; Taylor et al.<sup>52,53</sup> | GDC PanCanAtlas publication page |
| MC3 somatic mutations v0.2.8 | Ellrott et al.<sup>54</sup> | GDC PanCanAtlas publication page |
| Batch-corrected RNA-seq expression (EB++) | Hoadley et al.<sup>55</sup> | GDC PanCanAtlas publication page |
| Batch-normalized reverse-phase protein array (RPPA) expression | Akbani et al.; Hoadley et al.<sup>30,55</sup> | GDC PanCanAtlas publication page (TCGA-RPPA-pancan-clean.txt) |
| Homologous recombination deficiency (HRD) scores | Knijnenburg et al.<sup>37</sup> | GDC PanCan-DDR-2018 |
| Somatic mutation load | Thorsson et al.<sup>56</sup> | GDC panimmune |
| ClinVar releases of 2026-11-22 and 2018-01-28 | NCBI; Landrum et al.<sup>12</sup> | https://ftp.ncbi.nlm.nih.gov/pub/clinvar/ |
| gnomAD v4.1 exomes | Genome Aggregation Database<sup>15</sup> | https://gnomad.broadinstitute.org |
| Ensembl release 115 gene annotation (GFF3) with MANE Select transcripts | Ensembl; Morales et al.<sup>16</sup> | https://ftp.ensembl.org/pub/release-115/gff3/homo_sapiens/ |
| GRCh37-to-GRCh38 liftover chains: Ensembl assembly mapping (primary) and UCSC hg19ToHg38 (fallback in 17q12) | Ensembl; UCSC Genome Browser | https://hgdownload.soe.ucsc.edu/goldenPath/hg19/liftOver/ |
| ClinGen gene-disease validity exports (2026-10-11 and 2026-11-26) | ClinGen; Strande et al.<sup>13</sup> | https://search.clinicalgenome.org/kb/gene-validity |
| MaveDB functional assay score sets (nine genes for the calibration of tumor evidence; 21 assays in 17 genes, 151,467 variants, for the updated missense track) | Esposito et al.; Brnich et al.; Matreyek et al.<sup>42,41,46</sup> | https://api.mavedb.org (accessions in Table S2J) |
| AlphaMissense hg38 missense predictions (panel extract) | Cheng et al.; Bergquist et al.<sup>44,45</sup> | Google Cloud Storage (dm_alphamissense/AlphaMissense_hg38.tsv.gz) |
| AlphaFold DB structures (model version 6 of August 2025) and RCSB PDB experimental structures (ATM 7NI4, BRCA2 1MIU), 30 proteins in all | Jumper et al.; Varadi et al.<sup>31,32</sup>; RCSB PDB | https://alphafold.ebi.ac.uk ; https://www.rcsb.org |
| COSMIC v3.4 GRCh37 single-base substitution reference signatures | Alexandrov et al.<sup>38</sup> | https://cancer.sanger.ac.uk/signatures/ |
| PanCanAtlas promoter methylation and deep deletions of DNA-repair genes, molecular subtypes, and 160 immune signatures | Knijnenburg et al.; Hoadley et al.; Thorsson et al.<sup>37,55,56</sup> | GDC PanCanAtlas publication page |
| CPTAC mass-spectrometry proteomics of TCGA tumors (BRCA, OV, COADREAD; 225 tumors) | Mertins et al.; Zhang, H., et al.; Zhang, B., et al.<sup>33,34,35</sup> | cBioPortal REST API (brca_tcga, ov_tcga, coadread_tcga) |
| Replication cohort: MSK-IMPACT germline and somatic data of 17,152 patients (497,003 germline variant observations) | Srinivasan et al.<sup>20</sup> | https://github.com/taylor-lab/somatic-germline |
| Result tables, atlas of background LOH, enriched variant catalog, and web portal | This study | https://doi.org/10.5281/zenodo.24972888 |
| **Software and algorithms** |  |  |
| fastVEP 0.6.1 with built-in ACMG/AMP engine | Huang; Huang et al.<sup>24,25</sup> | https://github.com/Huang-lab/fastVEP |
| bcftools | Danecek et al.<sup>57</sup> | https://www.htslib.org |
| Python 3.12 with pandas 3.1.1, NumPy 2.5.5, SciPy 1.18.1<sup>58</sup>, statsmodels 0.15.0, lifelines 0.30.0, and matplotlib 3.11.2 | Python Software Foundation and package authors | https://www.python.org |
| Analysis code and automated tests | This study | https://doi.org/10.5281/zenodo.24972888 |

### Study cohort

We reanalyzed the 10,389 adult cases with 33 cancer types of TCGA PanCanAtlas germline release 1.1 (PCA.r1.TCGAbarcode.merge.tnSwapCorrected.10389.vcf.gz)^6^. Nine cases (three BRCA, two GBM, two LUSC, one LGG, and one STAD) are represented in that file by a primary tumor aliquot (TCGA sample type 01) instead of a normal sample. By their genotypes, five of the nine are tumor exomes and four have uncertain tumor-normal provenance. The 2018 published variant table used normal aliquots in all of its rows, including two of these nine cases, so the substitution happened when the released file was packaged and did not affect the 2018 analyses (Note S8). We removed all nine from the cohort and from every carrier table, which left 10,380 cases: 8,605 with a blood-derived normal, 1,766 with a solid-tissue normal, 5 with buccal cells, and 4 with bone marrow. Sex, age at diagnosis, cancer type, and survival came from the TCGA Clinical Data Resource^50^, and genetic ancestry calls and exome principal components from Carrot-Zhang et al.^51^; 78% of patients are of European genetic ancestry. Sex was a covariate in the models of age at diagnosis and survival and was not analyzed separately. All TCGA data were generated under TCGA consent and data-use policies, and the controlled-access germline files were used under approved dbGaP authorization.

### Data processing and variant classification

#### Genotype extraction

The 2018 germline call set merged calls of GATK HaplotypeCaller, VarScan 2, and Pindel from blood or adjacent normal exomes aligned to GRCh37. The merged file encodes non-carriers as missing genotypes and keeps INFO allele counts from one source record only, so we recomputed cohort allele counts, carrier counts, and zygosity from the sample genotypes with bcftools^57^. We excluded symbolic Pindel structural-variant records and alleles longer than about 100 bp, and carried forward sites with up to 200 alternate alleles in the cohort (about 1% allele frequency). By comparing merged genotypes with the 2018 read-count table, we found that genotype allele indices at multi-allelic records had not been remapped in the original per-sample merge. At a multi-allelic site we therefore assign a carrier only when every alternate allele of the record has the same final tier, mechanism eligibility, and rarity status; otherwise the genotype is ambiguous and is excluded. Of the 1,393 variants prioritized in 2018, 1,390 were found again in the same patient at the same position and 1,331 with the same allele; 58 of the other 59 are at multi-allelic records. For the direct reclassification of the 2018 catalog, we evaluated the alleles as listed in the 2018 supplementary table.

#### Liftover and annotation

Coordinates were lifted from GRCh37 to GRCh38 with the Ensembl assembly-mapping chain, accepting a lift only when the whole reference span mapped within one ungapped forward-strand block. Lifted reference alleles were checked against the GRCh38 reference, and insertions and deletions were left-aligned. The Ensembl chain omits a 3 Mb region on chromosome 17q12 (hg19 chr17:33,998,439-36,998,008; about 50 protein-coding genes, none on our panel); sites in that interval were lifted under the same rules with the UCSC hg19ToHg38 chain (29,119 alleles lifted, 27,600 kept after the reference check), and the UCSC chain was used nowhere else. Of 21.75 million alleles, 21.50 million (98.9%) lifted and passed the reference check, and 20.5 million had at most 200 cohort alleles and entered annotation. On a random sample of 30,000 single-nucleotide sites the coordinates were identical to CrossMap for all 29,584 sites that both lifted (CrossMap lifted 206 further sites that fail the reference check here, and 37 sites lifted here were not lifted by CrossMap).

Annotation used fastVEP 0.6.1^24^ with Ensembl release 115, with one consequence per allele and gene on the MANE Select or MANE Plus Clinical transcript^16^ where one exists (other isoforms of such genes are ignored) and otherwise on the Ensembl canonical transcript. When a variant overlapped several genes, we kept the transcript entry that qualifies the site as a candidate, with panel genes ahead of other genes. Annotations included ClinVar (2026-11-22), gnomAD v4.1 exome allele frequencies, REVEL^48^, SpliceAI^49^, ClinGen gene-disease validity, and gnomAD gene constraint.

#### Gene panel and dominant gene set

The full panel has 186 genes: the 152 genes of 2018; genes rated Definitive, Strong, or Moderate by four ClinGen cancer gene curation expert panels (Hereditary Cancer; Breast/Ovarian Cancer; Colon Cancer; and Childhood, Adolescent, and Young Adult Cancer Predisposition); cancer genes on the ACMG secondary-findings list^26,27^; and additional hereditary cancer genes (Table S1). From this panel we defined the dominant gene set, in which one heterozygous allele confers cancer risk, by three rules that are applied identically to the cases and to gnomAD:

1. **Gene rule**: a gene is in the dominant set if one of the four ClinGen cancer panels rates an autosomal dominant or semidominant cancer relationship as Definitive, Strong, or Moderate; if it is a cancer gene on the ACMG secondary-findings list that is reported for heterozygotes (which excludes recessive *MUTYH*); or if it is one of two documented exceptions rated Definitive dominant by another ClinGen panel (*NF1* and *ETV6*). X-linked genes are excluded.
2. **Inheritance class**: a gene whose only qualifying ClinGen cancer curation is autosomal recessive is in the recessive class, which serves as a comparison set for differences in variant calling and not as a true negative control (*HNF1A* is excluded, because its ClinGen curation for monogenic diabetes is autosomal dominant).
3. **Mechanism (allele) rule**: in genes that act through gain of function (*ALK*, *CDK4*, *EGFR*, *KIT*, *MET*, *PDGFRA*, *RET*, *PRSS1*, *RHBDF2*, *SAMD9*, *SAMD9L*, and *ELANE*), predicted loss-of-function variants do not count. In *POLE*, *POLD1*, and *EGFR*, only missense or in-frame variants in the functional domain count (exonuclease domain, residues 268–471 of POLE and 304–533 of POLD1^28^; kinase domain, residues 712–979 of EGFR). No small variant counts in *EPCAM* or *GREM1*, where predisposition requires a structural rearrangement (3’ deletion of *EPCAM* or upstream duplication of *GREM1*).

Variants that reach the P/LP tier but fail the mechanism rule get a separate off-mechanism tier and count neither as P/LP nor as VUS. The rules give 89 dominant genes and 54 recessive-class genes.

#### Variant classification

Each allele was scored by the fastVEP ACMG/AMP engine^25^, which implements the 2015 guidelines^7^ with the Bayesian point system and later ClinGen updates^8,9,10,11^, without using the variant’s own ClinVar classification. The final tier is P/LP if the engine calls the allele pathogenic or likely pathogenic, or if ClinVar holds a pathogenic or likely pathogenic assertion with at least two review stars and no conflict. A ClinVar benign or likely benign assertion with at least two stars overrides an engine P/LP call. ClinVar significance labels were read after removing modifier tags (risk factor, association, drug response, affects, other, and low penetrance), so that “Pathogenic/Likely pathogenic; low penetrance” counts as pathogenic. A variant is a prioritized VUS if the engine calls it VUS with at least one pathogenic criterion of moderate or higher strength (never when the engine calls it benign or likely benign), or if ClinVar holds a one-star P/LP assertion.

We ran the same engine and tier rules on all 908,872 genic PASS variants of panel genes in gnomAD v4.1 exomes. We benchmarked the sensitivity and specificity of the engine against ClinVar assertions with at least two stars by consequence class, with a sensitivity analysis that removes the criteria PS1 and PM5, which use ClinVar assertions for other variants at the same residue, and with a count of engine P/LP calls among ClinVar two-star VUS (Table S2). To find carrier alleles added relative to 2018, every quality-controlled, rare (maximum population allele frequency of 0.5% or less) P/LP carrier allele in a panel gene was matched to the 2018 table by patient barcode and GRCh37 allele (or by patient barcode and GRCh37 site for multi-allelic calls with consistent alleles). An allele that the 2018 table does not list for any patient counts as added (Table S2).

#### Updated missense track

As a benchmark that leaves the primary analysis unchanged, we built a second classification track and applied it to all gnomAD v4.1 panel variants and to TCGA carriers. It adds four elements to the engine. The first is AlphaMissense at the PP3/BP4 thresholds calibrated for ClinGen^44,45^. The second is allele-frequency cutoffs specific to 16 genes from ClinGen cancer variant curation expert panels (VCEPs), with reduced PVS1 strength for truncating variants predicted to escape NMD on the MANE transcript, and with PM2 applied in the same way to singleton observations in small populations for cases and gnomAD. The third is functional evidence (PS3/BS3) from 21 MaveDB assays in 17 genes (151,467 variants)^42,46^. Evidence strength per assay was set with the OddsPath method^41^ in five-fold cross-validation, so that no variant contributes to the thresholds applied to it, and was capped at strong (4 points). The fourth is summation of evidence on the points scale of the Bayesian ACMG/AMP framework^8,9^, with likely pathogenic at 6 or more points, likely benign at −1 to −3, and benign at −4 or fewer, as proposed for the forthcoming ACMG/AMP/CAP/ClinGen standard (SVC v4.0). We use this scale as a research framework and do not claim conformance with a final standard. A stricter version of the track removes PS1 and PM5 (Tables S2G–J).

#### Read-level quality control

Every carrier genotype required at least 5 reads supporting the alternate allele and at least 10 reads in total. Heterozygous genotypes required an alternate allele fraction between 0.30 and 0.70, or, between 0.70 and 0.80, a binomial test against 0.5 with p >= 1e-4 (which makes the rule monotonic in read depth). To remove systematic sequencing and mapping artifacts, we excluded any allele carried by five or more deduplicated non-tumor samples whose median heterozygous allele fraction was outside 0.38 to 0.62. The union VCF can hold duplicate records for one allele in one sample; carrier tables keep one row per allele and patient, preferring the record that passes quality control. The 2018 read criteria (at least 5 alternate reads and allele fraction of at least 0.20) were kept for sensitivity analysis. Across the 1,325 matched variants of 2018, allele fractions in the call file correlate closely with the 2018 read counts (r = 0.950).

#### Tumor data

Every tumor comparison is made within cancer type: a carrier tumor is compared with non-carrier tumors of the same cancer type, either through an expectation computed in that cancer type (LOH and somatic second hits), through values standardized within cancer type and models adjusted for cancer type (RNA, protein, HRD score, mutation burden, and signatures), or through stratification by cancer type (MSK-IMPACT). Pan-cancer results pool these within-cancer comparisons over the 33 cancer types; results for a gene in one cancer type use that cancer type alone. In every tumor analysis each patient is represented by one tumor sample type: the primary solid tumor (sample type 01; 9,858 cases) when it is present in any open PanCanAtlas table, and otherwise the blood-derived tumor (type 03; 139 cases, mostly leukemia) or the metastatic tumor (type 06; 360 cases, mostly melanoma). For MC3 somatic mutations we used that sample type when available and otherwise the sample type of highest priority present in MC3. Allele-specific copy number came from ABSOLUTE segments^52,53^, somatic mutations from MC3^54^, gene expression from batch-corrected EB++ RNA-seq^55^, protein abundance from PanCanAtlas RPPA^30,55^, HRD scores from the PanCanAtlas DNA damage repair study^37,36^, somatic mutation burden from the PanCanAtlas immune landscape study^56^, and functional assay scores from MaveDB^42^.

### Statistical analysis

#### Carrier frequency and population excess

gnomAD v4.1 serves as a population reference: its exomes were sequenced, called, and filtered separately from TCGA, so it gives an expected number of carriers and not a matched control group. A carrier is a patient with at least one quality-controlled P/LP allele in a dominant gene whose maximum gnomAD allele frequency across ancestry groups is 0.5% or less. Observed carrier percentages have 95% Wilson confidence intervals. For each gene and gnomAD ancestry group, the expected carrier probability is 1 -(1 -q)², where q is the summed allele frequency of qualifying P/LP variants of that gene under the same tier, mechanism, and rarity rules. The expected number of carriers in TCGA is the sum over cases of each patient’s probability of carrying at least one qualifying allele in the gene set, with the gnomAD group that matches the patient’s ancestry (non-Finnish European for European cases; all-population frequencies for admixed or unresolved cases). The calibration factor is the ratio of observed to expected heterozygous carriers in the 54 recessive-class genes; the calibrated excess multiplies the dominant-gene expectation by this factor before it is subtracted from the observed carriers. The factor gauges the technical difference between the two call sets under the assumption that heterozygous carriers of recessive-class genes are not enriched among patients with cancer; if some are, the calibrated excess is too low.

For each gene across all cancer types, observed and expected carriers were compared with an exact Poisson test, with exact confidence intervals for the rate ratio and Benjamini-Hochberg FDR across genes^59^. For recurrent variants carried by three or more cases (multi-allelic sites with consistent alleles pooled), expectations per allele were computed in the same way from each case’s matched gnomAD group by GRCh38 coordinate (from the raw gnomAD panel VCF for non-PASS alleles such as *CHEK2* c.1263del). Alleles absent from gnomAD have an expectation of zero and are tested with the gene-level floor on the expected rate; nominal p values are exact Poisson tails, and q values adjust over all P/LP alleles of the dominant genes in gnomAD plus the novel observed alleles (Table S3). Because selection for recurrence favors high counts, we computed how many variants would reach three carriers by chance, treating every P/LP allele of a dominant gene in gnomAD as an independent Poisson variable with its cohort expectation.

#### Sensitivity analyses of the excess

Confidence intervals for the calibrated excess combine the Poisson variance of observed dominant-gene carriers with that of observed recessive-class carriers (sampling error in gnomAD is negligible). We recomputed the excess by genetic ancestry group and leaving each group out in turn; by sequencing center, with a chi-square test for heterogeneity of the calibration factor across the three largest centers; by preparation of the normal DNA (genomic or whole-genome-amplified); after removing samples with extreme numbers of constrained loss-of-function calls and one suspected tumor-normal swap; and by age at diagnosis. To separate known from novel alleles without counting anyone twice, carriers were split into those with an allele in the table of PASS gnomAD variants and those with only alleles absent from gnomAD; the second count was compared with the rate of such carriers per expected carrier in recessive-class genes, with delta-method 95% intervals. The quality-control sensitivity analysis compared the 2018 read criteria with and without the recurrent-site rule. For European-ancestry cases we recomputed expectations with the non-Finnish European subset of gnomAD that excludes UK Biobank. Alleles above the 0.5% frequency ceiling were counted separately: the founder alleles *BRCA2* c.5946delT and *CHEK2* c.1100delC, and *MSH2* c.942+3A>T, whose apparent gnomAD frequency exceeds the ceiling at a poly-A tract with low coverage (Table S3).

Three further analyses address ancestry, gene definition, and clonal hematopoiesis (Tables S3H–J). Continuous admixture blends the per-gene allele frequencies of the gnomAD groups by each patient’s admixture fractions before the expectation is computed, with and without a mixture of 6% Ashkenazi Jewish and 2% Finnish ancestry among European cases. Established predisposition alleles outside the primary definition (for example *HOXB13* p.G84E) were tested against gnomAD in the same way. To look for clonal hematopoiesis in blood-derived normals, we compared blood-derived with solid-tissue normals by Cochran-Mantel-Haenszel tests stratified by cancer type, and modeled age adjusted for cancer type and sex, for variants at allele fractions of 0.10 to 0.30 and of 0.30 or more. A patient was counted once in each group of genes, however many variants of the group the patient carried. Figure 4 and Table S4 report every combination of a dominant gene and cancer type, including cells with zero or one carrier, and were checked against the per-gene totals and the tested pairs.

#### Gene-cancer association tests

For every gene-cancer pair with at least two carriers we ran two one-sided enrichment tests. The population test, which is primary, compares observed carriers with the ancestry-matched gnomAD expectation by an exact Poisson tail, with a minimum floor on the expected rate so that genes without P/LP alleles in gnomAD cannot give p values of zero. The within-TCGA test compares each cancer type with all other TCGA cases by an exact test stratified by sequencing center and genetic ancestry (a convolution of hypergeometric distributions over strata), with a Mantel-Haenszel odds ratio. Benjamini-Hochberg FDR was computed over the full pre-specified family of 89 dominant genes by 33 cancer types for the population test, and over all genes with at least two carriers by 33 cancer types for the within-TCGA test. Pairs at FDR < 0.05 in both tests are marked as supported by both.

For the exome-wide scan we excluded 14 samples with 10 or more rare loss-of-function calls in constrained genes, tested carriers of rare loss-of-function variants in constrained genes (gnomAD LOEUF < 0.6)^14,60^ with the exact test stratified by sequencing center, ancestry, and preparation of the normal DNA, computed FDR separately for genes outside the panel, and calibrated significance by permuting cancer labels within strata (1000 permutations; QQ plots use the permuted quantiles as null).

#### Second hits

Tumor LOH was defined from ABSOLUTE allele-specific copy number as a minor-allele copy number of zero with a major-allele copy number above zero at the position of the variant (homozygous deletions excluded), and was subdivided into deletion LOH (total copy number 1), copy-neutral LOH (total copy number 2), and LOH with gain (total copy number 3 or more). For each carrier, the expected probability of LOH is the LOH rate at the same position among non-carrier tumors of the same cancer type (carriers of that gene excluded). A second baseline is stratified by cancer type and whole-genome doubling (WGD) from ABSOLUTE, and falls back to the cancer-type baseline when a stratum has fewer than 10 non-carrier tumors. Enrichment is the number of tumors with LOH divided by the sum of expected probabilities over deduplicated patient-gene pairs, with exact one-sided Poisson-binomial p values; for a gene or a variant across cancer types, both numbers are added over the cancer types of its carriers.

A somatic second hit is any non-silent MC3 somatic mutation in the same gene and tumor other than a call at the germline variant itself, and is missing for tumors absent from MC3. The phase of a somatic mutation relative to the germline variant was not determined. Expected rates of somatic hits were computed in MC3-sequenced tumors of the same cancer type, and in a second model also within strata of tumor mutation burden (< 3, 3–10, 10–30, and > 30 non-silent mutations per Mb, with missing burden values imputed from calibrated MC3 non-silent counts). For LOH or a somatic mutation together, we restricted to tumors with both data types and took the expected probability directly from non-carrier tumors with both data types at that locus, without assuming that LOH and somatic mutation are independent. Tests by gene, by gene and cancer type, and by variant (with multi-allelic sites pooled as in the frequency analysis) required at least three evaluable carriers, with Benjamini-Hochberg FDR within each family of tests (Tables S7B–E). Promoter methylation and deep deletions of DNA-repair genes came from the PanCanAtlas DNA damage repair study^37^; the test of mutual exclusivity compares methylated tumors among germline carriers with the number expected from matched non-carriers (Table S7M).

#### RNA, nonsense-mediated decay, and protein

Summaries by variant class use expression percentiles within cancer type (at least 10 cases per cancer type), as in 2018, with true missense variants separated from non-canonical splice, in-frame, and intronic alleles, and one-sided binomial tests against 25%. For analyses by gene, by gene and cancer type, and by variant, RNA and RPPA values were rank-normalized within each cancer type with at least 10 assayed tumors (rank-based inverse-normal transformation), which removes the leverage of single outlier tumors and keeps effect sizes in SD units. The effect of a germline variant on the expression of its own gene was estimated by ordinary least squares adjusted for cancer type and tumor purity (imputed within cancer type when missing), and in a second model also for the log2 total copy number of the locus standardized within cancer type. Models stratified by LOH estimate separate carrier effects in tumors with and without locus LOH, adjusted for cancer type, LOH status, locus copy number, and purity.

To classify truncating alleles by nonsense-mediated decay (NMD)^29,10^, we took mRNA and coding exon boundaries of all 194 MANE Select, MANE Plus Clinical, and canonical transcripts of panel genes from Ensembl release 115, and computed the position of the premature termination codon (PTC) for every nonsense and frameshift variant, including the frameshift extension to the next stop codon. Alleles are subject to NMD unless they fall into one of three escape classes: PTC within 150 bp of the start codon; PTC in the last exon or within 50 nt upstream of the last exon-exon junction of the mRNA (introns in the 3’ UTR taken into account); or single-exon gene.

RPPA protein was analyzed for 20 panel genes with antibodies to total protein or phospho-epitopes, with at least three assayed carriers for tests by gene and by variant with FDR correction. We also tested the partner protein within the MSH2-MSH6 dimer, and compared prioritized VUS that reduce protein with MaveDB functional scores (Tables S7F–K). Burial of a residue in the protein structure was computed from the number of C-beta atoms within 10 Å and from per-residue pLDDT in 30 structures, which are AlphaFold DB models (model version 6 of August 2025) or experimental structures^31,32^. Its relation to RPPA protein was tested with adjustment for locus copy number, purity, and gene (fixed effects), with standard errors clustered by variant, and in a Welch test with one observation per variant; protein abundance from the *PTEN* VAMP-seq assay^46^ was compared with PTEN RPPA (Tables S7O–P). Mass-spectrometry protein abundance from CPTAC was available for 225 TCGA tumors and 157 proteins^33,34,35^ and was tested with t tests and exact Mann-Whitney tests suited to small samples, with a check of locus copy number (Table S7Q).

#### Tumor phenotypes, mutational signatures, age at diagnosis, and survival

HRD scores and log-transformed somatic mutation burden were standardized within cancer type and regressed on carrier status with adjustment for cancer type and tumor purity. For the comparison matched on LOH, standardized scores were first residualized on purity within cancer type, and carriers of the six core HR genes were removed from both groups when the five other repair genes were tested. Each carrier tumor was compared with the mean score of non-carrier tumors of the same cancer type with the same LOH status at the locus (at least five such tumors); differences were averaged within the LOH and no-LOH strata and tested with one-sample t tests. In a sensitivity analysis, non-carrier tumors with a somatic cause of HR deficiency (a somatic truncating mutation in an HR gene, promoter methylation of *BRCA1* or *RAD51C*, or a deep deletion of an HR gene) were removed from the comparison tumors (Table S7N).

Mutational signatures were estimated from MC3 mutations. Exposures to the COSMIC v3.4 single-base substitution signatures^38^ were fitted by non-negative least squares to the 96-channel spectrum of each tumor. Microhomology deletions (deletions of 5 bp or more with at least 2 bp of microhomology, the pattern of signature ID6) and 1-bp indels in homopolymers were counted directly; these do not depend on copy number. Each signature was standardized within cancer type. For the HR and MMR gene groups, values were residualized on purity within cancer type, and each carrier tumor was compared with the mean of non-carrier tumors of the same cancer type with the same LOH status at the locus (at least five), as for the HRD score; the differences were pooled over cancer types and tested with one-sample t tests. For single genes and alleles (for example *MUTYH*, *NTHL1*, *MBD4*, and *NBN* c.657_661del), carriers were compared with non-carriers of the cancer types in which carriers occur, by regression adjusted for cancer type and purity, by exact Mann-Whitney tests on the standardized values, and by 2,000 permutations within cancer type, with Benjamini-Hochberg FDR; the tests were repeated in tumors with at least 50 substitutions (Tables S6F–G).

Associations with PanCanAtlas molecular subtypes^55^ were tested within cancer type. Co-occurrence with somatic driver mutations was tested for a predefined list of 60 driver genes, all of which are among the 299 consensus driver genes of the PanCanAtlas^61^, by Firth penalized logistic regression adjusted for tumor mutation burden, with FDR on the adjusted p values. A driver entered the test of a germline gene in a cancer type when it had a non-silent MC3 mutation in at least 10 tumors and in 5% to 95% of the tumors of that type, which left 52 of the drivers. The family of the FDR has 218 tests, and the Firth fit converged in all of them. Immune signatures came from the PanCanAtlas immune landscape study^56^ (Tables S6H–J).

Age at diagnosis was modeled per dominant gene within cancer type, adjusted for sex and five principal components of genetic ancestry. Overall survival and progression-free interval were modeled by Cox regression stratified by cancer type and adjusted for age and sex, keeping events on day 0, with Benjamini-Hochberg FDR across all 10 models. Further models compared carriers with and without a second hit for overall survival, progression-free interval, and disease-specific survival (Table S6K).

#### Calibration of tumor evidence for variant classification

We scored four binary evidence lines for each variant that fits its gene’s mechanism, across its quality-controlled carriers in dominant genes:

- **Frequency**: at least two carriers and exact Poisson p <= 0.01 against the maximum gnomAD allele frequency across ancestry groups.
- **Tumor LOH**: a loss-of-function gene with locus LOH in at least one carrier and in at least half of evaluable carriers.
- **Expression**: median expression percentile of carriers <= 0.25 in loss-of-function genes (>= 0.75 in gain-of-function genes).
- **Somatic hit**: a non-silent somatic mutation in the same gene in the tumor of at least one carrier.

P/LP variants were compared with rare benign-like missense VUS (REVEL <= 0.2), and with ClinVar two-star benign missense variants as a second reference. Likelihood ratios of the four-line score (ratios of the proportions with two or more lines) have 95% bootstrap confidence intervals over variants (2,000 replicates, infinite draws kept); likelihood ratios per line use unsmoothed rates with Koopman score intervals^62^.

Likelihood ratios within genes are Mantel-Haenszel estimates over shared genes, with bootstrap over variants within strata. For LOH alone, each evaluable carrier tumor is one observation, paired with the LOH rate of non-carrier tumors of the same cancer type at the same locus. We report the crude likelihood ratio and a Mantel-Haenszel likelihood ratio over five strata of this background rate (< 10%, 10–20%, 20–40%, 40–60%, and > 60%), with bootstrap confidence intervals over variants.

For the out-of-time check we took single-nucleotide variants with carriers that were neither pathogenic nor benign in ClinVar on 2018-01-28 and labeled them with ClinVar of 2026-11-22 (at least one review star). To measure discrimination within genes without complete separation in loss-of-function strata, we fitted conditional logistic regression to variants that are not loss-of-function (and to missense variants alone), next to Mantel-Haenszel pooling over genes and loss-of-function status.

For the functional check we matched variants to nine MaveDB assay datasets (continuous functional scores matched by nucleotide change for *CHEK2*), oriented and standardized the scores within each assay, and regressed functional damage on the number of evidence lines and on each line with gene fixed effects and HC3 standard errors, with Bonferroni correction over the four single-line tests and a sensitivity analysis without the *TP53* assay, which was itself calibrated on ClinVar.

#### Replication within TCGA and in MSK-IMPACT

Within TCGA, we compared cases sequenced at the largest center (center 08; 5,903 cases) with all other centers (4,477 cases), with non-carrier LOH baselines and expression percentiles recomputed within each part. For external replication we used the public MSK-IMPACT germline and somatic dataset of 17,152 patients (497,003 germline variant observations in 128 genes and 45 cancer types)^20^. Zygosity in the tumor came from the FACETS calls of that study: LOH of either allele, loss of the normal (wild-type) allele with the variant retained, and loss of the variant allele with the normal allele retained. Likelihood ratios compare pathogenic with non-pathogenic germline variants, pooled by Mantel-Haenszel over strata of gene and cancer type and, separately, over the five strata of background LOH rate, with bootstrap confidence intervals. Expected rates for a gene in a cancer type are the rates among tumors with a non-pathogenic germline variant of the same gene in the same cancer type (of the same gene in all cancer types when fewer than 10 such tumors exist). Microsatellite instability in MMR carriers with and without a second hit was compared with Fisher’s exact test (Tables S8L–O).

#### Tumor point scheme and atlas of background LOH

The point scheme assigns each carrier tumor points on the ACMG/AMP points scale^9^ from the likelihood ratios calibrated above (Table S8I). A tumor receives 2 points for a core HR gene with locus LOH and either an HR-deficiency signature (microhomology deletions or SBS3) or a high HRD score, or for an MMR gene with microsatellite instability or an MMR substitution signature; failing that, 1 point for LOH at a locus with background LOH below 20%. A missense variant receives 1 further point for reduced RPPA protein after adjustment for copy number and purity. One point is subtracted for a core HR tumor with neither LOH nor an HR-deficiency phenotype. When the promoter of the same gene (*BRCA1*, *RAD51C*, or *MLH1*) is methylated in the tumor, the points for LOH and pathway phenotype are set to zero, because the methylation explains them without the germline variant; methylation never subtracts a point. Points are summed over the carriers of a variant and limited to the range of −2 to +4. The scheme was evaluated by Mantel-Haenszel likelihood ratios within genes for two or more points in seven benchmarks: P/LP against benign-like variants in TCGA (all, missense, and missense in a single carrier), the out-of-time variants (all and missense), and MaveDB functional classes (all and missense) (Table S8J).

Background LOH rates were computed from ABSOLUTE segments for 17,402 genes in 33 cancer types, and for panel genes also within strata of whole-genome doubling (Data S3). The rates, the enriched variant catalog (Data S2), and a calculator for the point scheme are provided in a web portal (portal/); a script for authorized users rebuilds the per-patient table from the controlled-access data (scripts/build_gdc_case_catalog_2026.sh).

#### Analysis plan, deviations, and code review

A written analysis plan was fixed before any carrier-level result was inspected and is archived unchanged with the code. The main departures from it are these (details in Note S8). The dominant gene set was redefined by rule after a first pass, in which the gene list had admitted recessive genes and loss-of-function alleles in gain-of-function genes; this removed 32 genes and added 2, and results under the first gene set are reported as a sensitivity analysis. The within-TCGA test is a stratified exact test instead of Firth regression, because cancer type and sequencing center are nearly collinear, and pairs are tested from two carriers instead of three. Survival models are stratified by cancer type and adjusted for age and sex, because tumor stage is missing for many cancer types. The exome-wide scan was restricted to loss-of-function-intolerant genes, stratified by preparation of the normal DNA, and calibrated by permutation. The baseline for second hits is LOH in non-carrier tumors at the same locus instead of matched germline variants outside the panel. The four-line score has four lines instead of the three planned. The single-carrier, within-gene, and background-stratified likelihood ratios, the HRD comparison matched on LOH, the out-of-time and functional checks, the engine benchmark, and all analyses of the updated missense track, signatures, protein, MSK-IMPACT, and the point scheme were added after the plan was fixed and are exploratory. The code went through ten rounds of review, which are recorded in full in analysis/REVIEW.md; unit tests cover the core libraries, filters, and privacy checks, and the build script fills every number of this manuscript from the result tables.

