## Supplemental Information for "Pathogenic germline variants in 10,389 cancers: 2026 update"

### Supplemental figures

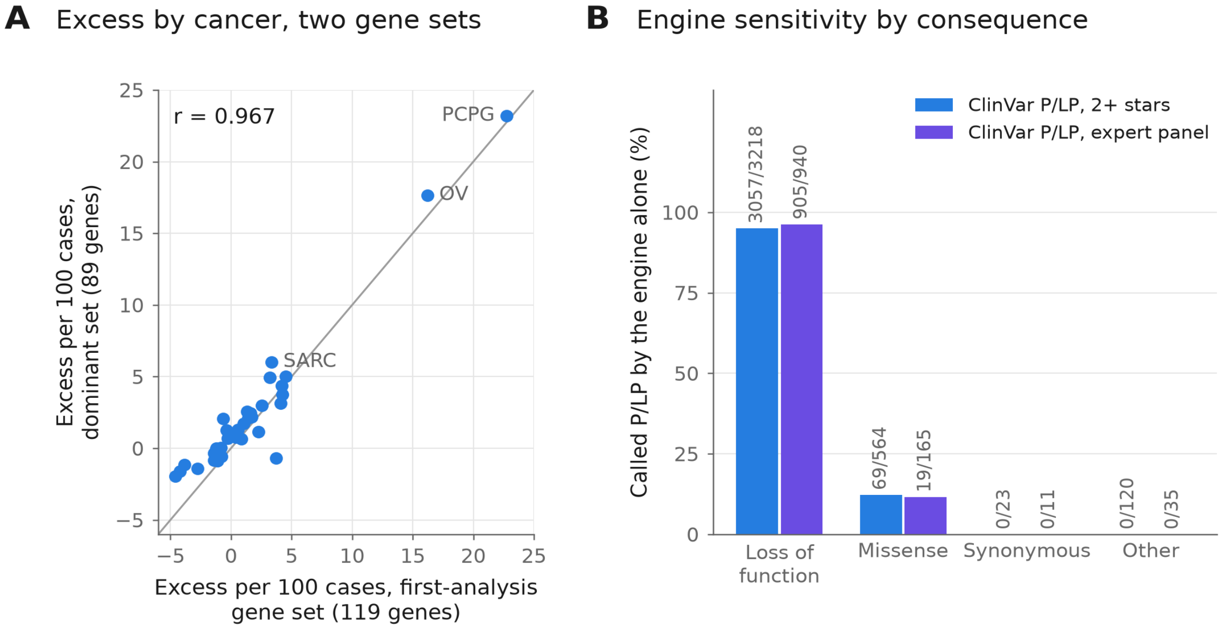


**Figure S1. Comparison of gene sets and benchmark of the automated classification engine, related to Figures 2 and 3.** (A) Excess carriers per 100 cases by cancer type (one point per cancer type; observed carriers minus the number expected from gnomAD allele frequencies), under the rule-based dominant gene set (89 genes) and under the broader gene set of the first analysis (119 genes); r is the Pearson correlation, and the line marks equality. PCPG, pheochromocytoma and paraganglioma; OV, ovarian serous cystadenocarcinoma; SARC, sarcoma. (B) Share of ClinVar pathogenic or likely pathogenic (P/LP) variants in dominant genes that the automated ACMG/AMP engine alone calls P/LP, by consequence class, for assertions with at least two review stars and for expert-panel assertions; labels give variants called over all variants.

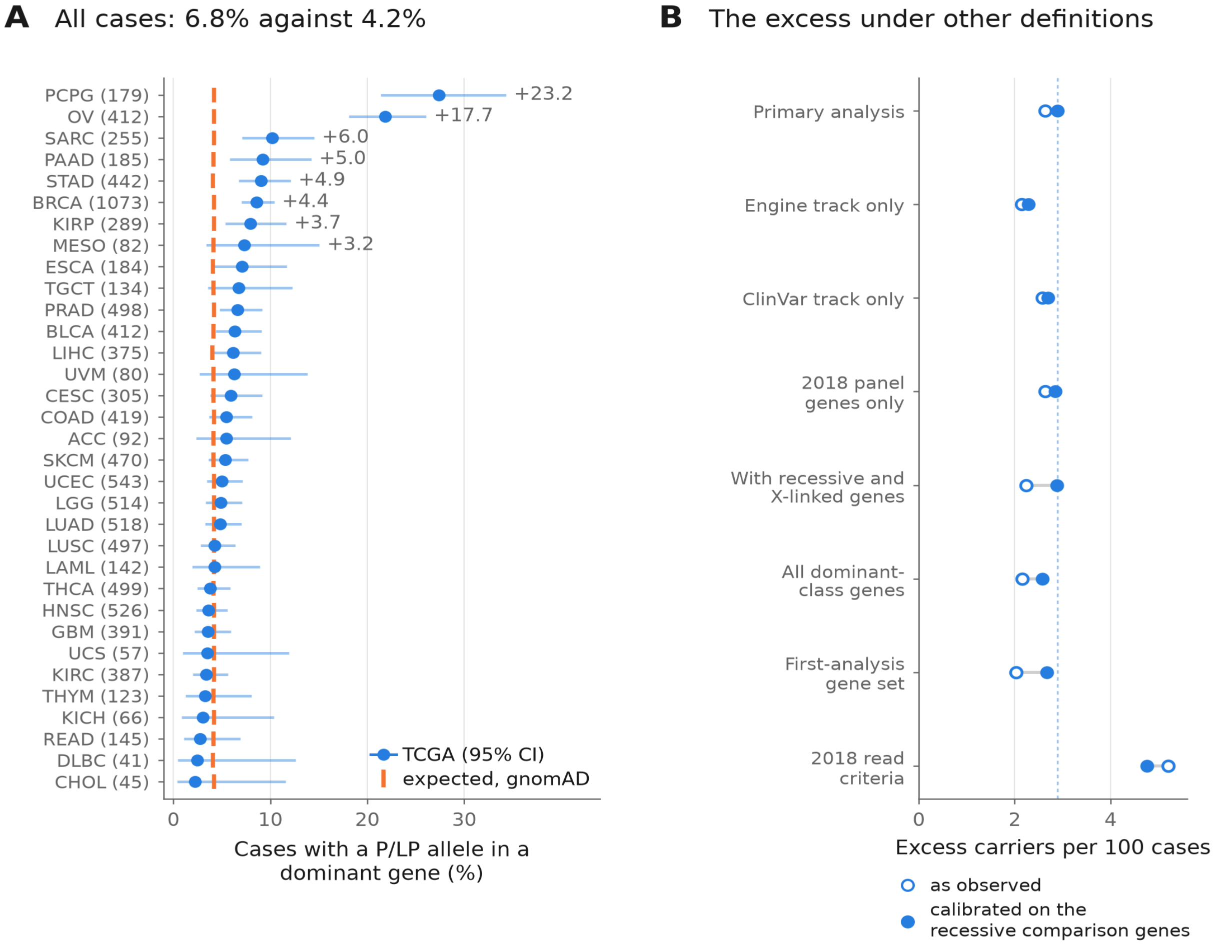


**Figure S2. Excess of carriers by cancer type and under alternative definitions, related to Figure 3.** (A) Percentage of cases with a pathogenic or likely pathogenic (P/LP) allele in a dominant gene by cancer type (blue points, 95% Wilson confidence intervals; case counts in parentheses) and the percentage expected from gnomAD allele frequencies for patients of the same genetic ancestry (orange ticks); numbers give the excess per 100 cases where it is 3 or more. (B) Excess carriers per 100 cases under alternative definitions: the engine track or the ClinVar track alone; the dominant genes that were on the 2018 panel; the dominant genes together with the recessive-class and X-linked genes that are established cancer genes; all dominant-class genes of the panel, including those that the gene rule leaves out; the gene set of the first analysis; and the 2018 read criteria. Open circles are the excess as observed, and filled circles the excess after the gnomAD expectation is scaled by the ratio of observed to expected carriers in the recessive-class comparison genes, which gauges the difference in variant calling between TCGA and gnomAD (the dotted line marks the primary calibrated excess). Cancer type codes are those of TCGA and are spelled out in the legend of Figure 4.

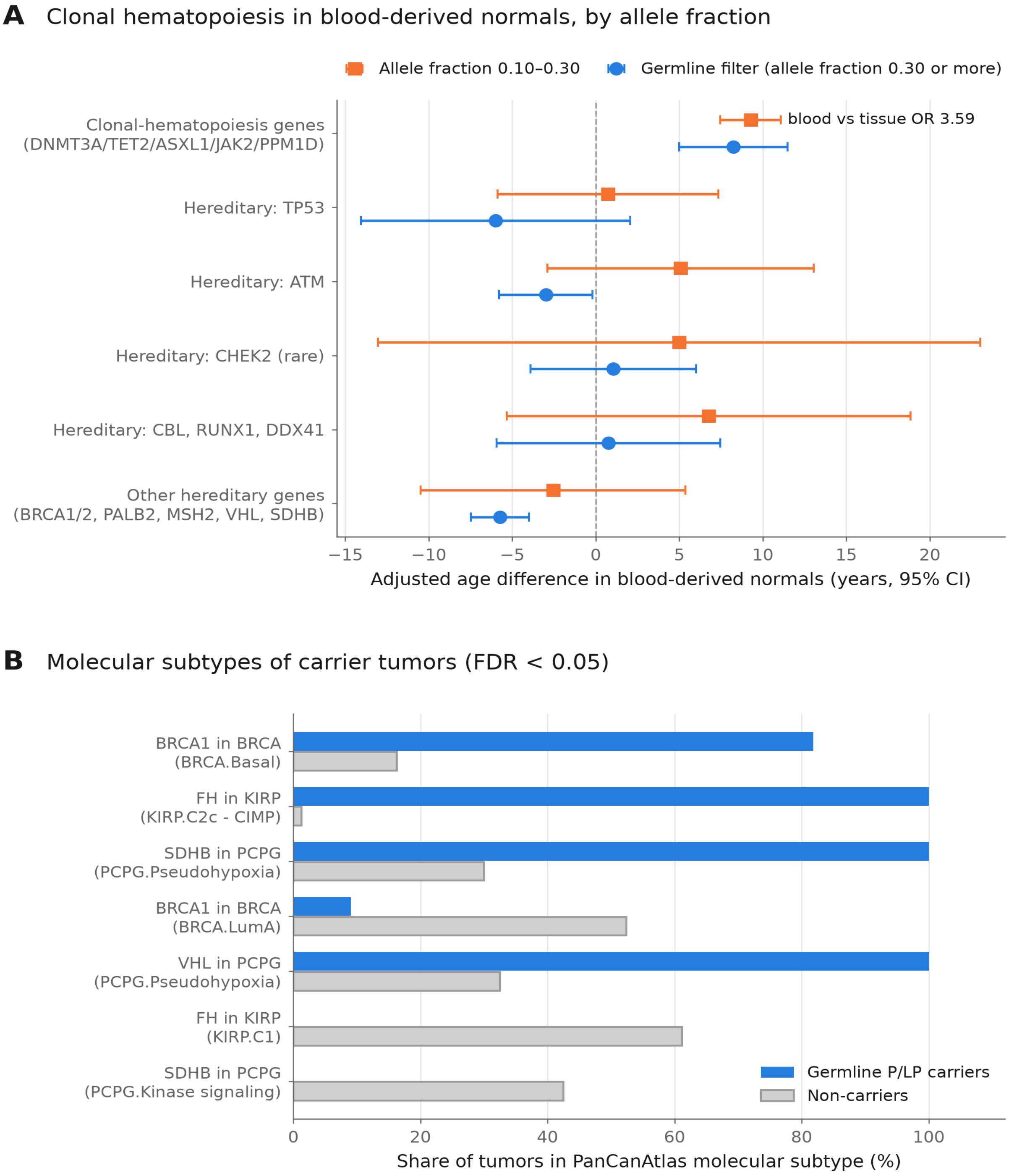


**Figure S3. Clonal hematopoiesis in blood-derived normals and molecular subtypes of carrier tumors, related to Figures 3 and 7.** (A) Age difference (years, adjusted for cancer type and sex; 95% confidence intervals) between carriers and non-carriers among patients whose normal DNA came from blood, for variants at low allele fraction (0.10 to 0.30; orange squares) and for variants that pass the germline filter (allele fraction of at least 0.30; blue circles). Rows are the common clonal-hematopoiesis genes (*DNMT3A*, *TET2*, *ASXL1*, *JAK2*, and *PPM1D*; the label gives the odds ratio [OR] for blood-derived against solid-tissue normals at low allele fraction, stratified by cancer type, 3.59), hereditary cancer genes prone to clonal hematopoiesis (*TP53*, *ATM*, rare *CHEK2* alleles, and *CBL*, *RUNX1*, and *DDX41*), and other hereditary cancer genes. An older age of carriers is the sign of clonal hematopoiesis, which is a somatic change in blood and not an inherited variant. (B) Share of tumors in molecular subtypes of the PanCanAtlas project among carriers of pathogenic or likely pathogenic (P/LP) germline variants (blue) and among non-carriers with the same cancer type (gray), for the 7 associations at a false discovery rate (FDR) below 0.05; subtype names are those of the PanCanAtlas project. BRCA, breast invasive carcinoma; KIRP, papillary renal cell carcinoma; PCPG, pheochromocytoma and paraganglioma.

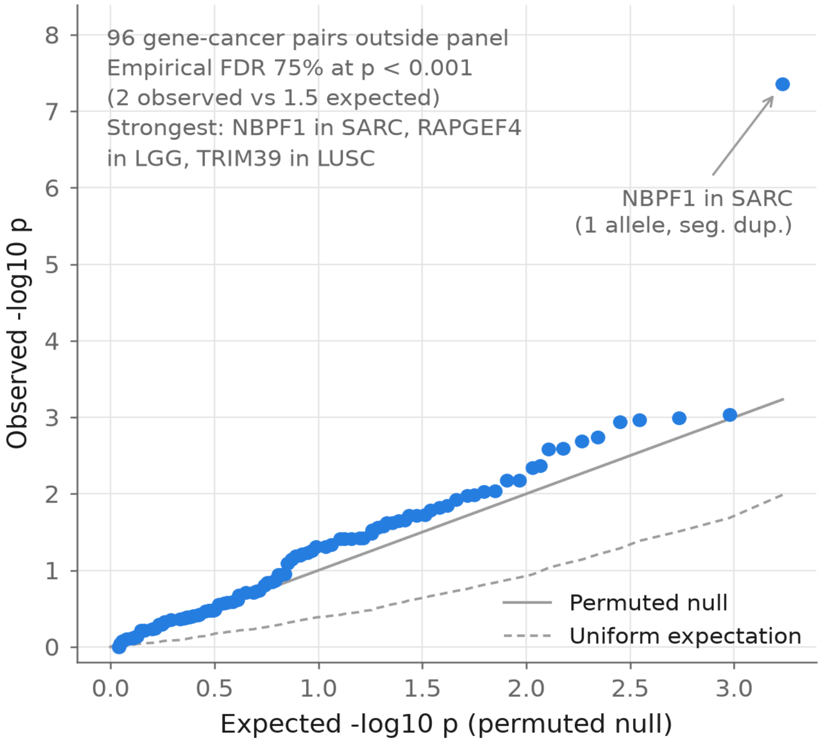


**Figure S4. Exome-wide scan for carriers of rare loss-of-function variants, related to Figure 3.** Quantile-quantile plot of the p values of the stratified exact test for pairs of a loss-of-function-intolerant gene outside the cancer panel and a cancer type, against quantiles obtained by permuting cancer labels within strata (solid line) and against a uniform reference (dashed line). Because tested pairs need at least three carriers, the null distribution lies below the uniform one. The annotated pair, NBPF1 in sarcoma (SARC), rests on one allele in a segmentally duplicated gene family (seg. dup.); the empirical false discovery rate (FDR) compares the number of pairs observed below a p value with the number expected under permutation. LGG, lower-grade glioma; LUSC, lung squamous cell carcinoma.

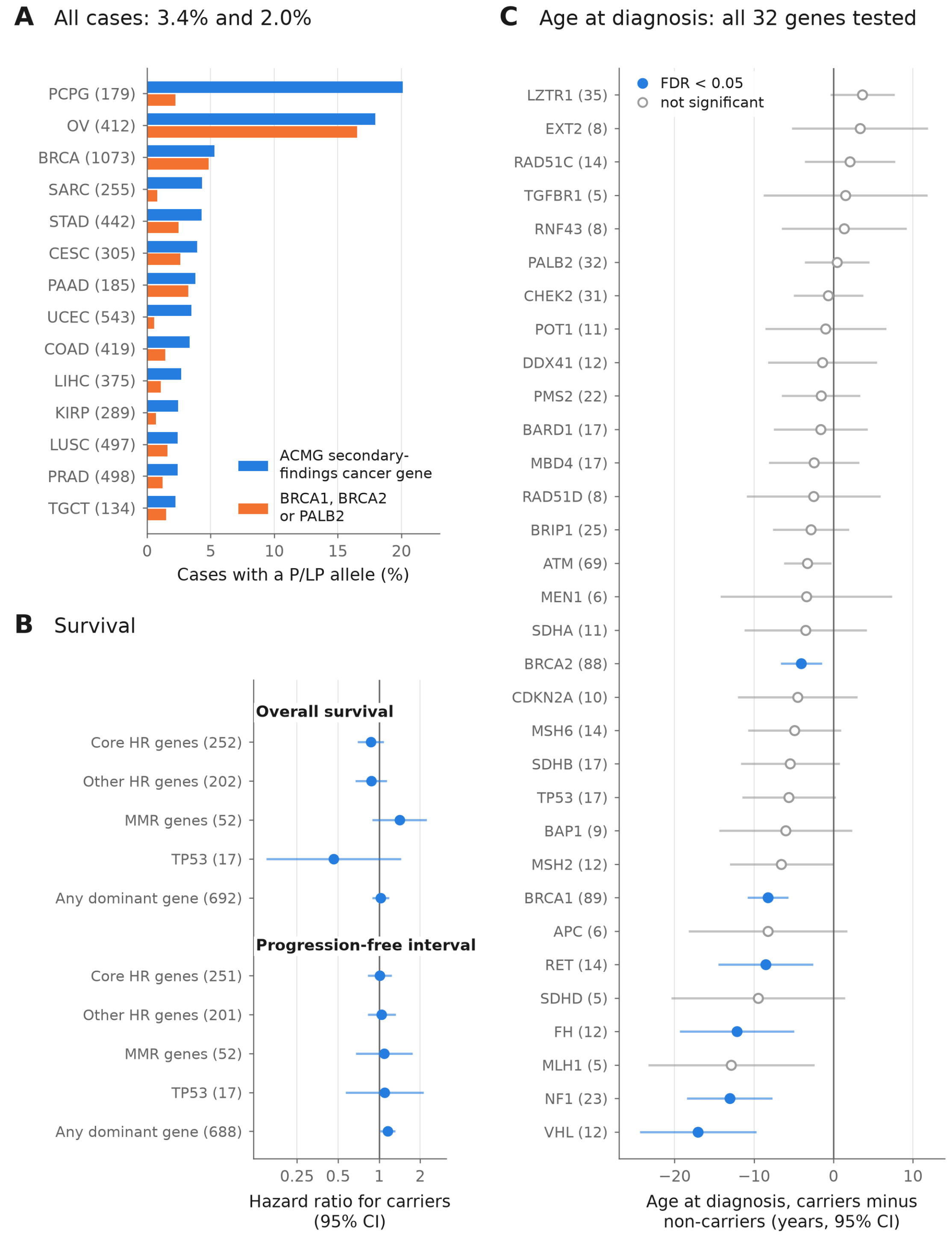


**Figure S5. Carrier rates on clinical gene lists, survival, and age at diagnosis, related to Figure 5.** (A) Percentage of patients with a pathogenic or likely pathogenic (P/LP) allele in a cancer gene of the ACMG secondary-findings list, and in *BRCA1*, *BRCA2*, or *PALB2*, in the 14 cancer types with the highest carrier rates (cases in parentheses; the panel title gives both percentages for all cases). (B) Hazard ratios with 95% confidence intervals for carriers against non-carriers, from Cox models stratified by cancer type, for overall survival and progression-free interval in five gene groups (carriers in parentheses). Core HR genes, *BRCA1*, *BRCA2*, *PALB2*, *RAD51C*, *RAD51D*, and *BRIP1*; other HR genes, *ATM*, *CHEK2*, *NBN*, *FANCA*, and *FANCM*; MMR, mismatch repair. (C) Difference in age at diagnosis between carriers and non-carriers with the same cancer type for all 32 dominant genes tested (carriers in parentheses; filled blue circles at a false discovery rate [FDR] below 0.05; 95% confidence intervals). Cancer type codes are those of TCGA and are spelled out in the legend of Figure 4.

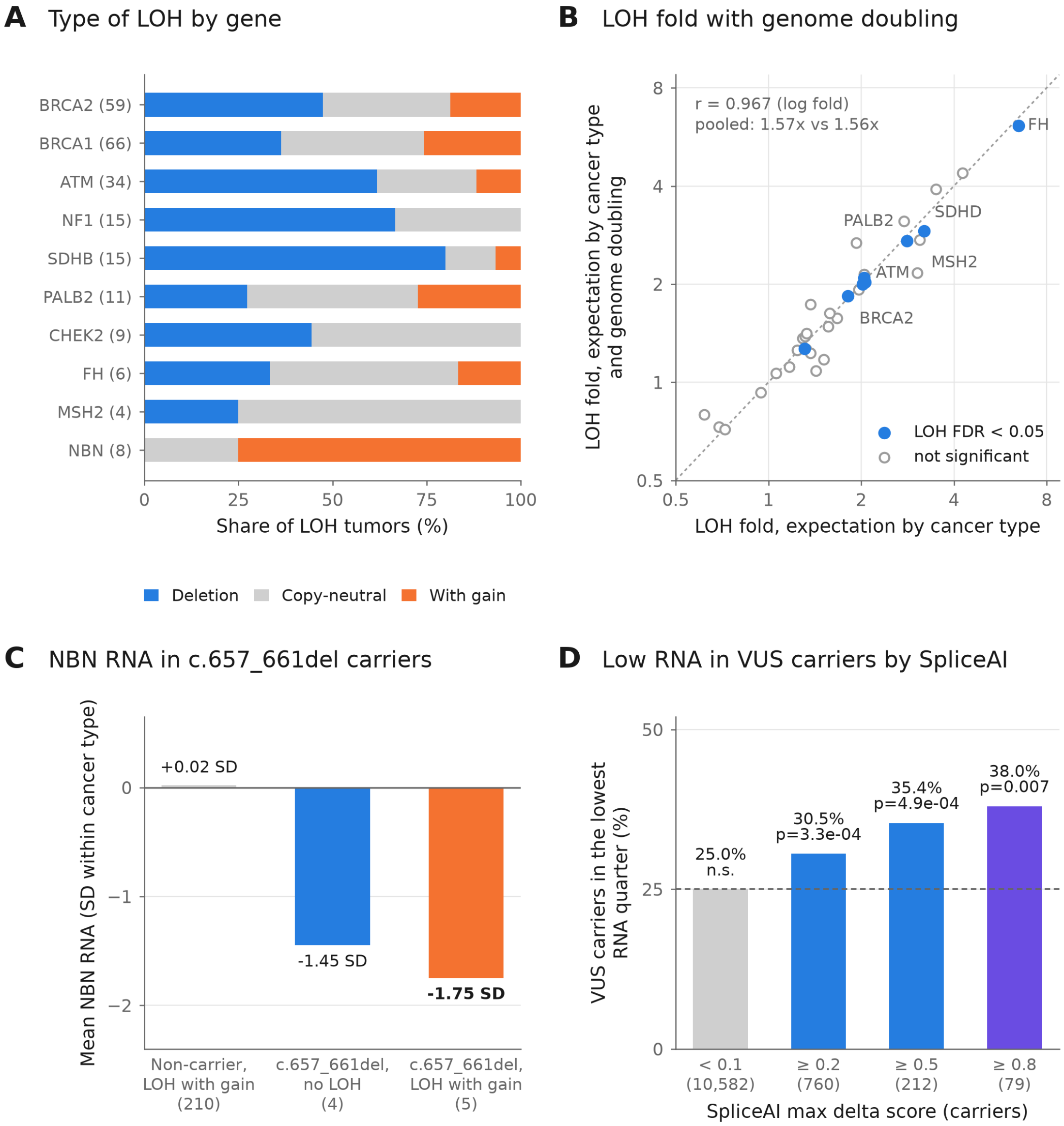


**Figure S6. Types of LOH, whole-genome doubling, *NBN* c.657_661del, and predicted splice variants, related to Figures 5 and 6.** LOH, loss of heterozygosity (the tumor has lost one of the two parental copies of the locus). (A) LOH by deletion, copy-neutral LOH, and LOH with gain of the retained copy among carrier tumors with LOH, in nine dominant predisposition genes and recessive-class *NBN* (number of tumors with LOH in parentheses). (B) LOH enrichment (observed over expected, “LOH fold”) by gene when the expectation comes from non-carrier tumors of the same cancer type, against the enrichment when the expectation is also stratified by whole-genome doubling of the tumor, for 34 of the 38 dominant loss-of-function genes ($r = 0.967$, Pearson correlation on the log scale; “pooled” gives both ratios for all genes together; filled blue circles at a false discovery rate [FDR] below 0.05 for LOH). *SDHA*, *TSC1*, *SMAD4* and *POT1* have no carrier tumor with LOH, so the enrichment is zero and cannot be drawn on a logarithmic axis. (C) Mean *NBN* RNA, in standard deviations (SD) within cancer type, in non-carrier tumors with LOH and gain at 8q21, the chromosome band of *NBN* ($n = 210$), and in tumors of *NBN* c.657_661del carriers without LOH and with LOH and gain at 8q21 ($n = 5$); numbers in parentheses are tumors. (D) Share of carriers of variants of uncertain significance (VUS) in dominant genes whose tumor RNA is in the lowest quarter for the cancer type (25% expected by chance), by predicted splice disruption (maximum SpliceAI delta score; carriers in parentheses); binomial p values against 25% above the bars (n.s., not significant).

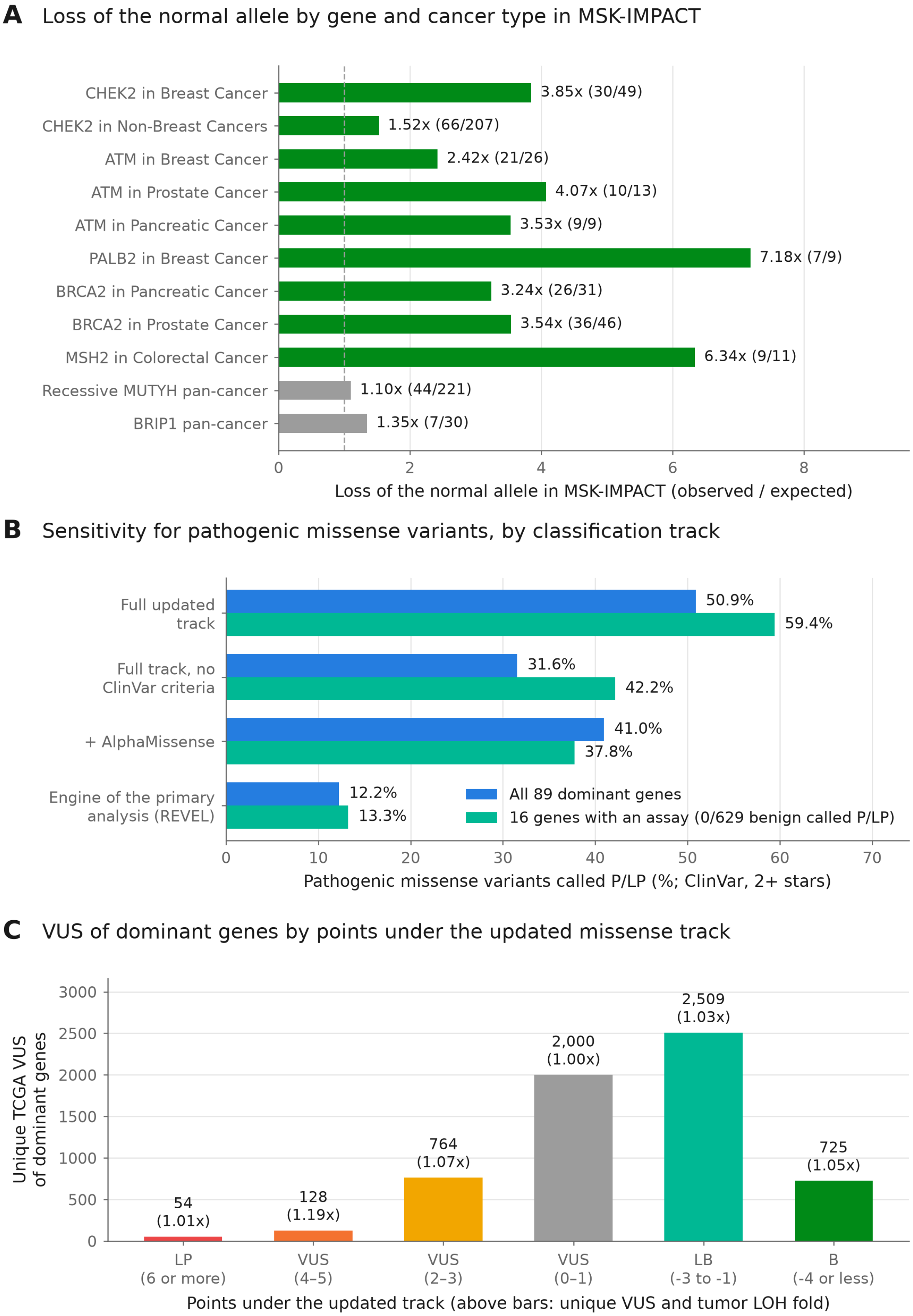


**Figure S7. Second hits by cancer type in MSK-IMPACT, and the updated missense track, related to Figures 2, 5, and 9.** (A) Observed over expected loss of the normal allele in the tumor, in 17,152 patients of the MSK-IMPACT clinical sequencing cohort, by gene and cancer type (green, $p < 0.01$; orange, $p < 0.05$; gray, not significant; labels give the ratio and, in parentheses, tumors with loss of the normal allele over evaluable tumors; the dashed line marks a ratio of 1). The expectation is the rate among tumors with a non-pathogenic germline variant of the same gene in the same cancer type. Rows are *CHEK2* in breast cancer and in all other cancers, *ATM*, *PALB2*, *BRCA2*, and *MSH2* in their associated cancers, and two genes for which no enrichment is expected, recessive-class *MUTYH* and *BRIP1*, in all cancer types together. (B) Sensitivity for ClinVar pathogenic missense variants with at least two review stars, in all 89 dominant genes (blue) and in the 16 dominant genes with a MaveDB assay (teal; 0 of 629 benign variants called pathogenic or likely pathogenic), under four classification tracks: the engine of the primary analysis, which uses the REVEL score; the same with calibrated AlphaMissense scores; the full updated track without any criterion derived from ClinVar; and the full updated track. (C) The 6,180 unique variants of uncertain significance (VUS) of dominant genes by points under the updated missense track: 3,234 (52.3%) move to likely benign (LB) or benign (B), 54 move to likely pathogenic (LP), and 128 are at 4 to 5 points, one step below likely pathogenic. Labels above the bars give the number of variants and, in parentheses, the observed over expected loss of heterozygosity (LOH) in the tumors of their carriers.

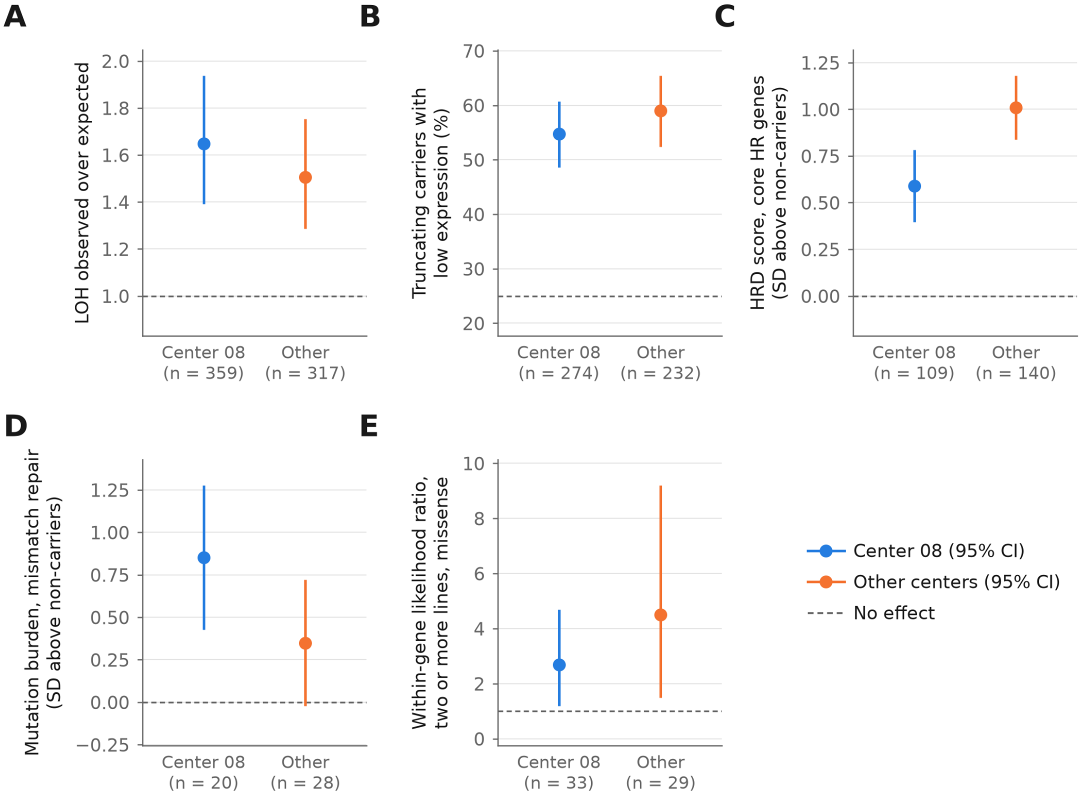


**Figure S8. Replication across sequencing centers within TCGA, related to Figures 5 and 6.** Each panel compares the largest sequencing center (TCGA center code 08) with all other centers; points are estimates with 95% confidence intervals, n is the number of carrier tumors, and dashed lines mark no effect. Within each part, carriers are compared with non-carrier tumors of the same cancer type. (A) Observed over expected tumor loss of heterozygosity (LOH) in carriers of pathogenic or likely pathogenic (P/LP) variants of dominant loss-of-function genes (exact Poisson intervals). (B) Percentage of carriers of truncating alleles whose tumor is in the lowest quarter of expression of the gene for its cancer type (25% expected by chance). (C) Homologous recombination deficiency (HRD) score of carriers of the six core homologous recombination genes, in standard deviations (SD) above non-carrier tumors of the same cancer type. (D) Somatic mutation burden of carriers of mismatch repair genes, in SD above non-carrier tumors of the same cancer type. (E) Within-gene Mantel-Haenszel likelihood ratio of two or more evidence lines for pathogenic against benign-like missense variants.

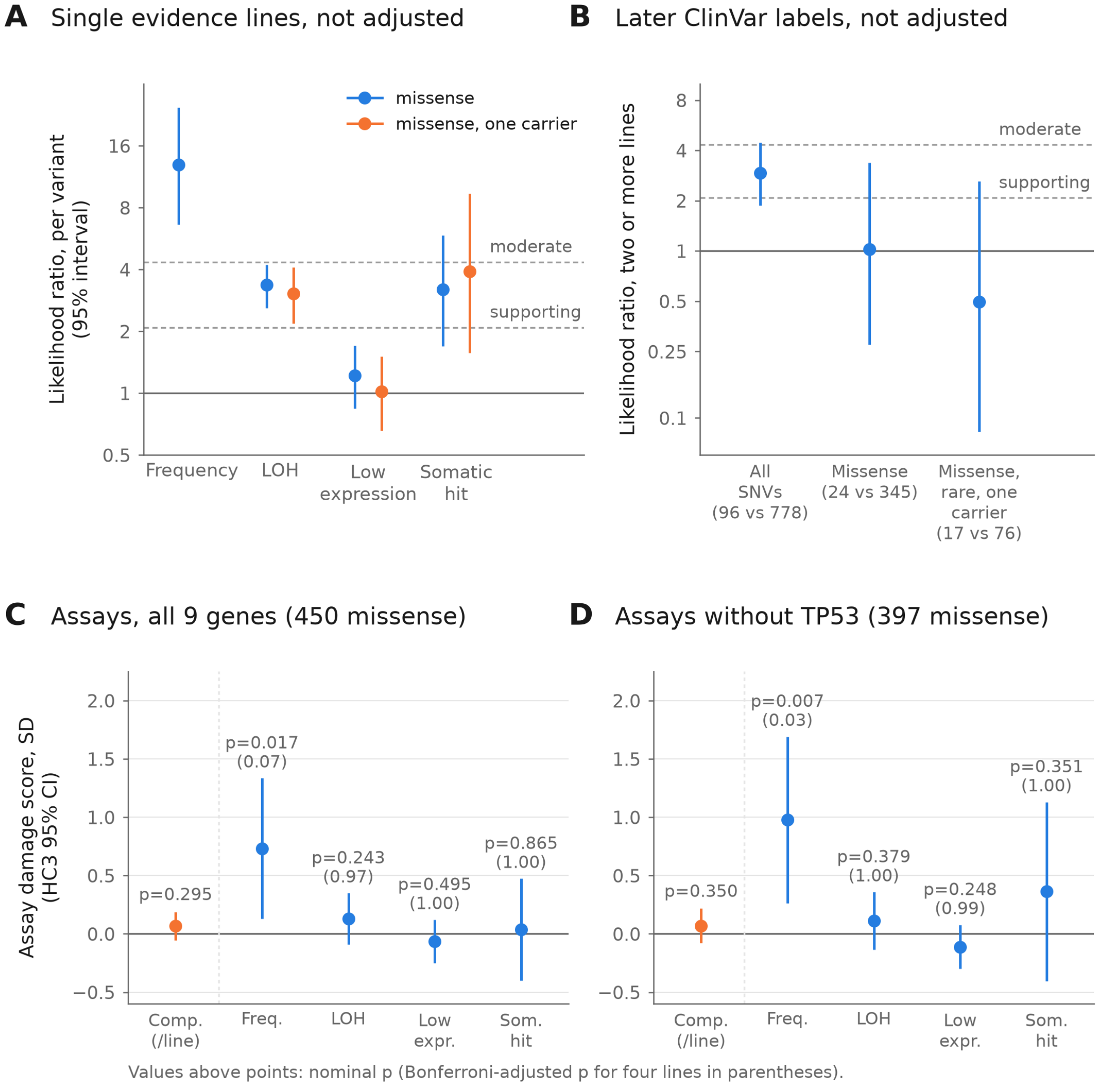



**Figure S9. Single evidence lines, out-of-time ClinVar labels, and functional assays, related to Figure 8.** A likelihood ratio says how much more often a finding is seen with pathogenic than with benign-like variants (rare missense variants of uncertain significance that the REVEL score predicts to be benign); dashed lines mark the ACMG/AMP thresholds for supporting (2.08) and moderate (4.33) evidence. The four evidence lines are more carriers than gnomAD predicts (frequency), tumor loss of heterozygosity (LOH), low expression of the gene, and a somatic mutation in the gene (somatic hit). (A) Likelihood ratios per variant for each evidence line, without adjustment for gene or for the background LOH rate, for pathogenic against benign-like missense variants, overall and for missense variants in a single carrier (the frequency line cannot be present for a single carrier). (B) Likelihood ratios for two or more evidence lines, without adjustment, among single-nucleotide variants (SNVs) that were unclassified in ClinVar in January 2018, against their labels of November 2026 (numbers of later-pathogenic and later-benign variants in parentheses); the rightmost point leaves out the frequency line. (C) Association of the number of evidence lines (Comp., composite, per line; orange) and of each line (blue) with damage scores from functional assays in standard deviations (SD), for missense variants in all nine assayed genes (95% confidence intervals with heteroskedasticity-robust [HC3] standard errors; nominal and Bonferroni-adjusted p values above each point). (D) The same without the *TP53* assay, which was itself calibrated on ClinVar (missense variants in the other eight genes).

### Supplemental tables and data

**Table S1. Gene panel and rule-based dominant gene set, related to Figure 1 and Methods.**

**Table S2. Reclassification of the 2018 variant catalog, carrier alleles added by the 2026 rules, benchmarks of the classification engine and of the updated missense track (including VUS points and calibration of functional assays), and pipeline checks, related to Figures 2, S7, and S9.**

**Table S3. Carrier frequencies by cancer type under all definitions, carrier counts by gene and by recurrent allele, and sensitivity analyses of the excess (ancestry and admixture, alleles outside the primary definition, clonal hematopoiesis, sequencing center, preparation of the normal DNA, age, novel alleles, quality control, and subsets of the gnomAD reference), related to Figures 3 and S8.**

**Table S4. Gene-cancer association tests, complete carrier counts by gene and cancer type, and comparison with the 2018 study, related to Figure 4.**

**Table S5. Exome-wide scan and carriers of two alleles in recessive-class genes, related to Figure 3.**

**Table S6. Tumor phenotypes, mutational signatures, molecular subtypes, co-occurrence with somatic driver mutations, immune signatures, age at diagnosis, survival, and carrier rates on clinical gene lists, related to Figures 5, 7, S5, and S8.**

**Table S7. Tumor second hits (by variant class, whole-genome doubling, type of LOH, gene, gene and cancer type, and variant), promoter methylation and HRD after removal of somatic causes, RNA expression, nonsense-mediated decay, protein by RPPA and mass spectrometry, protein structure, and replication across sequencing centers, related to Figures 5, 6, 7, and S7.**

**Table S8. Calibration of tumor evidence for variant classification, the tumor point scheme and its benchmarks, functional validation with MaveDB, replication in**

**17,152 MSK-IMPACT patients (likelihood ratios for LOH of either allele, loss of the normal allele, and loss of the variant allele; second hits by cancer type; microsatellite instability in MMR carriers), and VUS with tumor evidence, related to Figures 8, 9, and S9.**

**Data S1. De-identified catalog of reclassified alleles of the primary analysis, without patient identifiers.**

**Data S2. De-identified variant atlas with the annotations of the updated missense track: ClinGen VCEP rules and points, calibrated AlphaMissense, MaveDB functional scores, burial in the protein structure, and nonsense-mediated decay class.**

**Data S3. Background LOH rates in TCGA for 184 hereditary cancer genes in 33 cancer types, with and without stratification by whole-genome doubling, and the corresponding tumor-evidence points (the atlas for 17,402 genes is archived with the code).**

### Supplemental notes

The notes give the detail behind statements of the main text, in the order of the Results. All numbers are filled from the same result tables as the main text.

#### Note S1. Added alleles, benchmark of the classification engine, and the updated missense track

*Alleles added relative to 2018.* Counted as unique alleles, 227 of 554 P/LP alleles of the dominant genes (41%) are absent from the 2018 table. Across all 186 panel genes, 934 of 1,772 carrier alleles (53%) are absent from it.

*Engine benchmark.* We compared the engine alone with ClinVar assertions of at least two review stars among gnomAD variants of the dominant genes (Figure S1B; Table S2). It calls 4 of 28,637 benign variants P/LP. Because 27,241 of these benign variants are synonymous or other changes that the engine never calls, the more informative figures are those for variant types it can call: 3 of 23 benign loss-of-function variants (13.0%, a very small group) and 1 of 1,373 benign missense variants. It calls 199 of 25,233 ClinVar two-star VUS P/LP. It recovers 80% of 3,925 ClinVar P/LP variants: 95% of loss-of-function variants and 12% of missense variants, or 1.4% of missense variants when the criteria PS1 and PM5, which use ClinVar assertions for other variants at the same residue, are removed. The mechanism rule removes 1,288 of the engine’s 7,733 P/LP calls in dominant genes in gnomAD (17%), mostly loss-of-function variants in *POLE*, *ALK*, and *POLD1*.

*Updated missense track.* The second track (Methods) uses 21 MaveDB assays in 17 genes with 151,467 assayed variants; 12 assays reach strong functional evidence (Tables S2G–J). Against ClinVar assertions of at least two stars, and without using a variant’s own ClinVar entry, sensitivity for pathogenic missense variants is 12.2% with the engine of the primary analysis (REVEL), 41.0% with calibrated AlphaMissense, and 50.9% with the full track, at a precision of 99.65% against benign variants (Figure S7B; Table

S2G). In the 16 dominant genes with a functional assay it is 59.4%, with 0 of 629 benign variants called P/LP. These numbers still use two criteria, PS1 and PM5, that draw on other pathogenic ClinVar variants at the same residue. With these also removed, so that no ClinVar information enters the classification, sensitivity is 31.6% overall, against 1.4% for the engine of the primary analysis, and 42.2% in the assayed genes. Combined with ClinVar assertions of at least two stars, the track gives 743 dominant-gene carriers, a calibrated excess of 2.95 per 100, and 1.55-fold tumor LOH enrichment (Table S2H), close to the primary analysis. Of 6,180 unique VUS in dominant genes, 3,234 (52.3%) fall to likely benign or benign, 54 rise to likely pathogenic, and 128 are at 4 to 5 points (Figure S7C; Table S2I; Data S2). Tumors with an upgraded VUS do not show the LOH enrichment of established P/LP alleles (1.01-fold against 1.57-fold), so the tumor data do not confirm these upgrades. We therefore do not nominate any of them as P/LP: they are candidates, and a reclassification would need independent evidence such as a functional assay, segregation, or loss of the normal allele in a tumor with a matching phenotype. Two further cautions apply. ClinVar assertions in assayed genes often used the same assays, so sensitivity against ClinVar overstates independent performance. And the points scale follows the framework proposed for the forthcoming ACMG/AMP/CAP/ClinGen standard, not a published final version, so these are research reclassifications. For these reasons the primary analysis (706 carriers) is used for all results, and the second track is released as Data S2.

### Note S2. Calibration, population reference, and quality control of the population excess

*What the calibration factor contains.* The factor of 0.94 has two parts. For alleles that gnomAD holds, TCGA finds recessive-class carriers at 0.83 times the gnomAD expectation, which measures the lower calling sensitivity of the 2018 TCGA call set. Alleles absent from gnomAD have an expectation of zero by definition, yet 12% of recessive-class carriers and 29% of dominant-gene carriers have only such an allele. Splitting carriers into these two groups, without counting anyone twice, gives an excess of 1.5 per 100 cases for alleles in gnomAD and 1.4 per 100 for novel alleles (195 carriers observed against 48 expected from the rate of novel alleles in recessive-class genes). The sum, 2.9 per 100, matches the single-factor estimate.

*Alternative definitions.* The calibrated excess is 2.3 per 100 with the engine alone, 2.7 with ClinVar alone, and 2.8 when only the 77 dominant genes that were on the 2018 panel are counted. It is 2.9 when carriers of the 46 recessive-class and X-linked genes that are established cancer genes are counted together with carriers of the dominant genes (12.4% of patients against 10.2% expected, a ratio of 1.2 against 1.6 for the dominant genes alone). It is 2.6 with all dominant-class genes of the panel, including those that the gene rule leaves out, and 2.7 with the broader 119-gene set of our first analysis. Under the 119-gene set of the first analysis, 8.9% of cases are carriers against 6.8% expected, and the excess by cancer type correlates with that of the dominant set ($r = 0.97$; Figure S1A).

*Population reference.* gnomAD was sequenced, called, and filtered separately from TCGA, so it is a reference for the expected number of carriers and not a control group; the calibration factor above gauges the resulting technical difference. gnomAD v4.1 is also not a cancer-free reference: UK Biobank participants contribute 57% of its exomes and version 4 has no non-cancer subset. Among the 8,140 TCGA patients of European ancestry, excluding UK Biobank from gnomAD changes the expected carrier rate from 4.2% to 4.3% and the raw excess from 2.88 to 2.76 per 100 (calibrated, 3.13 and 3.17; a shift of 0.12 per 100 in the raw excess; Table S3). Neither subset is cancer-free: the healthy-volunteer bias of UK Biobank raises the estimated excess, and cancer cases in either subset of the reference lower it. With continuous admixture, and with Ashkenazi Jewish and Finnish sub-ancestry among European cases, the calibrated excess is 2.84 to 2.86 per 100, against 2.9 in the primary analysis (Table S3H). Among the 626 East Asian cases, 25 carriers were observed against 24 expected, so the excess comes from European, African, and admixed cases.

*Sample quality.* Calling sensitivity depends on the preparation of the normal DNA: the recessive-gene factor is 0.97 in the 9,242 genomic-DNA normals and 0.67 in the 1,138 whole-genome-amplified normals ($p = 0.005$). The factor also differs between the three large sequencing centers (0.88, 0.99, and 1.07 for TCGA center codes 08, 09, and 10; Table S3E). Excluding 15 samples with extreme artifact counts or a suspected tumor-normal swap leaves the calibrated excess at 2.8 per 100 (Table S3G).

*Alleles outside the primary definition.* *HOXB13* is outside the dominant gene set; its p.G84E allele has 5 carriers in prostate cancer against 1.68 expected ($p = 0.029$). *POT1*, which is in the dominant set but not among the 17 significant genes, has 11 carriers against 4.92 expected pan-cancer (nominal $p = 0.012$), with LOH in 0/10 evaluable tumors. Two founder alleles lie above the 0.5% ceiling and are outside the primary count (Table S3I). *BRCA2* c.5946delT has 12 carriers against 0.7 expected, or 4.2 if 4% of European cases are assumed to be of Ashkenazi Jewish ancestry. *CHEK2* c.1100delC has 39 carriers against 43 expected, so the best-known allele that the ceiling excludes shows no excess in this cohort. The same holds in breast cancer (3 carriers against 4.3 expected), where the allele about doubles risk[63]. We therefore read the result as a limit of the calls or of the expectation at this site and not as evidence about the allele; its gnomAD frequency is flagged by the allele-specific quality filter.

*Clonal hematopoiesis.* In the common clonal-hematopoiesis genes (*DNMT3A*, *TET2*, *ASXL1*, *JAK2*, and *PPM1D*), variants at allele fractions of 0.10 to 0.30 are more frequent in blood-derived than in solid-tissue normals (odds ratio stratified by cancer type 3.59; $p = 0.0009$) and their carriers are older (+9.3 years; $p = 1.6e-23$). With the germline filter (allele fraction of at least 0.30), hereditary cancer genes that are prone to clonal hematopoiesis show no excess in blood: the odds ratio is 0.51 for *TP53* (age difference -6.0 years), 1.06 for *ATM*, and 0.96 for rare *CHEK2* alleles (Figure S3A; Table S3J). In the common clonal-hematopoiesis genes themselves, carriers remain older above the filter (+8.2 years; $p = 6.7e-7$), so the filter does not remove clonal hematopoiesis in those genes; none of them is in the 186-gene panel, so they do not enter any count.

*Read filter.* The six sites that hold most of the extra calls under the 2018 read filter are *RAD51D* c.263+2T>G in 165 rows, *FLCN* c.1285dup (37), *SMARCA4* c.1245+2T>G (25), *AXIN2* c.1994dup (14), *PAX5* c.76dup (12), *PAX5* c.963dup (10). Our recurrent-site rule removes 281 of the 338 extra calls. With the 2018 read criteria plus this rule alone, there are 742 carriers (7.1%), the recessive-gene factor is 0.99, and the calibrated excess is 3.0 per 100.

### Note S3. Genes, recurrent alleles, gene-cancer pairs, and the exome-wide scan

*Genes outside the significant set.* Of the 83 dominant genes with any carrier or gnomAD expectation, the 66 that are not significant have 276 carriers against 268 expected (20 patients carry qualifying alleles in two dominant genes). This near-equality hides two groups: 32 genes have 67 more carriers than expected in total, and 34 genes have 60 fewer, of which *MBD4*, *SDHA*, *DDX41*, and *TSC2* account for 32. The 17 significant genes were selected for their excess, so their share is somewhat inflated (winner’s curse), and the other genes are not all at baseline: without the four genes with the largest deficits, they have 234 carriers against 194 expected. Three genes with 11 or more carriers are below expectation: *MBD4* (0.52-fold, the only one whose confidence interval excludes 1), *SDHA* (0.60-fold), and *DDX41* (0.69-fold). In *MBD4*, two frameshift variants at one homopolymer make up 68% of the gnomAD expectation and are absent from the TCGA calls, which shows that calling differences can be specific to a gene and are not captured by an average factor.

*Recurrent alleles.* Variants are written in HGVS coding notation with one-letter protein changes; p.? is a splice variant without an annotated protein effect. At 5 recurrent multi-allelic sites whose alternate alleles have the same classification (such as *CHEK2* c.444+1G>A/T), counts are pooled by site, because the union VCF cannot tell the alternate alleles apart. Of the 41 recurrent sites, 28 exceed their population expectation at nominal $p < 0.05$ and 11 at FDR $< 0.05$ across all 7,238 gnomAD alleles plus the novel observed alleles; since the sites are selected for recurrence, these figures say which recurrent alleles population frequency cannot explain and are not an unselected test of enrichment. Four recurrent alleles are at or below expectation, *SDHA* c.91C>T (p.R31*), *PMS2* c.137G>T (p.S46I), *DDX41* c.415_418dup (p.D140Gfs*2) and *CHEK2* c.1263del (p.S422Vfs*15), each seen at least 314 times in gnomAD (*CHEK2* c.1263del is flagged AS_VQSR in gnomAD exomes, so its expectation uses raw gnomAD allele counts). Of the 41 recurrent sites, 15 (with 48 of 174 carriers) are absent from the 2018 table, led by *BRCA2* c.1813dup (p.I605Nfs*11) (4 carriers against 0.3 expected). One recurrent allele (*BRCA1* c.2457del) is absent from gnomAD; its expectation is zero and its test uses the floor on the expected rate of the gene-level analysis.

*Gene-cancer pairs.* *BRCA1* and *BRCA2* have 43 and 22 carriers in ovarian cancer. The two tests are not independent replications. The gnomAD test is the primary one because it compares patients with the general population. The within-TCGA test compares one cancer type with the others, and it loses power when a gene predisposes to several cancers in the cohort or when a cancer type was sequenced mostly at one center. *BRCA1* in breast cancer, for example, is 13-fold enriched over gnomAD but has an odds ratio of only 1.1 within TCGA, because breast and ovarian cancer were sequenced at the same center and share *BRCA1* carriers. Of the 28 significant pairs of 2018, 23 could be tested here; 17 replicate against gnomAD at FDR $< 0.05$ and 11 pass both tests. The suggestive pairs have two carriers each for *TP53* in adrenocortical carcinoma and *RB1* in sarcoma, 5 for *BRCA2* in pancreatic cancer, and 5 for *PALB2* in stomach cancer.

*Exome-wide scan.* We scanned loss-of-function-intolerant genes outside the panel after removing 14 normals with 10 or more rare loss-of-function calls in constrained genes, with stratification by sequencing center, ancestry, and preparation of the normal DNA. Of

96 gene-cancer pairs tested, 2 reach $p < 0.001$ against 1.5 expected under permutation (empirical FDR 75%; tail probability 0.46 in 1000 permutations), and 1 reaches $p < 0.0001$ against 0.12 expected (empirical FDR 12%; Figure S4; Table S5). Outside the panel, 1 pair passes FDR < 0.05, NBPF1 in sarcoma, which rests on one allele in a segmentally duplicated gene family; the known panel genes that the scan should recover (*BRCA1*, *BRCA2*, *SDHB*, and *NF1*) replicate across several alleles. Because only pairs with at least three carriers are tested, null p values lie below the uniform distribution (median 0.15 under permutation, 0.11 observed), so the QQ plot uses permuted quantiles. Stratifying by preparation of the normal DNA and removing outlier samples removed the inflation in ovarian cancer that unstratified scans had shown.

*Two alleles in recessive-class genes.* Among the 48 of 54 recessive-class genes with carriers, one patient carries two P/LP alleles of the same gene (*COL7A1*), against 0.6 such patients expected by chance (0.8 when population structure is taken into account).

### Note S4. Second hits: types of LOH, gene-cancer pairs, single variants, and MSK-IMPACT

*Whole-genome doubling and types of LOH.* With a baseline stratified by cancer type and whole-genome doubling, the pooled enrichment is 1.56-fold, against 1.57-fold with the cancer-type baseline, and the two agree by gene ($r = 0.967$ on the log scale; Figure S6B). All three types of LOH are enriched in P/LP carriers of dominant loss-of-function genes: deletion (147 observed, 86.0 expected; 1.71-fold), copy-neutral LOH (115, 79.1; 1.45-fold), and LOH with gain (52, 35.1; 1.48-fold; $p = 0.0007$ with the doubling-stratified baseline). Genes differ in the predominant type, from deletion in *SDHB*, *NF1*, and *ATM* to copy-neutral LOH in *PALB2*, *MSH2*, *FH*, and *CHEK2* (Figure S6A; Table S7B). Baselines are not adjusted continuously for tumor purity; the 1.07-fold ratio for VUS in recessive-class genes, where no enrichment is expected, indicates how far a baseline can deviate.

*LOH or somatic mutation.* Counting either event in tumors with both data types, 344 of 667 tumors have a second hit against 209.6 expected. With somatic mutations counted, 9 dominant genes are significant; the added gene is *MSH2* (3.48-fold; FDR = 0.026).

*Which allele is retained.* In the 2018 catalog, where tumor read counts are available, the tumor retained the germline variant allele in 82% of tumors with LOH, but also in 78% of tumors with LOH whose variant is no longer P/LP. Retention of the variant allele alone therefore does not separate pathogenic from other variants.

*Gene-cancer pairs.* Of the 52 pairs tested, 11 are significant for LOH alone (10 with the doubling-stratified baseline) and 14 for LOH or somatic mutation (Table S7C). For *CHEK2* in breast cancer the FDR for LOH or somatic mutation is 0.012, and in the other cancers LOH is 0.66-fold of expectation. For *VHL* in pheochromocytoma and paraganglioma LOH is 4.22-fold (FDR = 0.0056). For *NF1* in sarcoma the FDR is 0.383 for LOH alone and 0.0053 with somatic mutations (2.97-fold). For *FH* in papillary renal cell carcinoma the enrichment is 11.73-fold (FDR = 1.7e-6). The five other pairs that are significant for second hits but not for carrier frequency are *ATM* in breast cancer (FDR = 0.013) and prostate cancer (6.93-fold; FDR = 0.0010), *PALB2* in stomach cancer (4.90-fold; FDR = 0.0023) and breast cancer (11.24-fold; FDR = 0.0038), and *BRCA2* in pancreatic cancer

(5.33-fold; FDR = 0.0094); *ATM* in lung adenocarcinoma is significant for LOH alone (3.23-fold; FDR = 0.035). Tumors in gene-cancer pairs with a significant or suggestive carrier excess (FDR < 0.15) have LOH in 81.6% and a second hit in 88.4%. Tumors outside those pairs still show LOH enrichment (31.6% with LOH; 1.52-fold; p = 1.8e-10), largely from the pairs listed above.

*Single variants.* We tested 36 recurrent P/LP alleles of dominant genes, 32 of recessive-class genes, and 555 recurrent VUS of dominant genes with at least three evaluable carriers (Figure 5D; Table S7D). Nominal LOH enrichment ($p < 0.05$) is seen for 4 dominant P/LP alleles: *BRCA1* c.5266dup (11/13; p = 0.0092), *FH* c.698G>A p.R233H (2/3; 8.1-fold; p = 0.019), *BRCA2* c.1813dup (4/4; 2.3-fold; p = 0.034), and *LZTR1* c.2387T>C p.I796T (2/3; 5.0-fold; p = 0.043). *BRCA1* c.68_69del has LOH in 9/9 tumors (p = 0.071), not significant because the background rate at *BRCA1* is high.

*NBN c.657_661del.* For *NBN* as a gene the LOH enrichment is 4.70-fold. For c.657_661del it is 7.35-fold (p = 5.1e-5; 7.13-fold with the doubling-stratified baseline), and 7/12 tumors have LOH or a somatic mutation (7.22-fold). The other *NBN* P/LP alleles together show no enrichment (p = 0.219; p = 0.044 for the difference between c.657_661del and the others). LOH with gain at 8q21 is seen in 5 tumors against 0.43 expected with the doubling-stratified baseline (p = 1.3e-5). The 210 non-carrier tumors with LOH and gain at 8q21 have average *NBN* mRNA (+0.02 SD), whereas the carrier tumors with LOH and gain range from -2.64 to -1.05 SD (Figure S6C). These observations fit retention and gain of the chromosome with the variant, whose transcript is degraded by NMD, together with loss of the normal copy; they rest on 5 tumors with RNA data.

*Promoter methylation.* *BRCA1* promoter methylation is found in 0 of 61 tumors of germline *BRCA1* P/LP carriers (Table S7M).

*MSK-IMPACT.* In MSK-IMPACT, 53.1% of LOH events in P/LP carriers of recessive-class genes retain the normal allele, as expected without selection. LOH enrichment by gene in TCGA also correlates with loss of the normal allele in MSK-IMPACT (r = 0.57; p = 0.0092; Table S8N). In breast cancers of *CHEK2* carriers, 37/49 have LOH of either allele and loss of the normal allele is 3.85-fold of expectation; in their other cancers, 99/207 have LOH of either allele. Loss of the normal allele is also enriched for *ATM* in breast, prostate, and pancreatic cancer, *PALB2* in breast cancer (7.18-fold), *BRCA2* in pancreatic and prostate cancer, and *MSH2* in colorectal cancer (6.34-fold; Figure S7A; Table S8M).

### Note S5. RNA and protein: genes, variants, protein structure, and replication across centers

*RNA by gene.* After adjustment for copy number and purity, 20 of 40 dominant genes tested have a significant difference in RNA between carriers and non-carriers (FDR < 0.05; 20 of 31 for truncating variants), as do 13 of 34 recessive-class genes, led by *ERCC3*, *NBN*, *MSH3*, *WRN*, *NTHL1*, and *XPC* (Figure 6A; Table S7F). Among pathogenic missense variants of dominant loss-of-function genes, only *FH* (n = 7) reaches FDR < 0.05 (-1.40 SD; FDR = 0.0033; -0.99 SD after adjustment for copy number, p = 0.0083).

*RNA by gene and cancer type.* Of 52 pairs, 17 are significant before and 16 after adjustment for copy number (Figure 6B; Table S7G). Adjusted differences are -1.98 SD for *FH* in papillary renal cell carcinoma (FDR = 7.5e-6), -1.66 SD for *CHEK2* in breast cancer (FDR = 1.2e-4), -1.59 SD for *MSH6* in endometrial carcinoma (FDR = 1.2e-4), and -1.48 SD and -1.20 SD for *ATM* in lung adenocarcinoma and breast cancer (FDR = 4.6e-4 and 1.2e-4). Activating alleles go the other way: *RET* in pheochromocytoma and paraganglioma (+1.46 SD; FDR = 4.6e-4; median at the 91st percentile) and, as a trend, *MET* in papillary renal cell carcinoma (+0.93 SD; p = 0.053; median at the 92nd percentile). *PALB2* differs by tissue: lower in stomach cancer (-0.99 SD; FDR = 0.048) and higher in breast cancer (+1.24 SD; FDR = 0.046), where 3/3 tumors nonetheless have a second hit; the breast result rests on few carriers and is tentative.

*Nonsense-mediated decay.* A truncating allele is predicted to escape NMD if its premature stop lies within 150 bp of the start codon, in the last exon or within 50 nt upstream of the last exon-exon junction, or in a single-exon gene (Methods; Tables S7H–I). Without adjustment for copy number, the difference between escaping and NMD alleles in dominant genes is +1.14 SD (p = 7.9e-9). Within *BRCA1*, alleles subject to NMD (n = 35; mean -1.12 SD; c.2457del at -1.76 SD and c.4035del at -1.62 SD, both FDR < 0.05) differ from escaping alleles (n = 18; mean +0.15 SD; Welch p = 2.8e-5). The same contrast is seen in the recessive-class genes *NTHL1* (p.Q82* at -1.63 SD against the last-exon variant p.Q279* at +0.68 SD) and *DNAJC21* (splice variant c.983+1G>A at -2.25 SD against the last-exon variant c.1368del at +0.66 SD). *SDHA* c.91C>T (p.R31*) is an exception to the start-proximal rule: it lowers mRNA (-1.62 SD; FDR = 0.015) although its stop codon is 93 bp from the start codon. In *RET*, the cysteine hotspot c.1852T>C/A (p.C618R/S) goes with higher expression (+1.39 SD) and the low-penetrance allele p.V804M does not (+0.15 SD).

*Predicted splice variants among VUS.* Among VUS of dominant genes, the share of carriers in the lowest quarter of expression rises with the SpliceAI score: 25.0% below 0.1, 30.5% at 0.2 or more, 35.4% at 0.5 or more, and 38.0% at 0.8 or more (binomial p = 0.0073; Figure S6D). Of 768 recurrent VUS of dominant genes tested one by one, 1 reaches FDR < 0.05: *SAMD9* c.3215T>C (p.L1072P), with higher expression (+2.02 SD; FDR = 0.029), an exploratory finding.

*RPPA protein.* The differences in protein between P/LP carriers and non-carriers are -1.43 SD for *ATM*, -1.26 SD for *CHEK2*, -1.80 SD for *MSH2*, and -0.89 SD for *MSH6* (Figure 6D; Tables S7J–K). *CTNNA1* carriers with data have low alpha-catenin (-2.44 SD; p = 4.6e-4; n = 2), too few for a conclusion. For pathogenic missense variants the FDR is 0.0017 in *MSH2* and 0.020 in *CHEK2*. For the MSH2-MSH6 dimer, p = 1.6e-9 for the effect of *MSH2* variants on MSH6 protein and p = 0.714 for the reverse; MSH2 stays stable without MSH6 because it also pairs with MSH3. Among single variants, the truncating alleles *ATM* p.E1978* (-1.53 SD; FDR = 2.5e-4) and *CHEK2* c.444+1G>A (-1.18 SD; FDR = 4.2e-4) reduce protein. The missense allele *ATM* c.7271T>G (p.V2424G), which is thought to act in a dominant-negative way, leaves ATM protein unchanged (+0.44 SD; p = 0.438) although its mRNA is lower (-1.38 SD). The prioritized VUS that reduce protein at FDR < 0.05 (n = 2; both FDR = 0.0058) are *CHEK2* c.1421G>A (p.R474H; REVEL 0.867; -1.96 SD; also damaging in MaveDB, z = +2.33) and *ATM* c.8734A>G (p.R2912G; REVEL 0.883; -1.52 SD). *ATM* c.7475T>G (p.L2492R; REVEL 0.822) is a nominal candidate, with reduced protein (-0.97 SD; p = 0.030) and LOH in 3/5 tumors (3.82-fold; p = 0.018). All three are candidates for functional and clinical review.

*Protein structure.* The 67 high-scoring variants in buried cores are carried in 90 tumors (p = 2.6e-5 for their mean against zero). The adjusted contrast between core and surface or disordered residues has a standard error of 0.32, and with one observation per variant it is -0.82 SD (Welch p = 0.0011). In ClinVar, pathogenic missense variants of these proteins are enriched in buried cores (odds ratio 9.82) and depleted in disordered regions (odds ratio 0.022; Table S7P). For *PTEN*, variants that are less abundant in the VAMP-seq assay[46] also have less PTEN protein in tumors (Spearman rho = -0.64 between the assay’s damage score and RPPA; p = 0.036; few carriers).

*Mass spectrometry.* In the CPTAC data, the difference for all P/LP carriers of dominant loss-of-function genes has p = 0.0095; for truncating variants it is -0.67 SD (p = 0.024; n = 8). For *NBN* carriers it is -1.72 SD (n = 3; t test p = 0.0035; exact Mann-Whitney p = 0.013; FDR = 0.014), and for *BRCA1* carriers -0.93 SD (n = 4; p = 0.040; FDR = 0.073), which is not significant after correction (Figure 7B; Table S7Q). Exploratory tests of partner proteins in complexes are not significant.

*Replication across sequencing centers.* Comparing the largest center with all others, each part with its own non-carrier baselines, LOH enrichment is 1.65-fold and 1.51-fold, and the share of truncating-variant carriers in the lowest quarter of expression is 55% and 59% (Figure S8; Table S7L). The HRD shift is positive in both parts and larger outside the largest center (0.59 and 1.01 SD); the mutation-burden shift in MMR carriers is larger inside it (0.85 and 0.35 SD, from few carriers).

### Note S6. HRD, signatures, subtypes, somatic co-occurrence, immune signatures, and survival

*HRD matched on LOH.* Core HR carrier tumors with LOH score 1.29 SD above their cancer-type mean and matched non-carrier tumors with LOH 0.22 SD; for the five other repair genes the figures are 0.50 and 0.40 SD. For core HR carriers without LOH the standard error of the matched difference is 0.10. Removing 581 non-carrier tumors with a somatic cause of HR deficiency from the comparison tumors raises the matched HRD difference to +1.21 SD (p = 1.8e-34), and a transcriptional score of response to PARP inhibition (PARPi-7) differs in carriers with LOH (+0.30 SD; p = 0.0035) but not in carriers without (Table S7N).

*Signatures.* For core HR carriers with LOH, p = 5.8e-17 for microhomology deletions and p = 2.4e-17 for SBS3. Tumors with *NBN* c.657_661del and LOH with gain at 8q21 show no excess of microhomology deletions (n = 6; Mann-Whitney p = 0.160), so there is no sign that this allele produces an HR-deficiency pattern. Tumors with *POLE* or *POLD1* alleles that the mechanism rule excludes (loss-of-function or outside the exonuclease domain) show no proofreading signature (n = 20; p = 0.252), in line with that rule. *MUTYH* carriers without LOH have 0.82% SBS36. For the *MUTYH* carriers with LOH at 1p34, the excess of C>A substitutions has FDR = 0.0005 and holds in tumors with at least 50 substitutions (p = 4.3e-5); SBS36 makes up 14.6% (p = 0.011; FDR = 0.037). For *MBD4* with LOH at 3q21, CpG>T substitutions make up 66.7% (FDR = 0.045). For *NTHL1* with LOH at 16p13 (n = 7), mean SBS30 is 11.5%; a permutation test that is sensitive to single extreme tumors gives p = 5.0e-4, but the rank test over the group does not (p = 0.169; Table S6G).

*Molecular subtypes.* Associations between a germline gene and a PanCanAtlas subtype reach FDR < 0.05 in 7 cases (Figure S3B; Table S6H). The strongest is *BRCA1* with basal-like breast cancer (81.8% of carrier tumors; odds ratio 23.1; FDR = 6.7e-9); *FH* carriers fall in the CIMP subtype of papillary renal cell carcinoma, and *SDHB* and *VHL* carriers in the pseudohypoxia subtype of pheochromocytoma and paraganglioma.

*Co-occurrence with somatic driver mutations.* After adjustment for mutation burden, two pairs of a germline gene and a somatic driver reach FDR < 0.05 (Table S6I): *BRCA1* with fewer *PIK3CA* mutations in breast cancer (0/22; odds ratio 0.032; FDR = 0.0034) and *MSH6* with *CIC* mutations in endometrial carcinoma (5/6; odds ratio 50.0; FDR = 0.017). Three further pairs in breast cancer have an FDR between 0.05 and 0.10: *BRCA1* with more *TP53* mutations (18/22; odds ratio 5.59; FDR = 0.057), *BRCA2* with fewer *TP53* (3/26; odds ratio 0.20; FDR = 0.063) and *PIK3CA* mutations (2/26; odds ratio 0.18; FDR = 0.066). These models are not adjusted for molecular subtype, and the *BRCA1* pattern is that of basal-like breast cancer, so we read these pairs as co-occurrence and not as genetic interaction.

*Immune signatures and survival.* None of 78 tests of immune signatures (leukocyte fraction, interferon-gamma response, lymphocyte infiltration, and T- and B-cell receptor richness) is significant (smallest FDR 0.26; Table S6J). No survival model reaches FDR < 0.05. In the 10 baseline Cox models, the hazard ratio is 0.87 (95% confidence interval 0.69 to 1.08) for overall survival of core HR carriers and 1.16 (1.02 to 1.32; p = 0.025; FDR = 0.25) for the progression-free interval of all dominant-gene carriers (Figure S5B; Table S6D). In 24 models that separate carriers with and without a second hit, the smallest FDR is 0.42; core HR carriers with a second hit have a hazard ratio of 0.70 for disease-specific survival against non-carriers (p = 0.029; FDR = 0.42), and 1.11 against carriers without a second hit (p = 0.86; Table S6K).

### Note S7. Tumor evidence for classification: adjustments, checks, point scheme, and atlas

*Adjustments to the four-line score.* Between missense variants, the expression line alone has a likelihood ratio of 1.2 (0.8 to 1.7; Figure S9A). Gene composition differs between the sets: 27% of benign-like variants are in gain-of-function genes, where the LOH line cannot be present by design, against 10% of pathogenic missense variants. The frequency line is partly circular: 26% of pathogenic missense variants are absent from gnomAD against 13% of benign-like variants, and rarity already enters the classification. Within genes, the likelihood ratio between missense variants is 1.7 (0.9 to 2.9) in loss-of-function genes alone and 1.6 (0.8 to 2.9) against ClinVar two-star benign missense variants. For LOH alone, the crude likelihood ratio has a 95% confidence interval of 2.1 to 2.8.

*Out-of-time check.* Without adjustment, two or more lines give a likelihood ratio of 2.9 (1.9 to 4.5) for later-pathogenic against later-benign variants, and 1.0 (0.3 to 3.4) among missense variants (Figure S9B). Tumors with a later-pathogenic variant have LOH in 43 cases against 29.4 expected, and tumors with a later-benign variant in 368 against 348.8.

For rare missense variants in a single carrier the ratios are 1.5 (7 against 4.8) and 1.0 (18 against 17.5). The score predicts the later label when only loss-of-function status is adjusted for (odds ratio 1.8 per line; 1.2 to 2.8) but not within genes ($p = 0.10$ over 18 informative genes; missense alone, odds ratio 1.20, $p = 0.68$).

*Functional check.* Among 520 variants matched to MaveDB in nine genes, the number of evidence lines has an effect of +0.07 SD per line on functional damage for missense variants (Figures S9C–D; Table S8F). Across all nine genes, no single line survives Bonferroni correction over four tests. The frequency line has +0.73 SD ($p = 0.017$; adjusted $p = 0.069$) and reaches adjusted $p = 0.029$ only without the *TP53* assay, which was itself calibrated on ClinVar. The LOH line has +0.13 SD ($p = 0.24$; adjusted $p = 0.97$; +0.30 SD across 509 single-nucleotide variants before truncating variants are separated). The result is the same for 807 missense variants in 15 genes of the larger MaveDB set ($p = 0.61$; Table S8K). Of the VUS with carriers, 23 have three or more lines (Table S8G).

*Point scheme.* For missense variants alone, the likelihood ratios of the two 2-point criteria are 14.5 for core HR and 7.00 for MMR (Table S8I). The negative point for a core HR tumor with neither LOH nor an HR-deficiency phenotype is supported by the calibration for missense variants (likelihood ratio 0.37 for a tumor that does not show LOH together with the HR signature) but not for all variants (0.72); the scheme applies it to both. Promoter methylation of the same gene is a gate and not negative evidence. Taken alone its likelihood ratio cannot be told from 1 (methylated in 1 of 77 tumors with a P/LP variant and 11 of 498 with a benign-like variant), so it subtracts nothing; but a methylated tumor shows LOH and the pathway phenotype whatever the germline variant, so these points are not credited to the variant. The gate replaced a penalty of one point during revision of the manuscript, after the benchmarks had been seen; the change and its small effect on the benchmarks are recorded in analysis/REVIEW.md. Within genes, two or more points give a likelihood ratio of 4.42 (3.27 to 5.96) for all P/LP variants of loss-of-function genes against benign-like variants, and 13.08 for all variants with a MaveDB class; for missense variants classified after 2018 the area under the curve is 0.71 (Figure 9B; Table S8J).

*Atlas.* Among panel genes, 95.7% of gene-cancer pairs have background LOH below 60%. The lookup table for panel genes has 17,496 rows, including strata of whole-genome doubling (Data S3).

### Note S8. Excluded cases, departures from the analysis plan, and code review

*The nine excluded cases.* In the header and sample barcodes of the released VCF, nine cases (three BRCA, two GBM, two LUSC, one LGG, and one STAD) carry a primary solid tumor barcode (sample type 01, all 01A), whereas all other cases carry normal sample types. The 2018 published variant table (PCA_pathVar_integrated_filtered_adjusted.tsv) uses type 10 or 11 normal aliquots in all 1,393 rows, including the two of these nine cases that appear in it. Together with the timestamps in the VCF header, this indicates that the nine 01A aliquots entered during the packaging of the release file after correction of tumor-normal swaps in January 2018 (tn_swap.TCGAbarcode.vcf.gz), after the main analyses of the 2018 study. We compared genotypes, read depths, and heterozygous allele fractions in the VCF with MC3 somatic calls, SNP6 and ABSOLUTE copy-number profiles, and PanCanAtlas sample-quality annotations. Five of the nine entries are tumor exomes: four match the MC3 tumor barcode and show somatic variants with tumor-only read support (among them *PIK3CA* p.E545K and calls in *MLH1*, *PTEN*, *RB1*, and *TP53*), allelic imbalance of chromosome arms, and a high-level *EGFR* amplification, and one matches the 2018 tumor read counts and LOH of 16q. The other four have diploid allele fractions that fit an unresolved tumor-normal swap or a sample mix-up: three are flagged in PanCanAtlas quality annotations for suspected swap or contamination, and one has diploid B-allele frequencies in the exome and no MC3 calls although the SNP6 profile of its tumor is aneuploid at high purity. None of these four carries a P/LP variant in a panel gene. Because five are tumors and four have uncertain provenance, all nine were removed.

*Departures from the analysis plan.*

- **Dominant gene set.** The first pass treated a gene as dominant if it was listed in 2018 or in any newer list and gave priority to the 2018 inheritance label. This admitted recessive genes (such as *FANCM* and *COL7A1*), carrier alleles of recessive disorders that are not cancers (*MPL* and *TSHR*), and loss-of-function alleles in gain-of-function genes. Inspection of the gene-level output showed the problem. The rule-based dominant set and the mechanism filter removed 32 genes and added 2.
- **Statistical models.** The within-TCGA test is a stratified exact test instead of Firth regression, because cancer type and sequencing center are nearly collinear, and pairs are tested from two carriers instead of three. Survival models are stratified by cancer type and adjusted for age and sex, because tumor stage is missing for many cancer types. The exome-wide scan was narrowed to loss-of-function-intolerant genes, stratified by preparation of the normal DNA after removal of outlier samples, and calibrated by permutation, after an unrestricted scan proved to be dominated by artifacts of sequencing center and whole-genome amplification.
- **Tumor definitions.** The null for second hits is LOH in non-carrier tumors at the same locus (with baselines stratified by whole-genome doubling, types of LOH, and expected rates of LOH or somatic mutation by gene, gene and cancer type, and variant) instead of matched germline variants outside the panel. Expression by variant class keeps percentiles within cancer type for comparison with 2018; analyses by gene, gene and cancer type, and variant add rank normalization, adjustment for copy number and purity, stratification by LOH, and the NMD rules. The four-line score has four lines instead of three, and a planned flag for mosaic or contaminating variants was replaced by the comparison of strict and 2018 read criteria.
- **Added analyses.** The likelihood ratios matched on consequence, for single carriers, and stratified by background rate, the HRD comparison matched on LOH, the out-of-time and functional checks, and the engine benchmark were added after internal review. The updated missense track, the signature, protein, and structure analyses, the MSK-IMPACT replication, the point scheme, and the atlas were added later still. All of these are exploratory.

*Code review.* Ten rounds of code review found and fixed errors in earlier drafts. They concerned, among others: exclusion of the tumor aliquots among the normals; duplicate rows of the union VCF; expectations per allele and per carrier; second-hit scoring of benign variants; annotation per gene on MANE transcripts; ClinVar low-penetrance modifiers; one tumor sample type per patient; parsing of allele depths from VarScan and multi-allelic records; a heterozygous allele-fraction filter that is monotonic in depth; LOH baselines from true non-carriers; the full pre-specified families for FDR; pooling of multi-allelic sites; stratification and outlier removal in the exome-wide scan; continuous *CHEK2* scores and HC3 standard errors in the functional check; redaction of per-variant tables for privacy; NMD boundaries that account for introns in the 3’ UTR; out-of-fold calibration and point caps for functional assays; symmetric PM2 for singletons; within-gene pooling for the point scheme and for MSK-IMPACT; clustered models for protein structure; rank and permutation tests for the base-excision repair signatures; Firth models adjusted for mutation burden; admixture by gene; and the stratified tests for clonal hematopoiesis. The ninth review, before the first public data release, found that three rules of the sixth review (allele frequency, SpliceAI, and tier) had not reached the candidate table, and the analysis was rerun from that stage. The tenth review read the whole repository and found errors that changed results, among them in the allele counts of the engine benchmark, in the Firth test of the co-occurrence analysis, in the cache of the signature table, and in the FDR family of the gene excess; every analysis was rerun. Every review is recorded in analysis/REVIEW.md.
